# Fragmentomics of plasma microbial cell-free DNA supports pathogen detection during antibiotic therapy and postoperative monitoring in infective endocarditis

**DOI:** 10.64898/2026.12.17.26370733

**Authors:** Sebastian Freiburger, Nicole Enslinger, Sara Madzgalla, Riccardo Spott, Merlin Krause, Zohra Freitag, Stefan Glöckner, Oliwia Makarewicz, Stefan Hagel, Bettina Löffler, Torsten Doenst, Mathias W. Pletz, Christian Brandt, Micha Banz, and the IKARUS Study Group

## Abstract

Infective endocarditis is a life-threatening infection frequently requiring surgical intervention. Accurate pathogen identification and effective source control are essential for clinical management. However, antibiotic pretreatment substantially reduces the diagnostic yield of conventional cultures, while postoperative inflammatory responses complicate the assessment of surgical source control. Here, we extended our previously published open-source workflow for nanopore-based sequencing of plasma microbial cell-free DNA (mcfDNA) by integrating taxonomic read assignment with fragmentomic analysis to improve discrimination between pathogen-derived and microbial background DNA. In ten patients undergoing valve surgery, plasma sequencing detected the causative pathogen in eight patients, including seven with negative concurrent blood cultures. All eight detections were concordant with microbiological findings from intraoperative specimens. Pathogen-derived mcfDNA was shorter than both host-derived cfDNA and DNA of the skin commensal *Cutibacterium acnes*. Terminal CC motifs were enriched in pathogen- and host-derived cfDNA but not in *C. acnes* DNA. Within four to five days after surgery, pathogen-derived mcfDNA became undetectable in six of seven patients with available follow-up samples. Persistent detection in the remaining patient was associated with an additional extracardiac infectious focus. These findings highlight the potential of fragmentomics-enhanced plasma mcfDNA sequencing for pathogen detection during antibiotic therapy and postoperative infection monitoring. Prospective validation is warranted to establish its utility in assessing surgical source control and guiding individualised antibiotic treatment duration.

## Introduction

The diagnosis of infective endocarditis relies on a combination of microbiological, imaging and clinical findings [1]. Treatment requires prolonged antimicrobial therapy tailored to the causative pathogen and its antimicrobial susceptibility [2]. Surgical intervention is indicated in patients with heart failure, uncontrolled infection or a high risk of embolism. In the European EURO-ENDO registry of 3,116 patients, surgery was indicated in approximately 70%, and failure to perform surgery despite an indication was independently associated with in-hospital mortality [3]. Furthermore, a randomised trial demonstrated that early surgery substantially reduced the combined risk of in-hospital death or embolism in patients with left-sided endocarditis and large vegetations [4].

Reliable pathogen identification remains a major diagnostic challenge. Blood cultures remain negative in up to 35% of patients with infective endocarditis, predominantly due to antibiotic pretreatment [5, 6]. Although microbiological analysis of excised valve tissue provides an additional opportunity for pathogen identification, the diagnostic yield of valve cultures also declines substantially during antibiotic therapy [7, 8]. In contrast, broad-range 16S rRNA gene PCR and subsequent amplicon sequencing enable culture-independent pathogen identification, irrespective of bacterial viability [7, 9, 10]. In one surgical cohort, valve cultures were consistently negative after at least two weeks of antibiotic therapy, whereas 16S rRNA gene PCR remained positive in 18 of 34 patients [8]. However, valve tissue becomes available only during surgery, limiting its utility in guiding preoperative antimicrobial therapy.

Metagenomic next-generation sequencing (mNGS) of plasma microbial cell-free DNA (mcfDNA), hereafter referred to as plasma sequencing, offers a non-invasive, culture-independent approach to pathogen identification, even during ongoing antibiotic therapy [11, 12]. In patients with definite infective endocarditis, plasma sequencing demonstrated sensitivity comparable to that of blood cultures (87%), with pathogen-derived mcfDNA remaining detectable for considerably longer during antibiotic treatment [12]. In a retrospective cohort of 66 patients with infective endocarditis, plasma sequencing identified pathogens in 60.6% of patients, compared with 39.4% using conventional diagnostics [13]. Although the 2023 European Society of Cardiology guidelines recognise the potential of plasma sequencing for rapid pathogen identification [2], positive blood-based mNGS results remain a minor diagnostic criterion for most organisms under the 2023 Duke-ISCVID criteria [1].

A major limitation of plasma sequencing is the discrimination of pathogen-derived mcfDNA from microbial background DNA. In 81 adults with suspected sepsis, plasma mNGS reached a sensitivity of 96.8% but a specificity of only 44.4% [14], while a meta-analysis of 27 studies across specimen types found agreement with conventional tests in 84% of their positive but only 55% of their negative results [15]. Part of this discrepancy may reflect transient bacteraemia, which occurs in everyday life [16, 17] and escapes the reference standard, so that a true detection is counted as false positive. Microbial background DNA may originate from laboratory reagents and processing [18–20], endogenous commensals [11, 21] or contamination during venepuncture [22, 23]. Consequently, read abundance alone may be insufficient to establish the clinical relevance of microbial DNA detection. In patients without infective endocarditis, a commercial plasma sequencing assay reported clinically insignificant microbial detections in 28.6% of cases [13].

Beyond taxonomic assignment and read abundance, fragmentomic characteristics may provide complementary information on the origin and processing of microbial DNA. Fragment-end motifs have been shown to improve discrimination between pathogen-derived DNA and microbial background DNA [18, 19], while shorter bacterial cell-free DNA (cfDNA) fragments have been reported in patients with suspected bloodstream infections [24]. Nanopore sequencing additionally enables direct characterisation of bacterial DNA methylation without requiring amplification of native DNA molecules [25]. Integrating these molecular characteristics may improve the interpretation of plasma sequencing results, particularly in samples with low pathogen-associated read counts.

Beyond pathogen identification, a further clinical challenge is assessing surgical source control. Conventional inflammatory markers, including C-reactive protein and white blood cell counts, have limited discriminatory value in the immediate postoperative period [26]. Current guidelines determine antibiotic treatment duration from the initiation of effective therapy or the first negative blood culture, with a new full course recommended only if valve cultures are positive [2]. However, the diagnostic yield of valve cultures is substantially reduced following antibiotic pretreatment [8]. Longitudinal monitoring of pathogen-derived mcfDNA may provide complementary information on infection dynamics. A previous study demonstrated a decline in pathogen-derived mcfDNA following surgical intervention [12]. Similarly, in two patients from our earlier cohort, pathogen-derived mcfDNA remained detectable for up to 16 days and became undetectable only after surgical removal of the infectious focus [27].

Building on our previously published open-source workflow for hypothesis-free nanopore-based plasma sequencing [27], we integrated taxonomic read assignment with fragmentomic and DNA methylation analyses. In this exploratory study, we investigated plasma samples obtained before and after valve surgery from ten patients with infective endocarditis. We aimed to assess (i) pathogen detection during antibiotic therapy in comparison with conventional blood cultures and microbiological findings from intraoperative specimens, (ii) the potential of fragmentomic characteristics to differentiate pathogen-derived mcfDNA from microbial background DNA, and (iii) postoperative mcfDNA dynamics as a potential indicator of surgical source control.

## Results

### Performance of the bioinformatic workflow and read assignment

A total of 247,930,885 sequencing reads were obtained from 61 patient-derived library datasets and ten water-control datasets. Across the 55 patient-derived blood collection tubes, the median number of host-derived reads was 2,689,578 (range: 155,237–17,522,164; Table S2).

Initial alignment to the human reference genome GRCh38 identified 206,905,175 reads with a primary alignment at a mapping quality (MAPQ) ≥20. Of the remaining 41,025,710 reads, 26,147,186 (63.7%) were subsequently aligned to the complete human reference genome T2T-CHM13v2.0, demonstrating the contribution of the second human reference genome to host DNA identification. Overall, competitive genome alignment yielded 34,051 reads with a primary alignment to non-human reference genomes (Table 1).

**Table 1.** Quantitative overview of bioinformatic read processing and taxonomic assignment.

| **Bioinformatic processing step** | **Number of reads** |
|---|---|
| **Initial sequencing data** |  |
| Total reads from patient-derived libraries and water controls | 247,930,885 |
| **Initial alignment to GRCh38** |  |
| Reads aligned to GRCh38 with MAPQ ≥20 | 206,905,175 |
| Reads without GRCh38 alignment at MAPQ ≥20 | 41,025,710 |
| **Competitive alignment of reads without GRCh38 alignment at MAPQ ≥20** |  |
| Reads aligned to T2T-CHM13v2.0 | 26,147,186 |
| Reads with primary alignment to non-human genomes | 30,232 |
| Reads without alignment to the reference genome collection | 14,848,292 |
| **Competitive alignment of reads initially aligned to GRCh38 with MAPQ ≥20** |  |
| Reads aligned to T2T-CHM13v2.0 | 206,809,554 |
| Reads with primary alignment to non-human genomes | 3,819 |
| Reads without alignment to the reference genome collection | 91,802 |
| **Microbial read assignment and filtering** |  |
| Total reads with primary alignment to non-human genomes | 34,051 |
| Reads meeting the extended assignment criteria before artefact filtering | 11,948 |
| Reads excluded due to recurrent alignment artefacts | 8,474 |
| Total retained microbial reads | 3,474 |
| Retained microbial reads in patient-derived libraries | 3,459 |
| Retained microbial reads in water controls | 15 |
| Retained microbial reads initially aligned to GRCh38 with MAPQ ≥20 | 76 |
| **Pathogen-associated reads** |  |
| Total pathogen-associated reads | 2,923 |
| Pathogen-associated reads meeting the initial assignment criteria | 2,585 |
| Additional pathogen-associated reads retained using the extended criteria | 338 |
| Pathogen-associated reads initially aligned to GRCh38 with MAPQ ≥20 | 42 |
| **Patient-level pathogen detection** |  |
| Patients with pathogen detection using the initial criteria | 7/10 |
| Patients with pathogen detection using the extended criteria | 8/10 |

***MAPQ,*** *mapping quality. Quantitative read counts refer to 61 patient-derived sequencing library datasets and ten water-control datasets. Competitive genome alignment was performed against a reference collection of 1,182 genomes, including the complete human reference genome T2T-CHM13v2.0.*

Application of the extended read assignment criteria retained 11,948 reads, of which 3,474 remained after exclusion of recurrent alignment artefacts. These comprised 3,459 reads from patient-derived libraries and 15 reads from water controls. None of the excluded genomic regions contained pathogen-associated reads. Among the retained microbial reads, 76 had initially aligned to GRCh38 with MAPQ ≥20, including 42 pathogen-associated reads from three patients (patients 1, 8 and 10). In 73 of these 76 reads, another segment of the read aligned to the human genome.

Comparison of alignment-based read assignment with Kraken2 classification revealed discrepancies in taxonomic classification. For example, of 543 reads classified as *Staphylococcus aureus* by Kraken2 in patient-derived libraries, 538 aligned to the human reference genome T2T-CHM13v2.0, three did not align to any genome in the reference collection, and two exhibited primary alignments to bacterial genomes, including one to the *S. aureus* reference genome. These findings illustrate the importance of competitive alignment against human and microbial reference genomes for minimising potentially erroneous microbial read assignments.

Overall, 2,923 pathogen-associated reads were identified in eight of the ten patients, accounting for 84.5% of the retained microbial reads in patient-derived libraries. Of these, 2,585 reads fulfilled the initial read assignment criteria established using independent patient cohorts. Application of the extended criteria resulted in the retention of an additional 338 pathogen-associated reads and increased pathogen detection from seven to eight patients. In patient 6, all four pathogen-associated reads were detected exclusively using the extended criteria. Detailed organism-specific read counts, including those obtained using the initial criteria and corresponding water-control results, are provided in Table S3.

### Clinical and microbiological characteristics of the study cohort

Ten male patients with a median age of 65 years (range: 58–76 years) who underwent valve surgery for infective endocarditis between July and November 2026 were included in the analysis (Table 2). Plasma samples from 28 blood draws, comprising ten preoperative and 18 postoperative sampling time points, were analysed, yielding 55 blood collection tubes for mcfDNA sequencing.

**Table 2.**
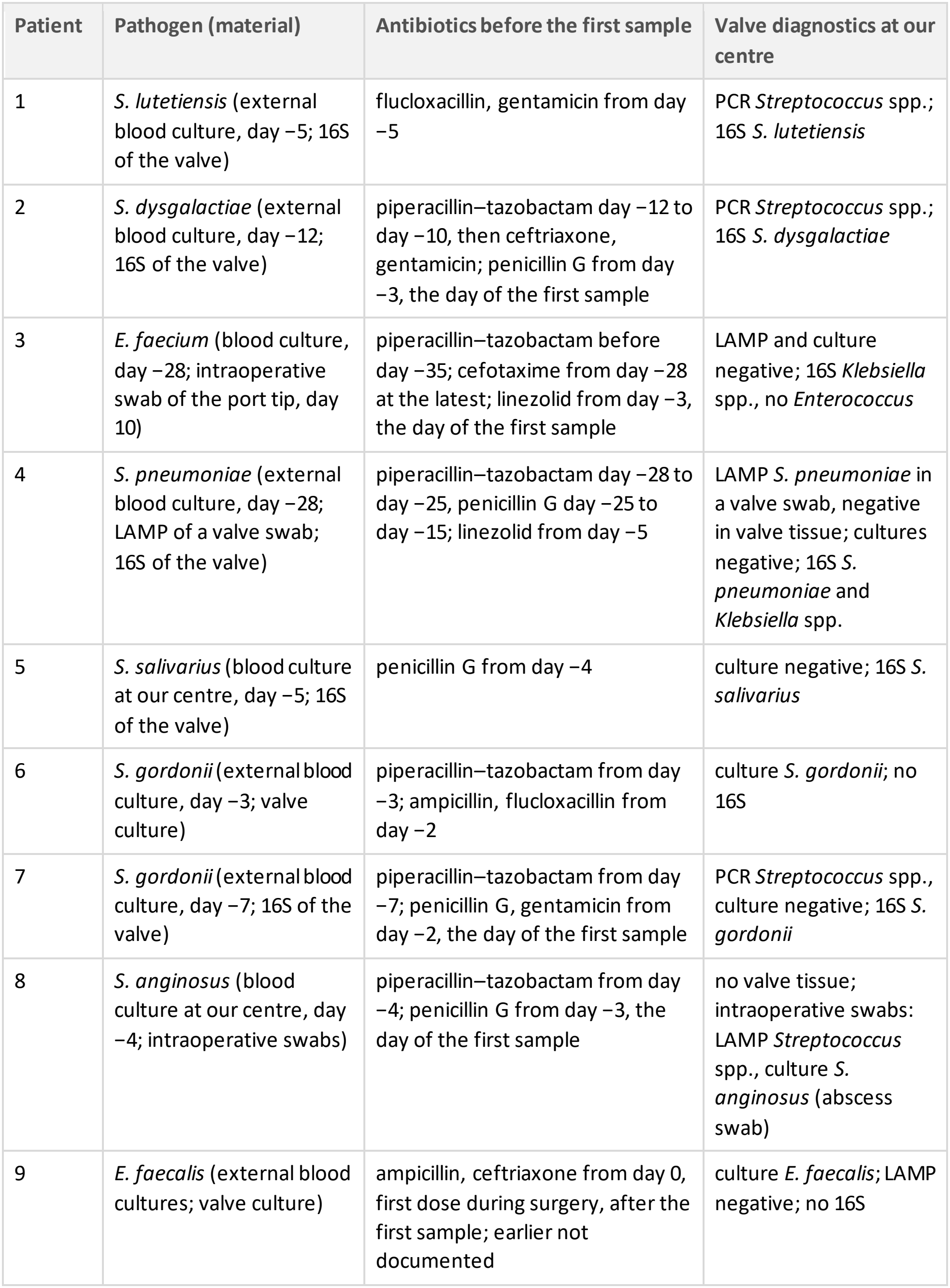
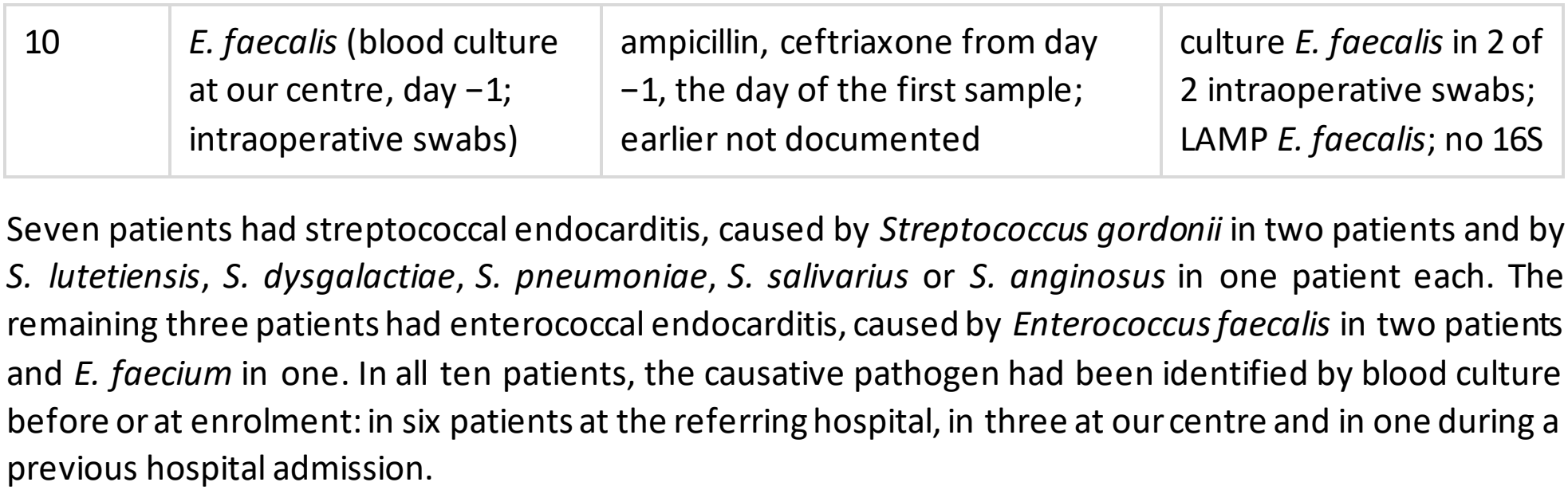
Causative pathogens, antibiotic therapy and microbiological findings from valve surgery in the ten patients. All sampling and treatment dates are expressed relative to valve surgery (day 0). 16S, 16S rRNA gene sequencing of excised valve tissue; LAMP, loop-mediated isothermal amplification. *Klebsiella* spp. were also detected in three of five non-infected control valves and at lower read counts in valve tissue from three additional patients (Table S5). The origin of these sequences remains unclear.

One patient (patient 9) was sampled before the first documented administration of antibiotics. Although blood cultures obtained at the referring hospital were positive for *E. faecalis*, those obtained at our centre were negative. Prior antibiotic treatment at the referring hospital was considered likely but was not documented. In the remaining patients, the documented duration of antibiotic therapy at the time of initial sampling ranged from one day (patient 10) to more than four weeks (patient 3).

Preoperative plasma mcfDNA sequencing detected the causative pathogen in eight of ten patients, including seven with simultaneously obtained negative blood cultures (patients 1, 2, 4, 6, 7, 8 and 9; Figure 1, Table 3). In patient 7, who had prosthetic valve endocarditis caused by *S. gordonii*, plasma sequencing yielded nine pathogen-associated reads despite negative blood cultures after six days of antibiotic therapy. In patient 4, *S. pneumoniae* had been isolated from blood cultures at the referring hospital 24 days before initial plasma sampling. Although all six concurrently collected blood culture bottles were negative, plasma sequencing yielded two pathogen-associated reads before surgery and two after surgery, all of which mapped to the *S. pneumoniae* genome. Similarly, in patient 9, plasma sequencing yielded 74 reads assigned to *E. faecalis* on the day of surgery, despite a negative concurrent blood culture; the pathogen had previously been isolated at the referring hospital. In four patients, preoperative pathogen detection was based on fewer than ten reads (patients 2, 4, 6 and 7). The highest number of pathogen-associated reads (2,261 reads assigned to *E. faecalis*) was observed in patient 10, whose concurrent blood culture was also positive.

**Figure 1.**
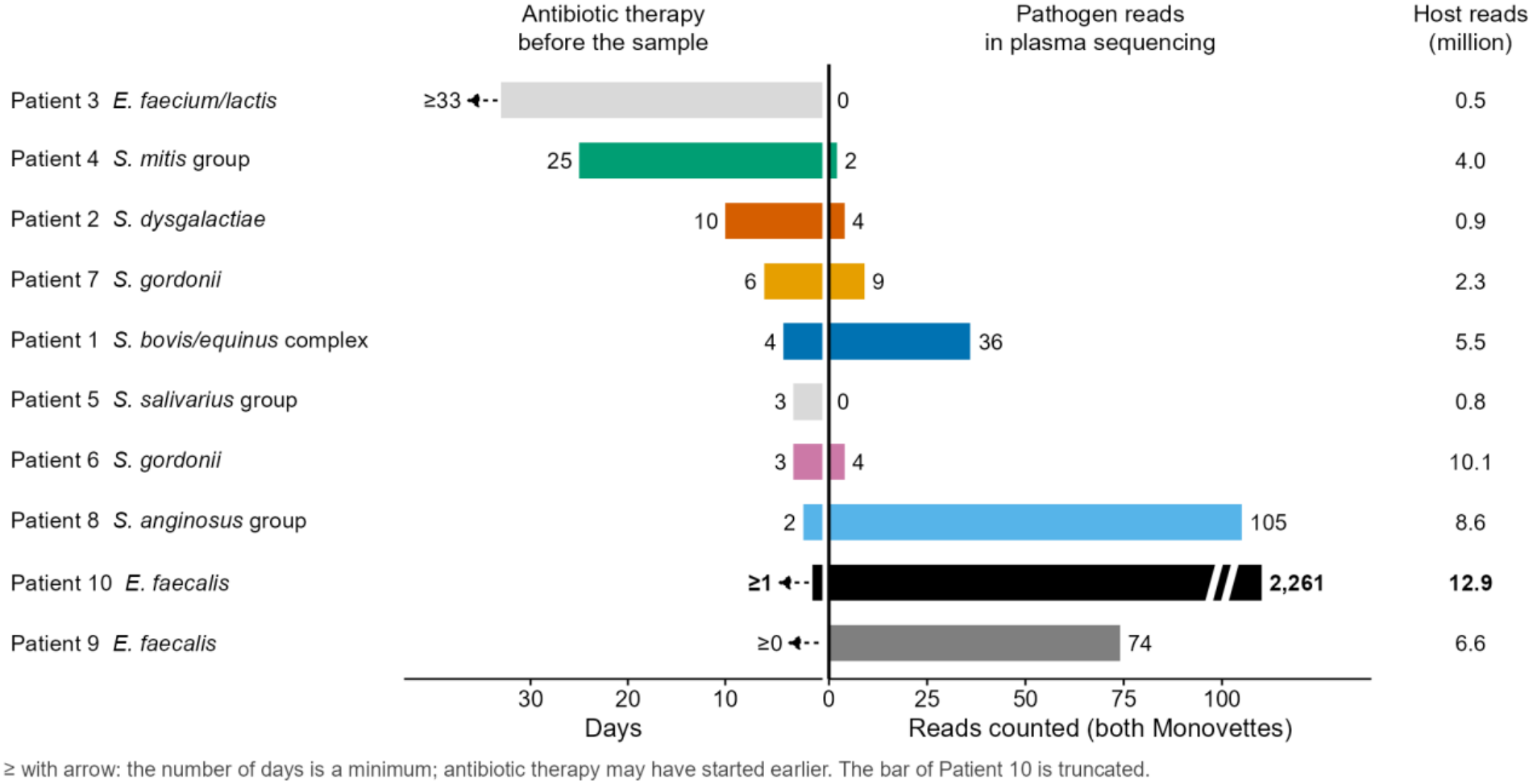
Duration of antibiotic therapy, pathogen-associated read counts and sequencing depth before valve surgery. For each of the ten patients, the bars indicate the duration of antibiotic therapy at the time of preoperative sampling (left) and the total number of pathogen-associated reads obtained from both blood collection tubes (right). Each calendar day from the first antibiotic dose up to and including the day of sampling was counted as a full day of therapy. The right-hand column indicates sequencing depth, expressed as the number of host-derived reads in millions. Patients are ordered according to the duration of antibiotic therapy. The ≥ symbol and arrows indicate the minimum documented treatment duration, as antibiotic therapy may have been initiated earlier. The bar representing pathogen-associated read counts for patient 10 is truncated.

**Table 3.** Pathogen-associated read counts in plasma and concurrent blood culture results. Read counts are combined for both blood collection tubes, with individual counts in parentheses. Sampling times are relative to valve surgery (day 0). Blood cultures were obtained concurrently with preoperative plasma samples at our centre.

| **Patient** | **Preoperative sample, days before surgery** | **Blood culture, same draw** | **Pathogen reads before surgery** | **First postoperative sample** | **Second postoperative sample** |
|---|---|---|---|---|---|
| 1 | 2 | negative | 36 (16; 20) | day 2: 0 | day 4: 0 |
| 2 | 3 | negative | 4 (2; 2) | day 2: 2 (2; 0) | not drawn (transferred) |
| 3 | 3 | negative | 0 | day 2: 0 | day 4: not sequenced |
| 4 | 4 | negative (6 of 6 bottles) | 2 (0; 2) | day 2: 2 (1; 1) | day 4: 0 |
| 5 | 2 | negative | 0 (one tube) | day 2: 0 | day 4: 0 |
| 6 | 1 | negative | 4 (1; 3) | day 2: 0 | day 4: 0 |
| 7 | 2 | negative | 9 (4; 5) | day 2: 1 (0; 1) | day 5: 0 |
| 8 | 3 | negative | 105 (60; 45) | day 3: 0 | day 5: 0 |
| 9 | day of surgery | negative | 74 (38; 36) | day 2: 1 (0; 1) | day 4: 0 |
| 10 | 1 | *E. faecalis* (at least 1 of 4 bottles) | 2,261 (1,097; 1,164) | day 2: 158 (63; 95) | day 5: 264 (110; 154) |

In all eight patients with detectable pathogen-derived mcfDNA, microbiological analysis of excised valve tissue or other intraoperative specimens yielded results concordant with plasma sequencing. 16S rRNA gene sequencing was performed on excised valves from six of the ten patients (patients 1, 2, 3, 4, 5 and 7) and five non-infected control valves (Table S5). In all four patients with detectable pathogen-derived mcfDNA for whom valve sequencing was available, the results were concordant (patients 1, 2, 4 and 7). In patients 1, 2 and 7, valve PCR identified streptococci only at the genus level, whereas 16S rRNA gene sequencing identified the corresponding species previously isolated from blood cultures at the referring hospitals (*S. lutetiensis*, *S. dysgalactiae* and *S. gordonii*, respectively). In patient 4, 16S rRNA gene sequencing identified *S. pneumoniae* alongside *Klebsiella pneumoniae*, *K. quasipneumoniae* and *K. variicola*. The same *Klebsiella* species were also detected in three of the five non-infected control valves. Lower numbers of *Klebsiella*-associated reads were detected in valve specimens from three additional patients (21, 53 and 1,526 reads in patients 1, 2 and 7, respectively; Table S5). In the remaining four patients with detectable pathogen-derived mcfDNA, the corresponding pathogens were isolated by culture from valve tissue, an abscess or intraoperative swabs (patients 6, 8, 9 and 10). For three pathogens, the bioinformatic workflow assigned reads at the species-group level: the *S. bovis/equinus* complex for *S. lutetiensis*, the *S. mitis* group for *S. pneumoniae* and the *S. anginosus* group for *S. anginosus* (patients 1, 4 and 8, respectively).

In two patients, preoperative plasma sequencing did not detect the previously identified pathogen (patients 3 and 5). Valve cultures were negative in both patients. In patient 3, *E. faecium* had been isolated from a blood culture during a previous hospital admission for prosthetic valve endocarditis. At the time of initial plasma sampling, the patient had received antibiotic therapy for more than four weeks. 16S rRNA gene sequencing of the excised valve also failed to detect enterococcal DNA but identified the three *Klebsiella* species detected in non-infected control valves. In patient 5, *S. salivarius* had been isolated from a blood culture obtained before the initiation of antibiotic therapy. After three days of treatment, the concurrent blood culture was negative, whereas subsequent 16S rRNA gene sequencing of the excised valve identified *S. salivarius*. Limited sequencing depth may have contributed to the absence of pathogen-associated reads in both patients. Of all preoperative samples, theirs yielded the lowest numbers of host-derived reads (0.5 and 0.8 million, respectively), compared with a median of 4.8 million across all ten patients (Figure 1). Furthermore, only one blood collection tube was available for sequencing in patient 5.

### Discrimination of pathogen-derived DNA from microbial background DNA

In addition to the causative pathogen, plasma samples contained varying numbers of reads assigned to other microbial species (Table S3). In four of the eight patients with detectable pathogen-derived mcfDNA, the pathogen was the most abundant organism across all samples (patients 1, 2, 8 and 10). In patient 7, the number of reads assigned to *E. faecium/lactis* equalled that of the pathogen, with all *E. faecium/lactis* reads detected on postoperative day 5. In the remaining three patients, reads assigned to other organisms, predominantly *Cutibacterium acnes* and the *Acinetobacter baumannii* complex, exceeded those assigned to the pathogen (patients 4, 6 and 9). Thus, relative read abundance alone was insufficient to reliably discriminate the causative pathogen from microbial background DNA in these patients. Additional molecular characteristics were therefore investigated.

Pathogen-associated reads were distributed across the respective reference genomes rather than clustered within specific genomic regions, irrespective of the total number of pathogen-associated reads per patient (ranging from 4 to 2,683). Although this distribution argues against erroneous read assignment, it does not distinguish pathogen-derived DNA from commensal-derived DNA, as reads assigned to *C. acnes* exhibited a similar genomic distribution. Analysis of water controls and samples from healthy individuals provided additional evidence. The pathogens identified in two patients were not detected in any of the 20 water-control datasets or 18 healthy-control samples (patients 1 and 8). The pathogens identified in the remaining six patients, or closely related species assigned to the same species group, were detected in no more than one water control and three healthy-control samples (patients 2, 4, 6, 7, 9 and 10). In patient 4, reference genome alignment enabled further taxonomic differentiation within the *S. mitis* group: all four pathogen-associated reads mapped to the *S. pneumoniae* genome, whereas reads assigned to the *S. mitis* group in healthy-control samples mapped to *S. mitis* and *S. oralis*. In contrast, the *A. baumannii* complex, which exceeded the pathogen in read abundance in some samples, was detected in three of the 18 healthy-control samples and four of the ten patients, consistent with the presence of microbial background DNA.

DNA methylation analysis comprised 2,585 pathogen-associated reads from seven patients, with individual read counts ranging from 3 to 2,406. No reads from patient 6 were eligible for methylation analysis, as they had been assigned exclusively under the extended read assignment criteria. Distinct methylation motifs were identified in *E. faecalis* reads from patient 10, who had the highest number of analysable pathogen-associated reads (n = 2,406). Specifically, 5-methylcytosine (5mC) was detected at the second nucleotide of the GCWGC (W = A or T) motif in 267 of 458 motif sites, and N6-methyladenine (6mA) was detected at 181 of 228 CCAGT motif sites. The former is consistent with the GCWGC methylation motif previously described in *E. faecalis* strain OG1RF [28].

Neither modification was detected at the corresponding motif sites in *C. acnes* reads obtained from the same samples (0 of 51 and 0 of 12 sites, respectively). Similarly, neither modification was detected in the 67 *E. faecalis* reads from patient 9 (0 of 15 and 0 of 3 sites, respectively), consistent with potential strain-level differences. The distinct methylation profiles and the use of separate flow cells argue against cross-contamination between these two patients. In the remaining patients, for whom 73 or fewer pathogen-associated reads were available for methylation analysis, no distinct methylation motifs were identified.

### Fragmentomic signatures of pathogen-derived mcfDNA

Fragment length and fragment-end motifs were investigated using all 2,923 pathogen-associated reads obtained from the eight patients with detectable pathogen-derived mcfDNA. The median fragment length of pathogen-derived DNA was 122 bp, compared with 163 bp for host-derived cfDNA across all ten patients (Figure 2B). In seven of the eight patients, median pathogen fragment lengths ranged from 95 to 135 bp (Figure 2A). In the remaining patient (patient 6), the four pathogen-associated reads ranged from 162 to 479 bp, three of which originated from a blood collection tube with a comparatively high median host cfDNA fragment length of 211 bp. Short pathogen-derived DNA fragments were also observed in patients with as few as four or six pathogen-associated reads (patients 4 and 2, respectively).

**Figure 2.**
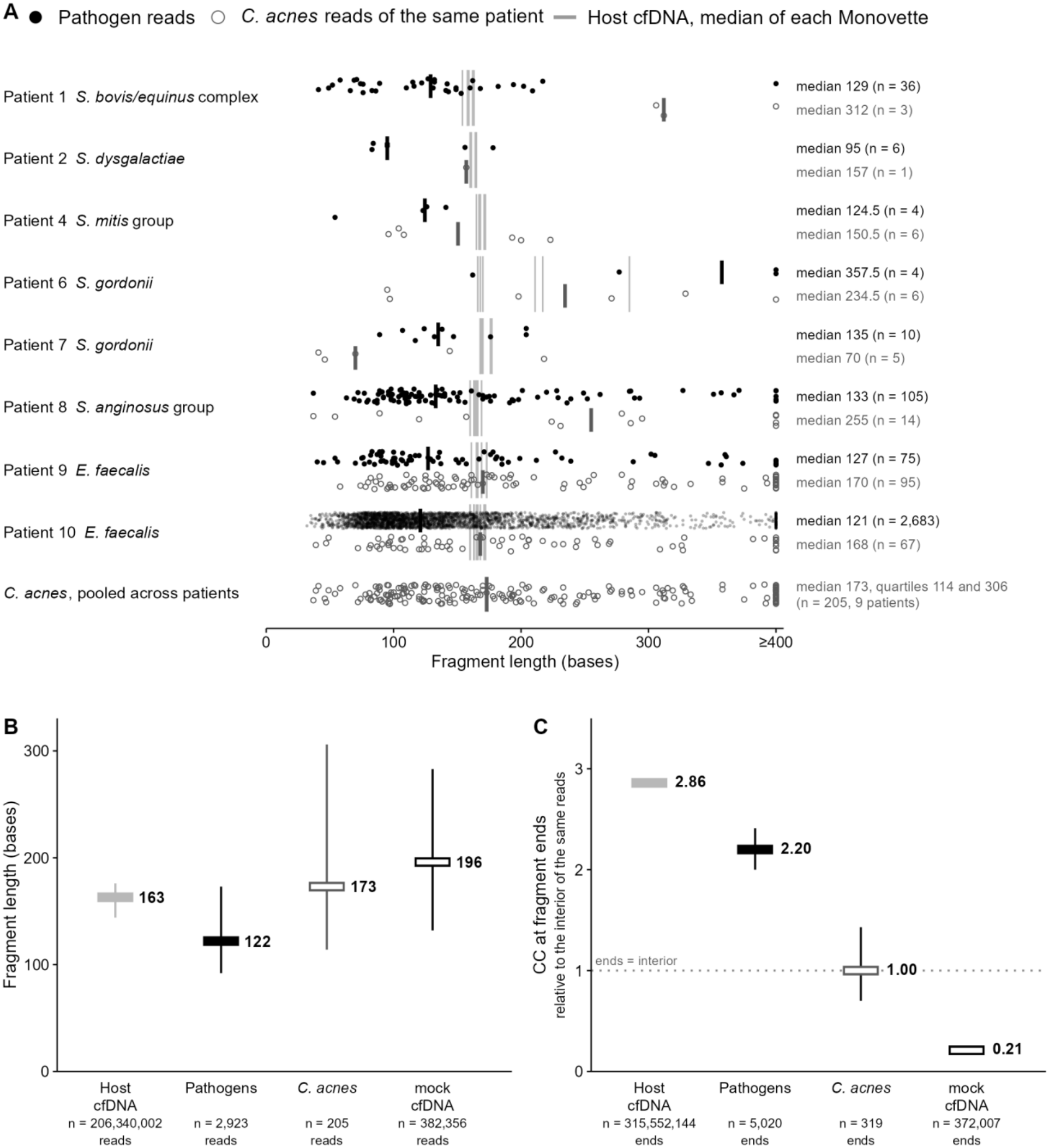
Fragment length distributions and fragment-end motifs of pathogen-derived, skin commensal-derived, host-derived and in vitro-fragmented DNA. (A) Fragment lengths of individual pathogen-associated (black) and *C. acnes* reads (open grey symbols), pooled across sampling time points for each patient. Vertical marks indicate medians, and thin grey lines indicate median host cfDNA fragment lengths in individual blood collection tubes. The bottom row shows pooled *C. acnes* reads from all nine patients with detectable *C. acnes* DNA. Reads exceeding 400 bp are displayed at the right margin. (B) Pooled fragment length distributions of host-derived cfDNA, pathogen-derived mcfDNA, *C. acnes* DNA and mock cfDNA (enzymatically fragmented genomic DNA of *Geobacillus stearothermophilus* from separate sequencing runs). Bars and vertical lines indicate medians and interquartile ranges, respectively. (C) CC motif enrichment at fragment ends relative to internal CC frequencies for the same four groups. Bars indicate enrichment ratios with 95% confidence intervals. The dotted line indicates no enrichment (ratio = 1). In (A) and (B), n denotes the number of reads; in (C), the number of analysed fragment ends.

DNA fragments assigned to the skin commensal *C. acnes*, a potential source of contamination during blood collection, were generally longer, with a median fragment length of 173 bp across 205 reads obtained from nine patients (Figure 2B). This difference was also observed at the individual patient level. In the two patients with the highest numbers of *C. acnes* reads (patients 9 and 10), median fragment lengths were 170 and 168 bp for *C. acnes*, compared with 127 and 121 bp for *E. faecalis*, respectively. In the preoperative samples of these patients, the majority of *C. acnes* reads originated from only one of the two blood collection tubes (80 versus 3 and 60 versus 3 reads, respectively), consistent with contamination during blood collection. In patient 7, however, the five *C. acnes* reads exhibited a shorter median fragment length than the pathogen-associated reads (70 versus 135 bp). Overall, pathogen-derived DNA fragments were shorter than host-derived cfDNA and pooled *C. acnes* fragments in seven of the eight patients. A quantitative summary of fragment lengths and fragment-end motif characteristics across all four cfDNA groups is provided in Table S6.

To characterise DNA fragmentation patterns, the frequency of the CC dinucleotide motif at fragment ends was compared with its frequency within the interior of the corresponding reads, thereby accounting for organism-specific nucleotide composition. In host-derived cfDNA, CC motifs occurred at 14.4% of fragment ends compared with 5.0% of internal positions, corresponding to an enrichment ratio of 2.86. A similar enrichment was observed in pathogen-derived DNA. Of the 5,020 analysable pathogen fragment ends, 420 exhibited a terminal CC motif (8.4% versus 3.8% at internal positions; enrichment ratio 2.20, 95% confidence interval [CI] 2.00–2.41; Figure 2C). Terminal CC enrichment was observed in both bacterial genera, with terminal and internal frequencies of 8.3% and 3.8% for *E. faecalis* and 9.1% and 3.6% for streptococci, respectively. In contrast, no enrichment was observed in *C. acnes* DNA (27 of 319 fragment ends; 8.5% versus 8.5% at internal positions; enrichment ratio 1.00, 95% CI 0.70–1.43). In vitro-fragmented mock cfDNA exhibited a median fragment length of 196 bp and a marked depletion of terminal CC motifs relative to internal frequencies (enrichment ratio 0.21; Figure 2B–C, Table S6). Terminal CC frequencies exceeded the corresponding internal frequencies in seven of the eight patients, including three patients with only four to six pathogen-associated reads (patients 2, 4 and 6). In the remaining patient (patient 7), no terminal CC motifs were detected among the 12 analysable pathogen fragment ends. In contrast, terminal CC enrichment in *C. acnes* DNA was observed in only three of nine patients (patients 4, 7 and 8). In the preoperative samples of the two patients with the highest read counts for both organisms (patients 9 and 10), CC enrichment ratios were 2.84 and 2.09 for *E. faecalis* (14 of 129 and 319 of 3,943 fragment ends, respectively), compared with 0.99 and 0.82 for *C. acnes* (12 of 140 and 7 of 103 fragment ends, respectively). Thus, pathogen-derived mcfDNA differed from DNA assigned to the skin commensal *C. acnes* in both fragment length distribution and fragment-end motif composition.

### Postoperative dynamics of pathogen-derived mcfDNA

The relative abundance of pathogen-derived mcfDNA declined rapidly following valve surgery (Figure 3). Within two to three days after surgery, the relative pathogen abundance, expressed as pathogen-associated reads per million host-derived reads, decreased to less than 10% of its preoperative level in six of the eight patients (patients 1, 6, 7, 8, 9 and 10), with no detectable pathogen-associated reads in three of them (patients 1, 6 and 8). In the remaining two patients, with only four and two preoperative pathogen-associated reads, the relative pathogen abundance decreased by approximately 50% (patients 2 and 4). By postoperative day 4 or 5, pathogen-derived mcfDNA was undetectable in six of the seven patients with available follow-up samples (patients 1, 4, 6, 7, 8 and 9; Table 3). Persistent pathogen-derived mcfDNA was observed in patient 10, while patient 2 was transferred before the second postoperative sampling.

**Figure 3.**
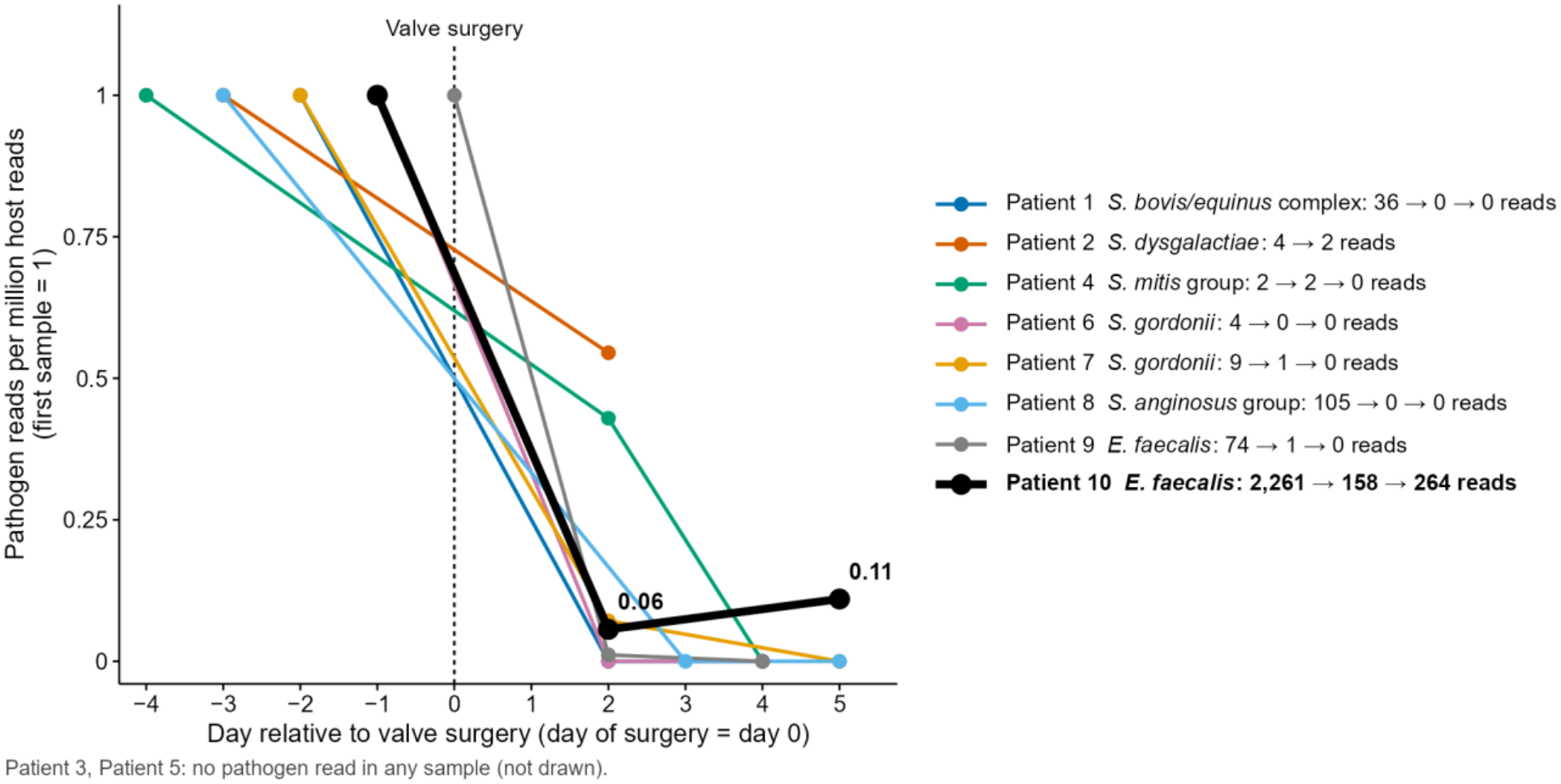
Postoperative dynamics of pathogen-derived mcfDNA. Pathogen-associated reads per million host-derived reads, normalised to the respective preoperative sample (set to 1), in eight patients with detectable pathogen-derived mcfDNA. The dashed line indicates the day of valve surgery (day 0). Colours correspond to Figure 1, and the legend indicates absolute pathogen-associated read counts at each sampling time point. Patient 10, with persistent postoperative pathogen-derived mcfDNA, is highlighted. Patients 3 and 5, without detectable pathogen-associated reads at any time point, are not shown.

Lower sequencing depth did not account for this decline: after surgery, at most one pathogen-associated read per sample was detected in five patients (patients 1, 6, 7, 8 and 9), where 4 to 89 reads would have been expected at an unchanged pathogen-to-host read ratio. Expressed per volume of processed plasma, and thus corrected for the postoperative rise in host cfDNA, the decline was statistically supported in patients 7, 8, 9 and 10.

In contrast to the other patients with a second postoperative sample, pathogen-derived mcfDNA remained detectable throughout postoperative follow-up in patient 10. *E. faecalis* was isolated from both the concurrent preoperative blood culture and two intraoperative swabs of the aortic valve. Plasma sequencing yielded 2,261, 158 and 264 *E. faecalis* reads before surgery and on postoperative days 2 and 5, respectively. The normalised pathogen abundance initially decreased to 6% of its preoperative level but subsequently increased to 11% on day 5 (174.96, 9.87 and 19.25 reads per million host-derived reads, respectively). Persistent detection was supported by sequencing both blood collection tubes on two separate flow cells, with pathogen-associated reads detected in all four datasets at each sampling time point. The pathogen-associated reads exhibited a consistent methylation signature, with 5-methylcytosine detected at 228 of 391, 11 of 25 and 28 of 42 GCWGC motif sites before surgery and on postoperative days 2 and 5, respectively. Subsequent imaging, performed after both postoperative samples had been collected, revealed lumbar spondylodiscitis with involvement of the psoas muscle, indicating an additional extracardiac infectious focus.

## Discussion

In this exploratory cohort of ten patients undergoing valve surgery for infective endocarditis, nanopore-based plasma mcfDNA sequencing detected the causative pathogen in eight patients (95% CI 44–97%), including seven with negative concurrent blood cultures. All eight detections were concordant with microbiological findings from intraoperative specimens. Fragmentomic characteristics provided complementary information for interpreting microbial DNA detection beyond taxonomic assignment and read abundance. Postoperative mcfDNA dynamics further suggested a potential application in infection monitoring.

The comparison with concurrently obtained blood cultures reflects the clinical setting of a tertiary referral centre, where patients are frequently admitted after initiation of antibiotic therapy, substantially limiting the diagnostic yield of conventional blood cultures. Although plasma sequencing detected the causative pathogen in seven patients with negative concurrent blood cultures, all ten patients had microbiologically documented pathogens before or at enrolment. Thus, preoperative plasma sequencing confirmed previously identified pathogens rather than establishing a new microbiological diagnosis. Its potential added diagnostic value is particularly relevant to patients with blood culture-negative infective endocarditis, a population not represented in the present cohort.

A major challenge of plasma mcfDNA sequencing is distinguishing pathogen-derived DNA from microbial background DNA originating from laboratory reagents, contamination during blood collection, endogenous commensals or transient bacteraemia. These limitations contribute to the classification of blood-based metagenomic sequencing results as a minor diagnostic criterion for most organisms under the current Duke-ISCVID criteria [1]. In our cohort, four patients had fewer than ten preoperative pathogen-associated reads, and in three patients, reads assigned to other microorganisms exceeded those assigned to the causative pathogen. These findings highlight the limitations of diagnostic approaches relying exclusively on relative read abundance. Additional information obtained from fragmentomic analysis, including fragment length and fragment-end motifs, supported the differentiation of pathogen-derived mcfDNA from microbial background DNA. The genomic distribution of reads argued against erroneous read assignment, and the low prevalence or absence of corresponding reads in water and healthy-control samples provided complementary evidence.

The limited specificity of metagenomic sequencing remains a major barrier to its broader clinical implementation. In a surgical cohort comprising 314 patients with suspected or confirmed infective endocarditis and 38 surgical controls with non-infectious valve disease, blood-based mNGS demonstrated a sensitivity of 51% and a specificity of 74–84% [29]. Following multidisciplinary clinical adjudication, sensitivity decreased to 38–39%, while specificity increased to 100%, compared with a sensitivity of 42% for conventional blood cultures [29]. Similarly, in the randomised DigiSep trial involving patients with sepsis or septic shock, the addition of plasma sequencing to standard microbiological diagnostics did not improve the primary outcome, although improvements were observed in several secondary endpoints [30]. Both studies highlight the fundamental challenge of distinguishing microbial DNA detection from clinically relevant infection. Integrating fragmentomic characteristics into metagenomic sequencing workflows may provide an additional analytical approach to addressing this limitation.

Fragment length represented one of the most consistent molecular characteristics. In seven of eight patients, pathogen-derived DNA fragments were shorter than host-derived cfDNA and pooled *C. acnes* fragments, consistent with previous observations in patients with suspected bloodstream infections [24]. Furthermore, the enrichment of terminal CC motifs in pathogen-derived mcfDNA is consistent with fragmentation patterns associated with the activity of the host nuclease DNASE1L3 [31] and with previously reported microbial cfDNA end-motif profiles in sepsis [18, 19]. Together, these characteristics may reflect in vivo processing of microbial DNA by host nucleases. Importantly, however, they are indicative of DNA origin and processing rather than microbial pathogenicity per se. DNA derived from commensal microorganisms transiently entering the bloodstream may exhibit similar fragmentomic characteristics [17], whereas microbial DNA introduced during blood collection or laboratory processing may exhibit different fragmentation patterns. Although individual fragmentomic profiles remain difficult to interpret at very low read counts, three of the four patients with low preoperative pathogen-associated read counts exhibited fragment lengths consistent with those observed in patients with substantially higher read counts. Larger cohorts will be required to establish robust reference profiles and determine their diagnostic performance.

Nanopore-based DNA methylation analysis provided complementary molecular information. The distinct methylation profiles observed in *E. faecalis* reads from two patients were consistent with potential strain-level differences and argued against cross-contamination between their samples. However, distinct methylation motifs were identified only in the patient with 2,406 analysable pathogen-associated reads and not in patients with 73 or fewer reads. Reliable methylation profiling may therefore require substantially greater sequencing depth than pathogen detection or longitudinal monitoring, limiting its applicability in samples with low microbial DNA abundance.

Beyond pathogen detection, longitudinal monitoring of pathogen-derived mcfDNA may provide clinically relevant information following surgical intervention. Current guidelines recommend initiating a new full course of antibiotic therapy after valve surgery only when valve cultures are positive [2]. However, the sensitivity of valve cultures is substantially reduced following antibiotic pretreatment [8]. Plasma mcfDNA sequencing provides a complementary, culture-independent approach to monitoring the molecular response to treatment. In six of seven patients, pathogen-derived mcfDNA became undetectable within four to five days after valve surgery, consistent with the postoperative decline previously reported by Eichenberger et al. [12] and in our earlier cohort [27].

Lower sequencing depth did not account for the decline in patients 1, 6, 7, 8 and 9, nor did the postoperative rise in host cfDNA in patients 7, 8, 9 and 10. Nevertheless, as antibiotic therapy continued throughout the observation period, the decline in pathogen-derived mcfDNA cannot be attributed exclusively to surgical intervention. However, previous observations suggest that pathogen-derived mcfDNA may remain detectable for a median of approximately 38 days during antibiotic treatment of infective endocarditis [12]. The comparatively rapid postoperative decline observed in our cohort therefore supports further investigation of mcfDNA dynamics as a potential indicator of surgical source control. Importantly, the negative predictive value of postoperative mcfDNA testing remains to be established, particularly given the influence of sequencing depth, as illustrated by patient 5, in whom preoperative plasma sequencing was negative despite detectable pathogen DNA in the excised valve. Persistent postoperative detection of pathogen-derived mcfDNA may provide complementary information regarding residual or metastatic infection. In patient 10, the relative abundance of *E. faecalis*-derived mcfDNA initially decreased following valve surgery but subsequently increased approximately twofold between postoperative days 2 and 5, while maintaining a consistent methylation signature. Subsequent imaging revealed lumbar spondylodiscitis with involvement of the psoas muscle, indicating an additional extracardiac infectious focus. A previous study in patients with *Staphylococcus aureus* and Gram-negative bacteraemia demonstrated an association between prolonged mcfDNA detection and metastatic infection, with each additional day of detection associated with an approximately threefold increase in the odds of metastatic infection [32]. Persistent pathogen-derived mcfDNA following valve surgery may therefore warrant further diagnostic evaluation for residual or metastatic infectious foci. Whether the availability of real-time mcfDNA sequencing results could facilitate earlier diagnostic imaging and clinical intervention remains to be investigated, as sequencing results were not communicated to the treating physicians in the present study.

From a clinical implementation perspective, turnaround time, accessibility and costs are important considerations. The commercial Karius test requires centralised sample processing [33] and has limited accessibility outside the United States [13]. At one US hospital, the median turnaround time from sample receipt at the local laboratory to reporting of the result was three days, with a reported cost of US$2,200 per test [33]. In contrast, our open-source nanopore sequencing workflow enables decentralised analysis within the hospital laboratory, with a turnaround time of as little as 12 hours [27]. Although increasing consumable prices have raised the estimated reagent costs from approximately €100 [27] to €200 per sample, this approach may offer a more accessible and potentially cost-efficient alternative to centralised commercial testing. However, a comprehensive comparison of total diagnostic costs and clinical cost-effectiveness remains necessary.

The strengths of this study include longitudinal sampling before and after valve surgery, direct comparison of plasma sequencing with concurrently obtained blood cultures and microbiological findings from intraoperative specimens, and the inclusion of water and healthy-control samples processed using the same workflow. The integration of read abundance, genomic read distribution, fragmentomic characteristics and DNA methylation profiles enabled a multidimensional characterisation of microbial cfDNA beyond conventional taxonomic read assignment.

### Limitations

This study has several limitations. The small, single-centre cohort included exclusively male patients undergoing valve surgery, limiting the generalisability of the findings. In all ten patients, the causative pathogen had been identified by blood culture before or at enrolment. Consequently, patients with blood culture-negative infective endocarditis, who may benefit most from plasma mcfDNA sequencing, were not represented. Furthermore, the cohort did not include patients with *Staphylococcus aureus* endocarditis, despite its recognised prevalence [3].

Although bioinformatic read assignment was performed independently of clinical information, the designation of the causative pathogen was based on conventional microbiological findings. The present analysis therefore demonstrates diagnostic concordance rather than independent, blinded pathogen identification. Both patients without detectable pathogen-derived mcfDNA had relatively low preoperative sequencing depths. In one of these patients (patient 5), 16S rRNA gene sequencing of the excised valve identified the causative pathogen, although the detected DNA may have originated from non-viable bacteria [9]. Water controls were not available on all flow cells, limiting the assessment of run-specific background contamination.

The pooled fragmentomic analyses were dominated by patient 10, who contributed 91.8% of all pathogen-associated reads. Nevertheless, similar fragmentomic characteristics were observed in several patients with substantially lower read counts. The fragmentomic and methylation analyses were exploratory. As no predefined diagnostic thresholds were applied, the sensitivity and specificity of fragmentomics-enhanced pathogen identification could not be determined. Furthermore, the final read assignment criteria were partially refined using data from the present cohort, precluding an entirely independent evaluation of the analytical workflow.

Postoperative sampling was limited to the first five days after surgery, turnaround time was not assessed, and the relationship between mcfDNA dynamics and long-term clinical outcomes, particularly infection recurrence, was not investigated.

### Conclusions

Nanopore-based plasma mcfDNA sequencing enabled the detection of causative pathogens in patients with infective endocarditis despite ongoing antibiotic therapy. The integration of fragmentomic characteristics provided complementary molecular information supporting the differentiation of pathogen-derived mcfDNA from commensal and contaminant DNA, even at low pathogen-associated read counts. The rapid postoperative decline in pathogen-derived mcfDNA and its persistence in a patient with an additional extracardiac infectious focus highlight the potential of this approach for monitoring surgical source control and identifying residual infection.

Current antibiotic treatment durations for infective endocarditis are largely determined by predefined treatment regimens rather than individual evidence of infection resolution [2]. Although the POET trial demonstrated the feasibility of transitioning clinically stable patients from intravenous to oral antibiotic therapy [34], reliable biomarkers to guide individualised treatment duration remain lacking.

Prospective studies incorporating serial postoperative plasma sampling and long-term clinical follow-up are warranted to establish the negative predictive value of mcfDNA sequencing for residual or recurrent infection. Subsequent randomised controlled trials could evaluate whether mcfDNA-guided treatment strategies allow safe individualisation of antibiotic treatment duration. If validated, this approach could contribute to reducing unnecessary antibiotic exposure, treatment-associated adverse events and prolonged hospitalisation.

## Methods

### Study design and participants

This single-centre, non-interventional, observational study was conducted at Jena University Hospital, Germany. Plasma cfDNA was analysed using hypothesis-free metagenomic nanopore sequencing based on an extension of our previously published workflow [27]. Sequencing results were not communicated to the treating physicians and did not influence clinical management.

Patients with infective endocarditis were enrolled upon admission for valve surgery or once the indication for surgical intervention had been established. The analysis included ten patients who underwent valve surgery between July and November 2026 and had both preoperative and postoperative plasma sequencing data available. Four additional patients were enrolled but excluded. In three patients, prolonged storage of samples or sequencing libraries precluded analysis, one of whom was subsequently diagnosed with spondylitis rather than infective endocarditis. The fourth patient had possible infective endocarditis without microbiological confirmation and did not undergo valve surgery.

The study, including blood sampling from healthy volunteers, was conducted in accordance with the Declaration of Helsinki and approved by the Ethics Committee of Jena University Hospital (protocol no. 2024-3582-BO-A). Written informed consent was obtained from all patients and healthy volunteers.

### Blood sampling and clinical data collection

Blood samples for plasma sequencing were collected concurrently with blood cultures before valve surgery, with follow-up sampling scheduled for postoperative days 2 and 4 or 5. Sampling times were recorded relative to valve surgery (day 0). All preoperative samples were collected before surgical intervention.

Two blood collection tubes per sampling time point were processed and sequenced independently whenever available. Most blood samples, particularly those collected postoperatively, were obtained through indwelling central venous or arterial catheters.

Clinical data, including microbiological findings and antibiotic treatment, were retrieved from patient records and microbiology reports.

### Conventional microbiological and molecular diagnostics

The causative pathogen in each patient was defined based on routine microbiological findings, including blood cultures and microbiological analyses of excised valve tissue or intraoperative swabs using culture, PCR, loop-mediated isothermal amplification (LAMP) and 16S rRNA gene sequencing (Table 2, Table S5). Blood cultures were collected concurrently with each preoperative plasma sample at our centre (Table 3). Excised valve tissue was homogenised using sterile mortars and pestles. For aerobic culture, tissue homogenates were inoculated onto Columbia blood agar and chocolate agar and incubated at 37 °C in an atmosphere containing 5% CO₂ for 48 h. Brain–heart infusion broth was additionally inoculated and incubated for seven days. For anaerobic culture, tissue homogenates were inoculated onto Schaedler agar and incubated under anaerobic conditions at 37 °C for four days. Intraoperative swabs were directly inoculated onto the same aerobic and anaerobic culture media.

Blood cultures were collected in BD BACTEC Standard/10 Aerobic/F and Lytic/10 Anaerobic/F bottles and incubated in the automated BACTEC system for up to 21 days before being reported as negative. Microorganisms recovered by culture were identified by MALDI-TOF mass spectrometry (VITEK MS, bioMérieux). In parallel, valve tissue homogenates, intraoperative swabs and positive blood cultures were screened for selected pathogens and antimicrobial resistance genes using LAMP (eazyplex, AmplexDiagnostics).

### 16S rRNA gene sequencing of valve tissue

Excised valve tissue from six patients with infective endocarditis and five non-infected stenotic heart valves (serving as controls) was subjected to 16S rRNA gene sequencing using the same sample processing and analytical workflow. Residual tissue from excised heart valves (50 mg per sample) was homogenised by bead beating using 14 steel beads (3.5 mm diameter) in a FastPrep-24 5G homogeniser (MP Biomedicals, California, USA). Homogenisation was performed at 8 m/s for three cycles of 60 s, with 5 min cooling intervals between cycles. Genomic DNA was extracted using the ZymoBIOMICS DNA Microprep Kit (Zymo Research, Irvine, CA, USA). Approximately 200 ng of extracted DNA per sample was submitted to Novogene GmbH (Planegg, Germany) for amplification of the V3–V4 region of the 16S rRNA gene and paired-end Illumina sequencing using the provider’s standard amplicon sequencing protocol.

Sequencing data were processed using a Nextflow-based pipeline incorporating DADA2 v1.34.0, cutadapt v5.1 and VSEARCH v2.30.4. Primer sequences were removed using cutadapt with a maximum error rate of 10% and a minimum overlap of 6 bp; untrimmed reads were discarded. Reads were quality-filtered and truncated using the DADA2 filterAndTrim function (truncQ = 2, maxEE = 2, maxN = 0, removal of PhiX reads), with sample-specific truncation lengths determined from positional quality profiles. Error models were trained on pooled filtered reads and applied to sample-wise denoising using independent sample inference. Paired-end reads were subsequently merged, and chimeric sequences were removed using the consensus method implemented in removeBimeraDenovo, yielding an amplicon sequence variant (ASV) table.

Taxonomic assignment was performed using the DADA2 assignTaxonomy function across seven taxonomic ranks, from kingdom to species, with a minimum bootstrap confidence of 50% and reverse-complement matching enabled. A custom reference database was constructed from GTDB release 226 and the SILVA v144 DADA2 training set. GTDB reference sequences were restricted to high-quality type-strain isolates with ≥99% genome completeness, ≤1% contamination, full-length small-subunit rRNA gene sequences and no ambiguous nucleotides. Both reference datasets were trimmed in silico to the V3–V4 region of the 16S rRNA gene, dereplicated, clustered at 100% sequence identity and taxonomically relabelled using a weighted lowest common ancestor approach (confidence ≥0.8), with priority given to GTDB annotations. Species-level assignments were further refined by global sequence alignment using VSEARCH, with a minimum sequence identity of 98.7% and retention of top-scoring hits only. 16S rRNA gene sequencing was not performed on valve tissue from patients 6, 9 and 10 for logistical reasons. In patient 8, no excised valve tissue was available for analysis.

### Assessment of antibiotic exposure

The duration of antibiotic therapy was calculated in calendar days from the first antibiotic dose up to and including the day of blood sampling. For the patient sampled before the first documented antibiotic dose (patient 9), no day of antibiotic therapy was counted. Where the exact initiation of antibiotic therapy could not be established or previous antibiotic treatment was insufficiently documented, the recorded duration represented the minimum documented treatment duration (patients 3, 9 and 10).

### Plasma, libraries and sequencing

Blood samples were collected in S-Monovette® cfDNA Exact tubes (Sarstedt). Plasma was separated by sequential centrifugation at 1,900 × *g* and 16,000 × *g* for 10 min each. Cell-free DNA (cfDNA) was isolated using the QIAamp MinElute ccfDNA Midi Kit (Qiagen) and eluted in 46 µL, corresponding to the input volume specified in the Oxford Nanopore Technologies protocol *Human cfDNA singleplex sequencing from blood using SQK-LSK114* (CFS_9207_v114_revG_03Aug2026). The cfDNA concentration was determined using the Qubit dsDNA High Sensitivity assay (Thermo Fisher Scientific). The processed plasma volume was 4.0–6.0 mL per blood collection tube.

Sequencing libraries were prepared using the Native Barcoding Kit 24 V14 (SQK-NBD114.24; Oxford Nanopore Technologies) with the entire cfDNA eluate obtained from each blood collection tube. Sequencing was performed on a GridION platform using R10.4.1 flow cells (FLO-MIN114; Oxford Nanopore Technologies).

A total of 75 sequencing library datasets, comprising 61 patient-derived, ten water-control and four healthy-control datasets, were generated across 16 flow cells. Libraries were pooled according to their molar amounts before adapter ligation, aiming to load no more than 2,500 fmol per flow cell. Fourteen flow cells were used for a single sequencing run, one was washed and reused once (patient 1), and another was washed and reused twice (patients 1 and 2) using the Flow Cell Wash Kit (EXP-WSH004; Oxford Nanopore Technologies).

For patient 10, all six patient-derived libraries and one water control were sequenced on two separate flow cells. Sequencing data from each flow cell were analysed independently, and read counts obtained from the same blood collection tube were subsequently combined. Detailed information on sequencing devices, flow cells, library preparation kits, software versions and library-specific read counts is provided in Tables S1 and S2.

### Negative and healthy-control samples

A total of 20 water-control sequencing datasets and 18 plasma samples from healthy volunteers were included in the analysis. Of these, ten water-control datasets and four healthy-control samples were generated alongside patient samples as part of the present study. The remaining ten water-control datasets and 14 healthy-control samples were obtained from other sequencing runs performed by our group, including four healthy-control samples from a parallel study.

All controls were analysed using the same bioinformatic pipeline as the patient samples. Water controls served as negative process controls and were processed through the entire workflow, starting with cfDNA isolation. Ten of the 16 flow cells used in the present study included a water control. Samples from 12 of the 28 blood draws were sequenced on flow cells without a corresponding water control.

### Basecalling, taxonomic classification and genome alignment

Raw sequencing signals were basecalled and demultiplexed using Dorado v2.1.2 (Oxford Nanopore Technologies) with the super-accuracy model (dna_r10.4.1_e8.2_400bps_sup@v5.2.0) and the modification model 5mCG_5hmCG@v2.

Host-derived and microbial reads were differentiated using a two-step alignment strategy with minimap2 v2.26 (preset *sr*) [35]. First, all reads were aligned to the human reference genome GRCh38 (primary assembly). Reads with a primary alignment mapping quality (MAPQ) ≥20 were classified as host-derived unless reassigned during the subsequent alignment step. Second, all reads were competitively aligned against 1,182 reference genomes, comprising 1,165 microbial and 15 viral genomes from NCBI RefSeq and GenBank, the mock cfDNA reference genome and the complete human reference genome T2T-CHM13v2.0 [36], with secondary alignments disabled (Supplementary Dataset 1). Reads that aligned to T2T-CHM13v2.0 but lacked a GRCh38 alignment at MAPQ ≥20 were excluded from microbial read assignment and were not included in the host-derived read counts. Host-derived reads were not examined for individual genetic variants.

Complementary taxonomic classification using Kraken2 v2.1.3 [37] ( --minimum-hit-groups 6) was performed on reads with a mean quality score ≥9 lacking a GRCh38 alignment at MAPQ ≥20. The Kraken2 database was generated on 7 October 2026 (*k* = 35, *l* = 31; 1,437,410 sequences). Kraken2 classifications were used to identify additional reference genomes and cross-check alignment-based assignments, but not for quantitative read counting. Reference genomes of newly identified taxa were automatically incorporated into the genome collection. Alignments were sorted and filtered using SAMtools v1.19.2 [38].

### Read assignment and filtering criteria

Microbial read assignment was initially based on four alignment criteria: (i) primary alignment to a non-human reference genome with MAPQ ≥20, (ii) sequence divergence ≤5% of the aligned length, (iii) soft clipping ≤35% of the total read length, and (iv) absence of supplementary alignments with MAPQ ≥20 to another organism. Species that could not be reliably differentiated by routine microbiological identification or sequence alignment were classified into species groups (63 species assigned to 15 groups; Table S7). Reads with MAPQ below 20 that met criteria (ii) and (iii) were realigned with secondary alignments enabled. Assignment to a species or species group required all genomes within ten alignment-score points of the best alignment to belong to the same species or group, with no human genome alignment within this score range. Low-complexity reads with a trinucleotide entropy below 3.5 bits were excluded from this additional assignment procedure.

The initial assignment criteria were established using sequencing data from 26 patients from our previously published cohort [27] and a parallel study and were finalised on 16 November 2026. None of these patients was included in the present cohort, although samples from patients 1 and 2 had already been analysed using these criteria before that date.

For the final analysis, the initial criteria were extended to include additional reads with a primary alignment to a non-human reference genome and MAPQ ≥20, while reads with MAPQ below 20 that had been assigned to a species or species group under the initial criteria were retained. Reads associated with four categories of recurrent alignment artefacts were excluded: (i) *Geobacillus* and *Parageobacillus* genomes other than the mock cfDNA reference strain, (ii) a phage sequence identical to a sequencing barcode, (iii) 383 genomic regions exhibiting recurrent read accumulation, and (iv) a tandem repeat in human herpesvirus 6A (Table S8). These refinements were informed by sequencing data that included the present cohort and therefore represent methodological optimisation rather than independent analytical validation.

Read assignment was automated and performed independently of clinical information. Reads assigned to the species or species group corresponding to the causative pathogen identified by conventional microbiological diagnostics were subsequently classified as pathogen-associated reads. Microbial and host-derived read assignments were mutually exclusive.

To assess genomic read distribution and identify potential alignment artefacts, each reference genome was divided into 1,000-bp segments. For each organism and sequencing library, the number of segments containing at least one assigned read and the maximum read count per segment were determined.

### Fragment analysis

Fragment length was defined as the length of the aligned portion of each read and was determined consistently for host-derived cfDNA, pathogen-associated reads, *Cutibacterium acnes* reads and mock cfDNA. All 206,340,002 host-derived reads from the 61 patient-derived library datasets were included without subsampling. DNA fragments assigned to *C. acnes*, a skin commensal and potential contaminant during blood collection, served as a microbial comparator within the same sequencing libraries.

Fragment termini were identified from sequence alignments based on the position of sequencing adapters and terminal nucleotides. A read start was considered a valid fragment terminus if the adapter sequence immediately preceded the first aligned base or, following adapter trimming during basecalling, if the alignment began at the first nucleotide of the read. A read end was considered valid if the last aligned base was followed by the adenine introduced during library preparation and the adapter sequence, or if the adapter was absent, no more than one nucleotide followed the alignment and the read terminated in adenine. All other termini were excluded. Consequently, each read contributed zero, one or two analysable fragment ends. The terminal dinucleotide sequence was determined at each valid fragment end, with the distal end evaluated in the reverse-complement orientation.

To account for genome-specific nucleotide composition, terminal CC dinucleotide frequencies were normalised to internal CC frequencies within the corresponding reads. Internal dinucleotides were quantified between positions 20 bases downstream of the first aligned base and 10 bases upstream of the last aligned base. Only reads with at least one valid fragment terminus were included. For groups comprising multiple reference genomes, internal CC frequencies were calculated separately for each genome and weighted according to the number of corresponding fragment ends.

The CC enrichment ratio (*R*_CC_) was calculated as:

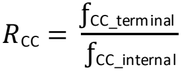

A ratio of 1 indicates equal terminal and internal CC frequencies. The 95% confidence interval was calculated as:

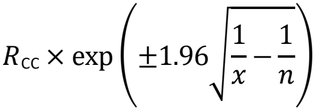

where *x* denotes the number of fragment ends exhibiting the CC motif and *n* the total number of analysable fragment ends. Internal CC frequencies were treated as fixed reference values without incorporating their sampling uncertainty. The CC enrichment metric was developed using data from the present cohort on 6 December 2026 and was considered exploratory, without a predefined diagnostic threshold.

### In vitro-fragmented DNA as a fragmentomic reference

Enzymatically fragmented genomic DNA of *Geobacillus stearothermophilus* ATCC 12980 (mock cfDNA) served as a reference for DNA fragmentation occurring in vitro [27]. As no mock cfDNA reads were detected in the sequencing libraries of the present study, reference reads were obtained from 21 libraries generated in separate sequencing runs performed by our group. Fragment length and fragment-end motifs were analysed using the criteria described above. For untrimmed reads obtained from a parallel study, fragment starts were additionally accepted if the read began with the thymine of the adapter overhang and no more than this single nucleotide preceded the alignment.

### DNA methylation analysis

Reads lacking a primary alignment to GRCh38 at MAPQ ≥20 were subjected to a second basecalling step using Dorado with the modification models 6mA@v1 and 4mC_5mC@v1 for sequence context-independent detection of modified adenine and cytosine residues. Reads were subsequently aligned to the reference genome collection as described above.

Methylation analysis was restricted to the aligned portions of reads meeting the initial read assignment criteria. None of the 42 pathogen-associated reads initially aligned to GRCh38 at MAPQ ≥20 met these criteria. Nucleotides with a modification probability ≥0.8 were classified as methylated, whereas those without an assigned modification probability were classified as unmethylated.

Methylation motifs were identified by analysing five-nucleotide sequence contexts centred on adenine and cytosine residues, without predefined target motifs. Candidate motifs were derived from the most frequently observed methylated sequence contexts in *E. faecalis* reads from patient 10 and subsequently quantified across reads assigned to the corresponding species or species group.

As motif identification and quantification were performed using the same dataset, the analysis was considered exploratory. Host-derived reads were not available for comparative methylation analysis.

### Quantification and postoperative dynamics of pathogen-derived mcfDNA

Read counts from both blood collection tubes were combined for each sampling time point. Relative pathogen abundance was expressed as pathogen-associated reads per million host-derived reads and normalised to the corresponding preoperative value for longitudinal analysis (Figure 3).

To assess whether the postoperative decline in pathogen-associated reads exceeded that expected from differences in sequencing depth, the expected postoperative read count under the assumption of unchanged relative pathogen abundance was calculated as:

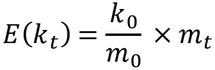

where *k₀* and *m₀* denote the preoperative pathogen-associated and host-derived read counts, respectively, and *m_t_* denotes the host-derived read count at the subsequent sampling time point. Under the null hypothesis of unchanged relative pathogen abundance, the probability of a pathogen-associated read originating from the subsequent sample was defined as:

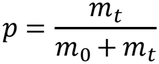

A one-sided exact binomial test was performed, conditional on the combined pathogen-associated read counts of the preoperative and postoperative samples.

To account for postoperative changes in host-derived cfDNA concentrations, the same exact binomial test was repeated with plasma volumes in place of host-derived read counts. The plasma volume represented by each sample was calculated from the amount of sequenced host DNA and the measured cfDNA concentration.

### Statistical analysis

All analyses were descriptive and exploratory, with individual patients representing the primary unit of analysis. Read-level analyses included all eligible sequencing reads without subsampling or extrapolation. Fragment length distributions were summarised using medians and interquartile ranges (IQRs). The 95% confidence interval for the patient-level pathogen detection rate was calculated using the exact binomial method (Clopper–Pearson). Differences in pathogen-associated read counts between sampling time points were assessed using one-sided exact binomial tests implemented in SciPy v1.18.1. Given the exploratory nature of the study, *p*-values were not adjusted for multiple comparisons. Data processing, quantitative analyses and table generation were performed using Python v3.12.3. Data visualisation was performed using R v4.5.0 and ggplot2 v3.5.2.

## Supporting information

Endocarditis_genome_collection_2026-12-11

## Data and code availability

Of the 3,474 microbial reads retained after bioinformatic filtering of the 61 patient-derived sequencing library datasets and ten water-control datasets, 3,471 have been deposited in the European Nucleotide Archive (ENA) under accession number PRJEB132418. To protect patient privacy, host-derived reads and unassigned reads were excluded from the deposited dataset. For three reads, the sequence that would otherwise have been deposited also aligned in full to the human reference genome GRCh38; these reads were therefore not deposited. Of 197 reads, only the segments aligned to non-human genomes were deposited. Sequencing reads from healthy-control samples were not included in the deposited dataset. The complete bioinformatic analysis code is available from the corresponding author upon reasonable request. Artificial intelligence (AI)-assisted tools (Claude, Anthropic) were used to support the development of parts of the analysis code. All analytical procedures were specified by the authors, who reviewed and tested the code, verified its output against the raw sequencing data and take full responsibility for the analytical workflow and its results.

## Key resources

| **Resource** | **Source** | **Identifier or version** |
|---|---|---|
| **Biological samples** |  |  |
| Plasma of ten patients with infective endocarditis | Jena University Hospital | This study |
| Plasma of healthy volunteers (18 healthy-control samples) | Jena University Hospital | This study and other sequencing runs of our group |
| **Kits and consumables** |  |  |
| Blood collection tube | Sarstedt | S-Monovette® cfDNA Exact |
| Native Barcoding Kit 24 V14 | Oxford Nanopore Technologies | SQK-NBD114.24 |
| Flow cell R10.4.1 | Oxford Nanopore Technologies | FLO-MIN114 |
| cfDNA isolation kit | Qiagen | QIAamp MinElute ccfDNA Midi Kit |
| DNA quantification assay | Thermo Fisher Scientific | Qubit dsDNA High Sensitivity assay |
| Flow cell wash kit | Oxford Nanopore Technologies | EXP-WSH004 |
| **Instrument** |  |  |
| GridION | Oxford Nanopore Technologies | GridION X5 Mk1 |
| **Deposited data and reference genomes** |  |  |
| **Resource** | **Source** | **Identifier or version** |
| Counted reads of this study | This study | ENA: PRJEB132418 |
| Human reference genome GRCh38, primary assembly | Ensembl; https://www.ensembl.org | Homo_sapiens.GRCh38.dna.primary_assembly.fa, 194 sequences, file of 13 February 2024 |
| Human genome T2T-CHM13v2.0 | NCBI RefSeq | GCF_009914755.1 |
| Genome of *G. stearothermophilus* ATCC 12980 | NCBI RefSeq | GCF_030369615.1 |
| Genome collection for the second alignment step | NCBI RefSeq and GenBank genomes; this study | 1,182 genomes, 9,451 sequences, 8,007,373,161 bases; built 13 November 2026; accessions in Supplementary Dataset 1 |
| Kraken2 database | This study; RefSeq archaea, viruses, fungi, protozoa, plasmids and UniVec_Core, 75,048 bacterial genomes, human GRCh38.p14 and T2T-CHM13, 77 helminth and protozoan genomes, 27 mitochondrial genomes of *Taenia* and *Echinococcus* species | Built 7 October 2026; *k* = 35, *l* = 31; 1,437,410 sequences |
| **Software and algorithms** |  |  |
| MinKNOW | Oxford Nanopore Technologies | 26.01.15 (recorded for 9 of 16 flow cells) |
| Dorado | Oxford Nanopore Technologies; https://github.com/nanoporetech/dorado | 2.1.2 |
| Basecalling model | Oxford Nanopore Technologies | dna_r10.4.1_e8.2_400bps_sup@v5.2.0 |
| Modification models | Oxford Nanopore Technologies | 5mCG_5hmCG@v2 (first basecalling); 6mA@v1 and 4mC_5mC@v1 (second basecalling) |
| minimap2 | Li [35]; https://github.com/lh3/minimap2 | 2.26-r1175 |
| SAMtools | Danecek et al. [38]; https://www.htslib.org | 1.19.2 |
| Kraken2 | Wood et al. [37]; https://github.com/DerrickWood/kraken2 | 2.1.3 |
| Python | https://www.python.org | 3.12.3 |
| pysam, NumPy, pandas, SciPy, openpyxl | https://pypi.org | 0.24.0, 2.5.2, 3.0.5, 1.18.1, 3.1.5 |
| R | https://www.r-project.org | 4.5.0 |
| ggplot2, dplyr, readr, tidyr, patchwork, ggtext, gtable, ragg | https://cran.r-project.org | 3.5.2, 1.1.4, 2.1.5, 1.3.1, 1.3.0, 0.1.2, 0.3.6, 1.4.0 |
| Analysis code of this study | This study | Available from the corresponding author upon reasonable request |

## Author contributions

Conceptualisation: MWP, MB, CB, SM; Methodology: CB, SM, MB; Investigation: SF, NE, SG, MB, ZF; Clinical data collection and patient recruitment: MB, SF, ZF; Sample collection and processing: ZF, MB, SF, SH; Microbiological and molecular diagnostics: SG; Sequencing and bioinformatic analysis: RS, MK, CB, MB; Formal analysis: MB, NE, SM, RS, SG; Data curation: MB, CB, RS; Resources: BL, TD; Visualisation: MB; Writing – original draft: MB; Writing – review and editing: MB, OM, MWP, SH; Supervision: MWP, OM, MB; Project administration: MB; Funding acquisition: MWP, OM. All authors reviewed and approved the final manuscript.

## IKARUS Study Group

The members of the IKARUS Study Group are Philine Fleckenstein, Murat Mukharyamov, Sandesh Dinesh, Jürgen Bogoviku, Laurent Poirel, Mahmoud Diab, Leif E. Sander, Johann Bauersachs, Achim Kaasch, P. Christian Schulze and Karolin Ulbricht.

## Data Availability

Of the 3,474 microbial reads retained after bioinformatic filtering of the 61 patient-derived sequencing library datasets and ten water-control datasets, 3,471 have been deposited in the European Nucleotide Archive (ENA) under accession number PRJEB132418. To protect patient privacy, host-derived reads and unassigned reads were excluded from the deposited dataset. For three reads, the sequence that would otherwise have been deposited also aligned in full to the human reference genome GRCh38; these reads were therefore not deposited. Of 197 reads, only the segments aligned to non-human genomes were deposited. Sequencing reads from healthy-control samples were not included in the deposited dataset. The complete bioinformatic analysis code is available from the corresponding author upon reasonable request.

https://www.ebi.ac.uk/ena/browser/view/PRJEB132418

## Acknowledgements and funding

This study was supported by the Else Kröner-Fresenius-Stiftung through the IKARUS Clinician Scientist Programme (Else Kröner Forschungskolleg, grant no. 2023_EKFK.19), by an Innovation Ticket from JENAINNOVATION funded by the Carl-Zeiss-Stiftung, and by the Free State of Thuringia through its Research Group Funding Programme (grant no. 2024 FGR 0046). The funders had no role in study design, data collection, analysis, interpretation, manuscript preparation or the decision to publish.

## Use of artificial intelligence

Generative artificial intelligence (AI) tools, including Claude (Anthropic) and ChatGPT (OpenAI), were used to support manuscript preparation, language editing and checks for internal consistency. All AI-assisted content was critically reviewed, verified and revised by the authors, who take full responsibility for the accuracy and integrity of the manuscript. The use of AI-assisted tools in the development of the bioinformatic analysis code is described in the Data and code availability section.

## Supplementary information

**Supplementary Tables:** The document contains eight supplementary tables providing detailed sequencing metadata, organism-specific read counts, microbiological findings, fragmentomic characteristics and information on bioinformatic read assignment and filtering.

Table S1. Sequencing flow cells and run characteristics.

Table S2. Sequencing libraries and read counts.

Table S3. Reads of all organisms per patient and plasma sample.

Table S4. Definition of variables in Supplementary Table S3.

Table S5. 16S rRNA gene sequencing of excised valves from six patients with infective endocarditis and five non-infected controls.

Table S6. Summary of fragmentomic characteristics of host-derived, pathogen-derived, commensal-derived and mock cfDNA.

Table S7. Taxonomic species groups used for microbial read assignment. Table S8. Genomic regions excluded due to recurrent alignment artefacts.

**Supplementary Dataset 1. Reference genome collection for competitive sequence alignment.** Provided as a separate Excel file (*Endocarditis_genome_collection_2026-12-11.xlsx*). The minimap2 index comprised 1,182 reference genomes (9,451 sequences, 8,007,373,161 bases), with one genome per species label, including the complete human reference genome T2T-CHM13v2.0. Three assemblies are listed under two species labels each. The first worksheet provides the role of each genome within the reference collection, assembly accession number and source, assembly level, NCBI organism name as recorded at download, number of sequences, total genome length, and accession number and description of the first sequence. Metadata fields are left empty where download records were unavailable. All sequence accession numbers and lengths correspond to those used in the minimap2 index. The second worksheet lists all 9,451 individual sequences included in the reference genome collection.

