## Supplementary_Tables_2026-12-21 for "Fragmentomics of plasma microbial cell-free DNA supports pathogen detection during antibiotic therapy and postoperative monitoring in infective endocarditis"

**Corresponding Author:** Micha.Banz@med.uni-jena.de



This study was supported by the Else Kröner-Fresenius-Stiftung through the IKARUS Clinician Scientist Programme (Else Kröner Forschungskolleg, grant no. 2023_EKFK.19), by an Innovation Ticket from JENAINNOVATION funded by the Carl-Zeiss-Stiftung, and by the Free State of Thuringia through its Research Group Funding Programme (grant no. 2024 FGR 0046).

**Table S1. Sequencing flow cells and run characteristics.** Overview of flow cells, sequencing devices, library preparation kits, MinKNOW versions, flow cell reuse, control libraries and sequencing output. Flow-cell type, kit and MinKNOW version from the MinKNOW final summary, the MinKNOW run report or the POD5 file header; the last column names the source. A dash (–) marks entries not contained in the run information available for this analysis. Washed and reused: washed with the Flow Cell Wash Kit (EXP-WSH004) after a run and used again (laboratory record). Reads of the libraries: reads of the listed libraries after demultiplexing. Reads (MinKNOW): the read number that MinKNOW reported for the run. Water controls: water-control libraries on the flow cell; the water control of patient 10 was sequenced on both flow cells of this patient and is counted on each.

| flow cell | flow cell type | kit | MinKNOW version | device | runs on this flow cell | washed and reused | patient libraries | patients | water controls | healthy-control libraries | reads of the libraries | reads (MinKNOW) | source of the run information |
|---|---|---|---|---|---|---|---|---|---|---|---|---|---|
| FBD77489 | – | SQK-NBD114.24 | – | GridION X5 Mk1 | 1 | no (new flow cell, single run) | 6 | 7 | 1 | 0 | 13,814,466 | – | MinKNOW final summary |
| FBF86477 | FLO-MIN114 | SQK-NBD114.24 | 26.01.15 | GridION X5 Mk1 | 2 | yes: washed after the first run and reused once | 4 | 1 | 0 | 0 | 8,399,251 | – | POD5 file header |
| FBH06487 | – | – | – | GridION X5 Mk1 | 1 | no (new flow cell, single run) | 2 | 3 | 0 | 0 | 641,607 | – | no MinKNOW report or POD5 file available |
| FBH06643 | – | – | – | GridION X5 Mk1 | 1 | no (new flow cell, single run) | 2 | 3 | 0 | 0 | 2,154,497 | – | no MinKNOW report or POD5 file available |
| FBH07129 | FLO-MIN114 | SQK-NBD114.24 | 26.01.15 | GridION X5 Mk1 | 3 | yes: washed after each run and reused twice | 6 | 1, 2 | 0 | 0 | 3,166,214 | – | POD5 file header |
| FBH45409 | – | SQK-NBD114.24 | 26.01.15 | GridION X5 Mk1 | 1 | no (new flow cell, single run) | 4 | 4 | 0 | 0 | 21,077,439 | – | POD5 file header |
| FBH48012 | – | SQK-NBD114.24 | – | GridION X5 Mk1 | 1 | no (new flow cell, single run) | 2 | 5 | 1 | 0 | 27,114,778 | – | MinKNOW final summary |
| FBH48180 | – | SQK-NBD114.24 | – | GridION X5 Mk1 | 1 | no (new flow cell, single run) | 3 | 6 | 1 | 0 | 11,636,798 | – | MinKNOW final summary |
| FBH54328 | FLO-MIN114 | SQK-NBD114.24 | 26.01.15 | GridION X5 Mk1 | 1 | no (new flow cell, single run) | 6 | 10 | 1 | 0 | 25,647,327 | 28,726,958 | MinKNOW final summary and MinKNOW run report |
| FBH54532 | FLO-MIN114 | SQK-NBD114.24 | 26.01.15 | GridION X5 Mk1 | 1 | no (new flow cell, single run) | 6 | 9 | 0 | 0 | 24,565,734 | 26,913,278 | MinKNOW final summary and MinKNOW run report |
| FBH54733 | FLO-MIN114 | SQK-NBD114.24 | 26.01.15 | GridION X5 Mk1 | 1 | no (new flow cell, single run) | 6 | 10 | 1 | 0 | 26,986,563 | 29,492,869 | MinKNOW final summary and MinKNOW run report |
| FBH77274 | – | SQK-NBD114.24 | – | GridION X5 Mk1 | 1 | no (new flow cell, single run) | 2 | 6 | 1 | 0 | 14,392,950 | – | MinKNOW final summary |
| FBH77730 | – | SQK-NBD114.24 | 26.01.15 | GridION X5 Mk1 | 1 | no (new flow cell, single run) | 2 | 5 | 1 | 0 | 23,491,922 | – | POD5 file header |
| FBH82750 | FLO-MIN114 | SQK-NBD114.24 | 26.01.15 | GridION X5 Mk1 | 1 | no (new flow cell, single run) | 6 | 8 | 1 | 0 | 19,563,050 | 22,214,430 | MinKNOW final summary and MinKNOW run report |
| FBH85815 | – | SQK-NBD114.24 | – | GridION X5 Mk1 | 1 | no (new flow cell, single run) | 1 | 6 | 1 | 0 | 19,838,528 | – | MinKNOW final summary |

| flow cell | flow cell type | kit | MinKNOW version | device | runs on this flow cell | washed and reused | patient libraries | patients | water controls | healthy-control libraries | reads of the libraries | reads (MinKNOW) | source of the run information |
|---|---|---|---|---|---|---|---|---|---|---|---|---|---|
| FBH85947 | – | SQK-NBD114.24 | 26.01.15 | GridION X5 Mk1 | 1 | no (new flow cell, single run) | 3 | 4, 5 | 1 | 4 | 7,142,970 | – | POD5 file header |

**Table S2. Sequencing libraries and read counts.** Overview of individual sequencing libraries, including patient identifiers, sampling time points, blood collection tubes, barcode assignments, total read counts, host-derived reads and mock cfDNA reads. Barcodes of the Native Barcoding Kit 24 V14 (NB01 to NB24). A library sequenced on two flow cells is listed on each (patient 10: six blood collection tubes and their water control). Time relative to surgery as in Table 3 (the day of surgery is day 0). Host-derived reads: reads whose primary alignment to GRCh38 (primary assembly) had a mapping quality of at least 20, without the 76 reads that the second alignment step counted for an organism; each read was counted either as a host-derived read or for an organism. Reads on the mock-cfDNA genome: reads on the genome of the *Geobacillus stearothermophilus* strain used for mock cfDNA, assigned under the initial criteria or with a mapping quality of at least 20.

| flow cell | library | patient | sample | time relative to surgery | blood collection tube | barcode | reads | host-derived reads | reads on the mock-cfDNA genome |
|---|---|---|---|---|---|---|---|---|---|
| FBD77489 | patient | 7 | 1 | 2 days before surgery | a | NB12 | 1,372,214 | 1,130,662 | 0 |
| FBD77489 | patient | 7 | 1 | 2 days before surgery | b | NB13 | 1,439,790 | 1,205,566 | 0 |
| FBD77489 | patient | 7 | 2 | day 2 | a | NB14 | 2,305,022 | 1,758,089 | 0 |
| FBD77489 | patient | 7 | 2 | day 2 | b | NB15 | 2,449,175 | 1,872,026 | 0 |
| FBD77489 | patient | 7 | 3 | day 5 | a | NB16 | 1,160,339 | 925,594 | 0 |
| FBD77489 | patient | 7 | 3 | day 5 | b | NB17 | 5,060,156 | 4,033,392 | 0 |
| FBD77489 | water control | | | | | NB19 | 27,770 | 16,128 | 0 |
| FBF86477 | patient | 1 | 1 | 2 days before surgery | a | NB10 | 2,729,349 | 2,170,354 | 0 |
| FBF86477 | patient | 1 | 1 | 2 days before surgery | b | NB11 | 4,291,680 | 3,375,967 | 0 |
| FBF86477 | patient | 1 | 2 | day 2 | a | NB12 | 607,977 | 451,929 | 0 |
| FBF86477 | patient | 1 | 2 | day 2 | b | NB13 | 770,245 | 585,652 | 0 |
| FBH06487 | patient | 3 | 1 | 3 days before surgery | a | NB22 | 187,085 | 155,237 | 0 |
| FBH06487 | patient | 3 | 1 | 3 days before surgery | b | NB23 | 454,522 | 381,148 | 0 |
| FBH06643 | patient | 3 | 2 | day 2 | a | NB24 | 1,372,315 | 1,114,970 | 0 |
| FBH06643 | patient | 3 | 2 | day 2 | b | NB03 | 782,182 | 616,745 | 0 |
| FBH07129 | patient | 1 | 3 | day 4 | a | NB16 | 630,830 | 485,413 | 0 |
| FBH07129 | patient | 1 | 3 | day 4 | b | NB17 | 414,790 | 312,192 | 0 |
| FBH07129 | patient | 2 | 1 | 3 days before surgery | a | NB14 | 660,728 | 514,232 | 0 |
| FBH07129 | patient | 2 | 1 | 3 days before surgery | b | NB15 | 448,028 | 345,817 | 0 |
| FBH07129 | patient | 2 | 2 | day 2 | a | NB18 | 543,819 | 421,479 | 0 |
| FBH07129 | patient | 2 | 2 | day 2 | b | NB19 | 468,019 | 367,558 | 0 |
| FBH45409 | patient | 4 | 2 | day 2 | a | NB13 | 4,487,796 | 3,796,926 | 0 |
| FBH45409 | patient | 4 | 2 | day 2 | b | NB14 | 6,395,766 | 5,518,522 | 0 |
| FBH45409 | patient | 4 | 3 | day 4 | a | NB15 | 4,914,109 | 4,167,628 | 0 |
| FBH45409 | patient | 4 | 3 | day 4 | b | NB16 | 5,279,768 | 4,529,861 | 0 |
| FBH48012 | patient | 5 | 2 | day 2 | b | NB22 | 14,384,035 | 12,578,277 | 0 |
| FBH48012 | patient | 5 | 3 | day 4 | a | NB20 | 12,590,895 | 10,772,972 | 0 |
| FBH48012 | water control | | | | | NB23 | 139,848 | 107,002 | 0 |
| FBH48180 | patient | 6 | 1 | 1 day before surgery | a | NB20 | 4,983,720 | 4,230,832 | 0 |
| FBH48180 | patient | 6 | 2 | day 2 | a | NB22 | 3,216,770 | 2,564,541 | 0 |
| FBH48180 | patient | 6 | 3 | day 4 | a | NB23 | 3,372,074 | 2,689,578 | 0 |
| FBH48180 | water control | | | | | NB24 | 64,234 | 40,161 | 0 |
| FBH54328 | patient | 10 | 1 | 1 day before surgery | a | NB08 | 3,945,761 | 3,399,700 | 0 |
| FBH54328 | patient | 10 | 1 | 1 day before surgery | b | NB09 | 3,517,316 | 3,033,909 | 0 |
| FBH54328 | patient | 10 | 2 | day 2 | a | NB10 | 4,991,196 | 4,035,136 | 0 |
| FBH54328 | patient | 10 | 2 | day 2 | b | NB11 | 4,793,785 | 3,777,637 | 0 |

| flow cell | library | patient | sample | time relative to surgery | blood collection tube | barcode | reads | host-derived reads | reads on the mock-cfDNA genome |
| --- | --- | --- | --- | --- | --- | --- | --- | --- | --- |
| FBH54328 | patient | 10 | 3 | day 5 | a | NB12 | 3,502,410 | 2,823,030 | 0 |
| FBH54328 | patient | 10 | 3 | day 5 | b | NB13 | 4,841,012 | 3,929,880 | 0 |
| FBH54328 | water control | | | | | NB14 | 55,847 | 39,709 | 0 |
| FBH54532 | patient | 9 | 1 | day of surgery, before the operation | a | NB01 | 3,926,555 | 3,380,268 | 0 |
| FBH54532 | patient | 9 | 1 | day of surgery, before the operation | b | NB02 | 3,723,562 | 3,224,661 | 0 |
| FBH54532 | patient | 9 | 2 | day 2 | a | NB03 | 5,156,239 | 4,222,531 | 0 |
| FBH54532 | patient | 9 | 2 | day 2 | b | NB04 | 4,499,389 | 3,677,896 | 0 |
| FBH54532 | patient | 9 | 3 | day 4 | a | NB05 | 4,387,849 | 3,542,464 | 0 |
| FBH54532 | patient | 9 | 3 | day 4 | b | NB06 | 2,872,140 | 2,251,144 | 0 |
| FBH54733 | patient | 10 | 1 | 1 day before surgery | a | NB08 | 4,028,981 | 3,428,640 | 0 |
| FBH54733 | patient | 10 | 1 | 1 day before surgery | b | NB09 | 3,592,692 | 3,060,945 | 0 |
| FBH54733 | patient | 10 | 2 | day 2 | a | NB10 | 5,367,125 | 4,248,417 | 0 |
| FBH54733 | patient | 10 | 2 | day 2 | b | NB11 | 5,157,996 | 3,946,220 | 0 |
| FBH54733 | patient | 10 | 3 | day 5 | a | NB12 | 3,688,525 | 2,913,128 | 0 |
| FBH54733 | patient | 10 | 3 | day 5 | b | NB13 | 5,086,650 | 4,049,904 | 0 |
| FBH54733 | water control | | | | | NB14 | 64,594 | 45,062 | 0 |
| FBH77274 | patient | 6 | 1 | 1 day before surgery | b | NB22 | 6,697,880 | 5,894,433 | 0 |
| FBH77274 | patient | 6 | 2 | day 2 | b | NB23 | 7,606,923 | 6,699,076 | 0 |
| FBH77274 | water control | | | | | NB24 | 88,147 | 73,662 | 0 |
| FBH77730 | patient | 5 | 2 | day 2 | a | NB13 | 11,308,342 | 9,306,856 | 0 |
| FBH77730 | patient | 5 | 3 | day 4 | b | NB14 | 12,090,138 | 9,689,403 | 0 |
| FBH77730 | water control | | | | | NB15 | 93,442 | 68,508 | 0 |
| FBH82750 | patient | 8 | 1 | 3 days before surgery | a | NB01 | 5,383,174 | 4,619,655 | 0 |
| FBH82750 | patient | 8 | 1 | 3 days before surgery | b | NB02 | 4,645,945 | 3,981,214 | 0 |
| FBH82750 | patient | 8 | 2 | day 3 | a | NB03 | 2,062,399 | 1,687,643 | 0 |
| FBH82750 | patient | 8 | 2 | day 3 | b | NB04 | 2,013,278 | 1,637,199 | 0 |
| FBH82750 | patient | 8 | 3 | day 5 | a | NB05 | 3,221,081 | 2,668,702 | 0 |
| FBH82750 | patient | 8 | 3 | day 5 | b | NB06 | 2,217,834 | 1,821,422 | 0 |
| FBH82750 | water control | | | | | NB07 | 19,339 | 13,457 | 0 |
| FBH85815 | patient | 6 | 3 | day 4 | b | NB19 | 19,659,472 | 17,522,164 | 0 |
| FBH85815 | water control | | | | | NB20 | 179,056 | 153,725 | 0 |
| FBH85947 | patient | 4 | 1 | 4 days before surgery | a | NB05 | 2,033,214 | 1,795,714 | 0 |
| FBH85947 | patient | 4 | 1 | 4 days before surgery | b | NB06 | 2,474,422 | 2,203,391 | 0 |
| FBH85947 | patient | 5 | 1 | 2 days before surgery | a | NB07 | 920,891 | 794,461 | 0 |
| FBH85947 | water control | | | | | NB08 | 11,234 | 7,683 | 0 |
| FBH85947 | healthy control | | | | | NB01 | 444,162 | 396,325 | 0 |
| FBH85947 | healthy control | | | | | NB03 | 438,771 | 390,568 | 0 |
| FBH85947 | healthy control | | | | | NB02 | 416,447 | 371,885 | 0 |
| FBH85947 | healthy control | | | | | NB04 | 403,829 | 358,771 | 0 |

**Table S3. Reads of all organisms per patient and plasma sample.** For each of the ten patients and each blood draw, all organisms with at least one counted read or one read at an excluded site, sorted by counted reads. Patients are labelled as in Table 2; time relative to valve surgery as in Table 3 (the day of surgery is day 0). Reads of both blood collection tubes (a and b) of one draw are given together and separately. All reads of a library were aligned to the genome collection, including those that had aligned to GRCh38 in the first step; a read was counted either for an organism or as a host-derived read. Counted reads are reads assigned under the initial criteria (finalised on 16 November 2026) plus additional reads with a primary alignment on a non-human genome and a mapping quality of at least 20, without reads at four named sites (a kit barcode sequence within one phage genome entry, 383 pile-up windows, a tandem repeat within the genome entry of human herpesvirus 6A, and genomes related to the strain used for mock cfDNA); reads at these sites are listed but not counted. Water-control reads are counted reads of the same organism in the water controls sequenced on the same flow cell(s). The last two columns describe how the counted reads are spread over the genome, in segments of 1,000 bases. Organism names are species or species groups of the genome collection. Reads on the genome of the strain used for mock cfDNA are not listed; no library of this study had one.

| patient | sample | time relative to surgery | organism | reads | reads tube a | reads tube b | endocarditis pathogen | named in other microbiological finding | reads initial criteria | meets initial criteria | reads at excluded sites | excluded site | reads water controls same flow cell | water controls on these flow cells | genome segments with reads | most reads in one segment |
|---|---|---|---|---|---|---|---|---|---|---|---|---|---|---|---|---|
| 1 | 1 | 2 days before surgery | *Streptococcus bovis/equinus* complex | 36 | 16 | 20 | yes | no | 27 | yes | 0 | | no water control | 0 | 36 | 1 |
| 1 | 1 | 2 days before surgery | *Cutibacterium acnes* | 3 | 1 | 2 | no | no | 2 | yes | 0 | | no water control | 0 | 3 | 1 |
| 1 | 1 | 2 days before surgery | *Staphylococcus epidermidis* | 2 | 0 | 2 | no | no | 2 | yes | 0 | | no water control | 0 | 2 | 1 |
| 1 | 1 | 2 days before surgery | *Corynebacterium tuberculostearicum* | 1 | 1 | 0 | no | no | 1 | yes | 0 | | no water control | 0 | 1 | 1 |
| 1 | 1 | 2 days before surgery | *Staphylococcus hominis* | 1 | 1 | 0 | no | no | 1 | yes | 0 | | no water control | 0 | 1 | 1 |
| 1 | 1 | 2 days before surgery | Human gammaherpesvirus 4 | 1 | 1 | 0 | no | no | 1 | yes | 0 | | no water control | 0 | 1 | 1 |
| 1 | 1 | 2 days before surgery | *Acinetobacter johnsonii* | 1 | 1 | 0 | no | no | 0 | no | 0 | | no water control | 0 | 1 | 1 |
| 1 | 1 | 2 days before surgery | *Bacteroides fragilis* | 1 | 0 | 1 | no | no | 0 | no | 0 | | no water control | 0 | 1 | 1 |
| 1 | 1 | 2 days before surgery | *Malassezia restricta* | 1 | 0 | 1 | no | no | 0 | no | 0 | | no water control | 0 | 1 | 1 |
| 1 | 1 | 2 days before surgery | *Neurospora crassa* | 1 | 0 | 1 | no | no | 0 | no | 0 | | no water control | 0 | 1 | 1 |
| 1 | 1 | 2 days before surgery | *Brucella pituitosa* | 0 | 0 | 0 | no | no | 0 | no | 2 | pile-up site | no water control | 0 | | |
| 1 | 1 | 2 days before surgery | *Ligilactobacillus ruminis* | 0 | 0 | 0 | no | no | 0 | no | 1 | pile-up site | no water control | 0 | | |
| 1 | 2 | day 2 | *Brucella pituitosa* | 0 | 0 | 0 | no | no | 0 | no | 1 | pile-up site | no water control | 0 | | |
| 1 | 3 | day 4 | *Brucella pituitosa* | 0 | 0 | 0 | no | no | 0 | no | 5 | pile-up site | no water control | 0 | | |
| 2 | 1 | 3 days before surgery | *Streptococcus dysgalactiae* | 4 | 2 | 2 | yes | no | 2 | yes | 0 | | no water control | 0 | 4 | 1 |
| 2 | 1 | 3 days before surgery | *Cutibacterium acnes* | 1 | 1 | 0 | no | no | 1 | yes | 0 | | no water control | 0 | 1 | 1 |
| 2 | 1 | 3 days before surgery | *Achromobacter xylosoxidans* | 1 | 1 | 0 | no | no | 0 | no | 0 | | no water control | 0 | 1 | 1 |
| 2 | 1 | 3 days before surgery | *Brucella pituitosa* | 0 | 0 | 0 | no | no | 0 | no | 1 | pile-up site | no water control | 0 | | |
| 2 | 2 | day 2 | *Streptococcus dysgalactiae* | 2 | 2 | 0 | yes | no | 2 | yes | 0 | | no water control | 0 | 2 | 1 |
| 2 | 2 | day 2 | *Brucella pituitosa* | 0 | 0 | 0 | no | no | 0 | no | 4 | pile-up site | no water control | 0 | | |
| 3 | 1 | 3 days before surgery | *Klebsiella* phage KPP2018 | 0 | 0 | 0 | no | no | 23 | yes | 24 | kit barcode site; pile-up site | no water control | 0 | | |
| 3 | 1 | 3 days before surgery | *Brucella pituitosa* | 0 | 0 | 0 | no | no | 0 | no | 2 | pile-up site | no water control | 0 | | |
| 3 | 1 | 3 days before surgery | *Pseudonocardia broussonetiae* | 0 | 0 | 0 | no | no | 0 | no | 1 | pile-up site | no water control | 0 | | |
| 3 | 2 | day 2 | *Brucella pituitosa* | 0 | 0 | 0 | no | no | 0 | no | 4 | pile-up site | no water control | 0 | | |
| 3 | 2 | day 2 | *Pseudonocardia broussonetiae* | 0 | 0 | 0 | no | no | 0 | no | 1 | pile-up site | no water control | 0 | | |
| 4 | 1 | 4 days before surgery | *Cutibacterium acnes* | 2 | 2 | 0 | no | no | 2 | yes | 0 | | 0 | 1 | 2 | 1 |
| 4 | 1 | 4 days before surgery | *Streptococcus mitis* group | 2 | 0 | 2 | yes | no | 2 | yes | 0 | | 0 | 1 | 2 | 1 |
| 4 | 1 | 4 days before surgery | *Pseudomonas aeruginosa/paraeruginosa* | 2 | 0 | 2 | no | no | 0 | no | 0 | | 0 | 1 | 1 | 2 |
| 4 | 1 | 4 days before surgery | *Gardnerella vaginalis* | 1 | 1 | 0 | no | no | 1 | yes | 0 | | 0 | 1 | 1 | 1 |
| 4 | 1 | 4 days before surgery | *Klebsiella pneumoniae* complex | 1 | 0 | 1 | no | yes | 1 | yes | 0 | | 0 | 1 | 1 | 1 |
| 4 | 1 | 4 days before surgery | *Staphylococcus hominis* | 1 | 1 | 0 | no | no | 1 | yes | 0 | | 0 | 1 | 1 | 1 |
| 4 | 1 | 4 days before surgery | Human betaherpesvirus 6A | 1 | 1 | 0 | no | no | 1 | yes | 0 | | 0 | 1 | 1 | 1 |
| 4 | 1 | 4 days before surgery | *Ectopseudomonas toyotomiensis* | 1 | 1 | 0 | no | no | 0 | no | 0 | | 0 | 1 | 1 | 1 |
| 4 | 1 | 4 days before surgery | *Brucella pituitosa* | 0 | 0 | 0 | no | no | 0 | no | 11 | pile-up site | 0 | 1 | | |
| 4 | 2 | day 2 | *Klebsiella oxytoca* complex | 5 | 0 | 5 | no | no | 5 | yes | 0 | | no water control | 0 | 5 | 1 |
| 4 | 2 | day 2 | *Acinetobacter baumannii* complex | 2 | 1 | 1 | no | no | 2 | yes | 0 | | no water control | 0 | 2 | 1 |
| 4 | 2 | day 2 | *Cutibacterium acnes* | 2 | 0 | 2 | no | no | 2 | yes | 0 | | no water control | 0 | 2 | 1 |

| patient | sample | time relative to surgery | organism | reads | reads tube a | reads tube b | endocarditis pathogen | named in other microbiological finding | reads initial criteria | meets initial criteria | reads at excluded sites | excluded site | reads water controls same flow cell | water controls on these flow cells | genome segments with reads | most reads in one segment |
|---|---|---|---|---|---|---|---|---|---|---|---|---|---|---|---|---|
| 4 | 2 | day 2 | *Streptococcus mitis* group | 2 | 1 | 1 | yes | no | 1 | yes | 0 | | no water control | 0 | 2 | 1 |
| 4 | 2 | day 2 | *Acinetobacter junii* | 1 | 1 | 0 | no | no | 1 | yes | 0 | | no water control | 0 | 1 | 1 |
| 4 | 2 | day 2 | *Escherichia coli/Shigella* | 1 | 0 | 1 | no | no | 1 | yes | 0 | | no water control | 0 | 1 | 1 |
| 4 | 2 | day 2 | *Methylorubrum extorquens* | 1 | 0 | 1 | no | no | 1 | yes | 0 | | no water control | 0 | 1 | 1 |
| 4 | 2 | day 2 | *Brucella pituitosa* | 0 | 0 | 0 | no | no | 0 | no | 6 | pile-up site | no water control | 0 | | |
| 4 | 2 | day 2 | *Pseudonocardia broussonetiae* | 0 | 0 | 0 | no | no | 0 | no | 2 | pile-up site | no water control | 0 | | |
| 4 | 2 | day 2 | Human betaherpesvirus 6A | 0 | 0 | 0 | no | no | 0 | no | 5 | repeat in the human herpesvirus 6A genome entry | no water control | 0 | | |
| 4 | 3 | day 4 | *Acinetobacter baumannii* complex | 46 | 32 | 14 | no | no | 36 | yes | 0 | | no water control | 0 | 46 | 1 |
| 4 | 3 | day 4 | *Klebsiella oxytoca* complex | 4 | 2 | 2 | no | no | 3 | yes | 0 | | no water control | 0 | 4 | 1 |
| 4 | 3 | day 4 | *Staphylococcus aureus* complex | 3 | 3 | 0 | no | no | 3 | yes | 0 | | no water control | 0 | 3 | 1 |
| 4 | 3 | day 4 | *Cutibacterium acnes* | 2 | 0 | 2 | no | no | 1 | yes | 0 | | no water control | 0 | 2 | 1 |
| 4 | 3 | day 4 | *Acinetobacter lwoffii* | 1 | 0 | 1 | no | no | 1 | yes | 0 | | no water control | 0 | 1 | 1 |
| 4 | 3 | day 4 | *Klebsiella pneumoniae* complex | 1 | 1 | 0 | no | yes | 1 | yes | 0 | | no water control | 0 | 1 | 1 |
| 4 | 3 | day 4 | *Lactobacillus gasseri* | 1 | 0 | 1 | no | no | 1 | yes | 0 | | no water control | 0 | 1 | 1 |
| 4 | 3 | day 4 | *Mammaliicoccus sciuri* | 1 | 1 | 0 | no | no | 1 | yes | 0 | | no water control | 0 | 1 | 1 |
| 4 | 3 | day 4 | *Methylobacterium flocculans* | 1 | 1 | 0 | no | no | 1 | yes | 0 | | no water control | 0 | 1 | 1 |
| 4 | 3 | day 4 | *Brucella pituitosa* | 0 | 0 | 0 | no | no | 0 | no | 6 | pile-up site | no water control | 0 | | |
| 5 | 1 | 2 days before surgery | *Brucella pituitosa* | 0 | 0 | not sequenced | no | no | 1 | yes | 3 | pile-up site | 0 | 1 | | |
| 5 | 2 | day 2 | *Cutibacterium acnes* | 2 | 2 | 0 | no | no | 2 | yes | 0 | | 1 | 2 | 2 | 1 |
| 5 | 2 | day 2 | *Pseudomonas brenneri* | 2 | 2 | 0 | no | no | 1 | yes | 0 | | 0 | 2 | 2 | 1 |
| 5 | 2 | day 2 | *Aeromonas caviae* | 1 | 1 | 0 | no | no | 1 | yes | 0 | | 0 | 2 | 1 | 1 |
| 5 | 2 | day 2 | *Methylobacterium fujisawaense* | 1 | 1 | 0 | no | no | 1 | yes | 0 | | 0 | 2 | 1 | 1 |
| 5 | 2 | day 2 | *Pseudomonas extremaustralis* | 1 | 0 | 1 | no | no | 1 | yes | 0 | | 0 | 2 | 1 | 1 |
| 5 | 2 | day 2 | *Pseudomonas yangonensis* | 1 | 0 | 1 | no | no | 1 | yes | 0 | | 0 | 2 | 1 | 1 |
| 5 | 2 | day 2 | *Burkholderia multivorans* | 1 | 1 | 0 | no | no | 0 | no | 0 | | 0 | 2 | 1 | 1 |
| 5 | 2 | day 2 | *Klebsiella* phage KPP2018 | 0 | 0 | 0 | no | no | 6,493 | yes | 7,084 | kit barcode site; pile-up site | 0 | 2 | | |
| 5 | 2 | day 2 | *Brucella pituitosa* | 0 | 0 | 0 | no | no | 0 | no | 27 | pile-up site | 0 | 2 | | |
| 5 | 2 | day 2 | Human betaherpesvirus 6A | 0 | 0 | 0 | no | no | 0 | no | 2 | repeat in the human herpesvirus 6A genome entry | 0 | 2 | | |
| 5 | 3 | day 4 | *Acinetobacter baumannii* complex | 7 | 7 | 0 | no | no | 5 | yes | 0 | | 0 | 2 | 7 | 1 |
| 5 | 3 | day 4 | *Cutibacterium acnes* | 6 | 4 | 2 | no | no | 5 | yes | 0 | | 1 | 2 | 6 | 1 |
| 5 | 3 | day 4 | *Staphylococcus hominis* | 2 | 0 | 2 | no | no | 2 | yes | 0 | | 0 | 2 | 2 | 1 |
| 5 | 3 | day 4 | *Acinetobacter towneri* | 1 | 1 | 0 | no | no | 1 | yes | 0 | | 0 | 2 | 1 | 1 |
| 5 | 3 | day 4 | *Kosakonia sacchari* | 1 | 0 | 1 | no | no | 1 | yes | 0 | | 0 | 2 | 1 | 1 |
| 5 | 3 | day 4 | *Pseudomonas yangonensis* | 1 | 0 | 1 | no | no | 1 | yes | 0 | | 0 | 2 | 1 | 1 |
| 5 | 3 | day 4 | *Staphylococcus epidermidis* | 1 | 1 | 0 | no | no | 1 | yes | 0 | | 0 | 2 | 1 | 1 |
| 5 | 3 | day 4 | *Corynebacterium tuberculostearicum* | 1 | 1 | 0 | no | no | 0 | no | 0 | | 0 | 2 | 1 | 1 |
| 5 | 3 | day 4 | *Finegoldia magna* | 1 | 1 | 0 | no | no | 0 | no | 0 | | 0 | 2 | 1 | 1 |
| 5 | 3 | day 4 | *Klebsiella* phage KPP2018 | 0 | 0 | 0 | no | no | 1 | yes | 60 | kit barcode site; pile-up site | 0 | 2 | | |
| 5 | 3 | day 4 | *Aspergillus fumigatus* | 0 | 0 | 0 | no | no | 0 | no | 1 | pile-up site | 0 | 2 | | |
| 5 | 3 | day 4 | *Brucella pituitosa* | 0 | 0 | 0 | no | no | 0 | no | 14 | pile-up site | 0 | 2 | | |
| 5 | 3 | day 4 | *Microbacterium proteolyticum* | 0 | 0 | 0 | no | no | 0 | no | 1 | pile-up site | 0 | 2 | | |
| 5 | 3 | day 4 | *Neurospora crassa* | 0 | 0 | 0 | no | no | 0 | no | 1 | pile-up site | 0 | 2 | | |
| 5 | 3 | day 4 | *Pseudonocardia broussonetiae* | 0 | 0 | 0 | no | no | 0 | no | 2 | pile-up site | 0 | 2 | | |
| 5 | 3 | day 4 | Human betaherpesvirus 6A | 0 | 0 | 0 | no | no | 0 | no | 11 | repeat in the human herpesvirus 6A genome entry | 0 | 2 | | |

| patient | sample | time relative to surgery | organism | reads | reads tube a | reads tube b | endocarditis pathogen | named in other microbiological finding | reads initial criteria | meets initial criteria | reads at excluded sites | excluded site | reads water controls same flow cell | water controls on these flow cells | genome segments with reads | most reads in one segment |
|---|---|---|---|---|---|---|---|---|---|---|---|---|---|---|---|---|
| 6 | 1 | 1 day before surgery | *Acinetobacter baumannii* complex | 7 | 0 | 7 | no | no | 5 | yes | 0 | | 0 | 2 | 6 | 2 |
| 6 | 1 | 1 day before surgery | *Cutibacterium acnes* | 4 | 1 | 3 | no | no | 3 | yes | 0 | | 0 | 2 | 4 | 1 |
| 6 | 1 | 1 day before surgery | *Streptococcus gordonii* | 4 | 1 | 3 | yes | no | 0 | no | 0 | | 0 | 2 | 4 | 1 |
| 6 | 1 | 1 day before surgery | *Lactococcus lactis* | 1 | 1 | 0 | no | no | 1 | yes | 0 | | 0 | 2 | 1 | 1 |
| 6 | 1 | 1 day before surgery | *Rhodococcus qingshengii* | 1 | 0 | 1 | no | no | 1 | yes | 0 | | 0 | 2 | 1 | 1 |
| 6 | 1 | 1 day before surgery | *Sphingobium xenophagum* | 1 | 1 | 0 | no | no | 1 | yes | 0 | | 0 | 2 | 1 | 1 |
| 6 | 1 | 1 day before surgery | *Staphylococcus cohnii* | 1 | 1 | 0 | no | no | 1 | yes | 0 | | 0 | 2 | 1 | 1 |
| 6 | 1 | 1 day before surgery | *Stutzerimonas stutzeri* | 1 | 0 | 1 | no | no | 1 | yes | 0 | | 0 | 2 | 1 | 1 |
| 6 | 1 | 1 day before surgery | *Klebsiella* phage KPP2018 | 0 | 0 | 0 | no | no | 121 | yes | 259 | kit barcode site; pile-up site | 0 | 2 | | |
| 6 | 1 | 1 day before surgery | *Aspergillus fumigatus* | 0 | 0 | 0 | no | no | 0 | no | 1 | pile-up site | 0 | 2 | | |
| 6 | 1 | 1 day before surgery | *Brucella pituitosa* | 0 | 0 | 0 | no | no | 0 | no | 22 | pile-up site | 0 | 2 | | |
| 6 | 2 | day 2 | *Cutibacterium acnes* | 1 | 1 | 0 | no | no | 1 | yes | 0 | | 0 | 2 | 1 | 1 |
| 6 | 2 | day 2 | *Klebsiella* phage KPP2018 | 0 | 0 | 0 | no | no | 199 | yes | 388 | kit barcode site; pile-up site | 0 | 2 | | |
| 6 | 2 | day 2 | *Brucella pituitosa* | 0 | 0 | 0 | no | no | 0 | no | 16 | pile-up site | 0 | 2 | | |
| 6 | 3 | day 4 | *Spiroplasma gladiatoris* | 1 | 1 | 0 | no | no | 1 | yes | 0 | | 0 | 2 | 1 | 1 |
| 6 | 3 | day 4 | *Acinetobacter baumannii* complex | 1 | 0 | 1 | no | no | 0 | no | 0 | | 0 | 2 | 1 | 1 |
| 6 | 3 | day 4 | *Cutibacterium acnes* | 1 | 0 | 1 | no | no | 0 | no | 0 | | 4 | 2 | 1 | 1 |
| 6 | 3 | day 4 | *Haemophilus influenzae* | 1 | 0 | 1 | no | no | 0 | no | 0 | | 0 | 2 | 1 | 1 |
| 6 | 3 | day 4 | *Klebsiella* phage KPP2018 | 0 | 0 | 0 | no | no | 9 | yes | 213 | kit barcode site; pile-up site | 0 | 2 | | |
| 6 | 3 | day 4 | *Brucella pituitosa* | 0 | 0 | 0 | no | no | 0 | no | 25 | pile-up site | 0 | 2 | | |
| 6 | 3 | day 4 | *Pseudonocardia broussonetiae* | 0 | 0 | 0 | no | no | 0 | no | 2 | pile-up site | 0 | 2 | | |
| 7 | 1 | 2 days before surgery | *Streptococcus gordonii* | 9 | 4 | 5 | yes | no | 5 | yes | 0 | | 0 | 1 | 9 | 1 |
| 7 | 1 | 2 days before surgery | *Cutibacterium acnes* | 2 | 0 | 2 | no | no | 2 | yes | 0 | | 0 | 1 | 2 | 1 |
| 7 | 1 | 2 days before surgery | *Pseudomonas aeruginosa/paraeruginosa* | 1 | 1 | 0 | no | no | 1 | yes | 0 | | 0 | 1 | 1 | 1 |
| 7 | 1 | 2 days before surgery | *Staphylococcus hominis* | 1 | 1 | 0 | no | no | 1 | yes | 0 | | 0 | 1 | 1 | 1 |
| 7 | 1 | 2 days before surgery | *Streptococcus cristatus* | 1 | 1 | 0 | no | no | 1 | yes | 0 | | 0 | 1 | 1 | 1 |
| 7 | 1 | 2 days before surgery | *Brucella pituitosa* | 0 | 0 | 0 | no | no | 0 | no | 3 | pile-up site | 0 | 1 | | |
| 7 | 1 | 2 days before surgery | *Pseudonocardia broussonetiae* | 0 | 0 | 0 | no | no | 0 | no | 1 | pile-up site | 0 | 1 | | |
| 7 | 2 | day 2 | *Paenalicyclobacillus mengziensis* | 2 | 1 | 1 | no | no | 1 | yes | 0 | | 0 | 1 | 2 | 1 |
| 7 | 2 | day 2 | *Streptococcus gordonii* | 1 | 0 | 1 | yes | no | 0 | no | 0 | | 0 | 1 | 1 | 1 |
| 7 | 2 | day 2 | *Streptococcus mitis* group | 1 | 1 | 0 | no | no | 0 | no | 0 | | 0 | 1 | 1 | 1 |
| 7 | 2 | day 2 | *Brucella pituitosa* | 0 | 0 | 0 | no | no | 0 | no | 5 | pile-up site | 0 | 1 | | |
| 7 | 2 | day 2 | *Pseudonocardia broussonetiae* | 0 | 0 | 0 | no | no | 0 | no | 2 | pile-up site | 0 | 1 | | |
| 7 | 3 | day 5 | *Enterococcus faecium/lactis* | 10 | 3 | 7 | no | no | 7 | yes | 0 | | 0 | 1 | 10 | 1 |
| 7 | 3 | day 5 | *Cutibacterium acnes* | 3 | 1 | 2 | no | no | 3 | yes | 0 | | 0 | 1 | 3 | 1 |
| 7 | 3 | day 5 | *Enterococcus casseliflavus* | 1 | 0 | 1 | no | no | 1 | yes | 0 | | 0 | 1 | 1 | 1 |
| 7 | 3 | day 5 | *Enterococcus gallinarum* | 1 | 0 | 1 | no | no | 1 | yes | 0 | | 0 | 1 | 1 | 1 |
| 7 | 3 | day 5 | *Brucella pituitosa* | 0 | 0 | 0 | no | no | 0 | no | 7 | pile-up site | 0 | 1 | | |
| 7 | 3 | day 5 | *Pseudonocardia broussonetiae* | 0 | 0 | 0 | no | no | 0 | no | 3 | pile-up site | 0 | 1 | | |
| 8 | 1 | 3 days before surgery | *Streptococcus anginosus* group | 105 | 60 | 45 | yes | no | 73 | yes | 0 | | 0 | 1 | 104 | 2 |
| 8 | 1 | 3 days before surgery | *Psychrobacter sanguinis* | 3 | 3 | 0 | no | no | 2 | yes | 0 | | 0 | 1 | 3 | 1 |
| 8 | 1 | 3 days before surgery | *Cutibacterium acnes* | 3 | 1 | 2 | no | no | 1 | yes | 0 | | 0 | 1 | 3 | 1 |
| 8 | 1 | 3 days before surgery | *Leptotrichia trevisanii* | 2 | 0 | 2 | no | no | 2 | yes | 0 | | 0 | 1 | 2 | 1 |
| 8 | 1 | 3 days before surgery | *Streptococcus bovis/equinus* complex | 2 | 0 | 2 | no | no | 2 | yes | 0 | | 0 | 1 | 2 | 1 |
| 8 | 1 | 3 days before surgery | *Brachybacterium paraconglomeratum* | 1 | 1 | 0 | no | no | 1 | yes | 0 | | 0 | 1 | 1 | 1 |
| 8 | 1 | 3 days before surgery | *Lachnoanaerobaculum umeaense* | 1 | 0 | 1 | no | no | 1 | yes | 0 | | 0 | 1 | 1 | 1 |
| 8 | 1 | 3 days before surgery | *Peptoniphilus genitalis* | 1 | 1 | 0 | no | no | 1 | yes | 0 | | 0 | 1 | 1 | 1 |
| 8 | 1 | 3 days before surgery | *Prevotella nigrescens* | 1 | 1 | 0 | no | no | 1 | yes | 0 | | 0 | 1 | 1 | 1 |

| patient | sample | time relative to surgery | organism | reads | reads tube a | reads tube b | endocarditis pathogen | named in other microbiological finding | reads initial criteria | meets initial criteria | reads at excluded sites | excluded site | reads water controls same flow cell | water controls on these flow cells | genome segments with reads | most reads in one segment |
|---|---|---|---|---|---|---|---|---|---|---|---|---|---|---|---|---|
| 8 | 1 | 3 days before surgery | *Streptococcus parasuis* | 1 | 1 | 0 | no | no | 1 | yes | 0 | | 0 | 1 | 1 | 1 |
| 8 | 1 | 3 days before surgery | *Streptococcus sanguinis* | 1 | 0 | 1 | no | no | 1 | yes | 0 | | 0 | 1 | 1 | 1 |
| 8 | 1 | 3 days before surgery | *Burkholderia multivorans* | 1 | 0 | 1 | no | no | 0 | no | 0 | | 0 | 1 | 1 | 1 |
| 8 | 1 | 3 days before surgery | *Citrobacter rodentium* | 1 | 0 | 1 | no | no | 0 | no | 0 | | 0 | 1 | 1 | 1 |
| 8 | 1 | 3 days before surgery | *Comamonas aquatica* | 1 | 1 | 0 | no | no | 0 | no | 0 | | 0 | 1 | 1 | 1 |
| 8 | 1 | 3 days before surgery | *Corynebacterium marquesiae* | 1 | 1 | 0 | no | no | 0 | no | 0 | | 0 | 1 | 1 | 1 |
| 8 | 1 | 3 days before surgery | *Faecalimonas nexilis* | 1 | 0 | 1 | no | no | 0 | no | 0 | | 0 | 1 | 1 | 1 |
| 8 | 1 | 3 days before surgery | *Parageobacillus toebii* | 0 | 0 | 0 | no | no | 1 | yes | 1 | *Geobacillus/Parageobacillus* relative of the mock-cfDNA strain | 0 | 1 | | |
| 8 | 1 | 3 days before surgery | *Brucella pituitosa* | 0 | 0 | 0 | no | no | 0 | no | 9 | pile-up site | 0 | 1 | | |
| 8 | 1 | 3 days before surgery | *Neurospora crassa* | 0 | 0 | 0 | no | no | 0 | no | 1 | pile-up site | 0 | 1 | | |
| 8 | 2 | day 3 | *Cutibacterium acnes* | 6 | 1 | 5 | no | no | 6 | yes | 0 | | 0 | 1 | 6 | 1 |
| 8 | 2 | day 3 | *Pseudomonas aeruginosa/paraeruginosa* | 1 | 0 | 1 | no | yes | 1 | yes | 0 | | 0 | 1 | 1 | 1 |
| 8 | 2 | day 3 | Human gammaherpesvirus 4 | 1 | 1 | 0 | no | no | 1 | yes | 0 | | 0 | 1 | 1 | 1 |
| 8 | 2 | day 3 | *Cutibacterium namnetense* | 1 | 0 | 1 | no | no | 0 | no | 0 | | 0 | 1 | 1 | 1 |
| 8 | 2 | day 3 | Human betaherpesvirus 6A | 1 | 0 | 1 | no | no | 0 | no | 0 | | 0 | 1 | 1 | 1 |
| 8 | 2 | day 3 | *Brucella pituitosa* | 0 | 0 | 0 | no | no | 0 | no | 1 | pile-up site | 0 | 1 | | |
| 8 | 2 | day 3 | *Pseudonocardia broussonetiae* | 0 | 0 | 0 | no | no | 0 | no | 1 | pile-up site | 0 | 1 | | |
| 8 | 3 | day 5 | *Cutibacterium acnes* | 5 | 5 | 0 | no | no | 4 | yes | 0 | | 0 | 1 | 5 | 1 |
| 8 | 3 | day 5 | *Chryseobacterium manosquense* | 1 | 1 | 0 | no | no | 1 | yes | 0 | | 0 | 1 | 1 | 1 |
| 8 | 3 | day 5 | *Corynebacterium tuberculostearicum* | 1 | 1 | 0 | no | no | 1 | yes | 0 | | 0 | 1 | 1 | 1 |
| 8 | 3 | day 5 | *Kocuria rhizophila* | 1 | 1 | 0 | no | no | 1 | yes | 0 | | 0 | 1 | 1 | 1 |
| 8 | 3 | day 5 | *Kytococcus sedentarius* | 1 | 0 | 1 | no | no | 1 | yes | 0 | | 0 | 1 | 1 | 1 |
| 8 | 3 | day 5 | *Staphylococcus capitis* | 1 | 1 | 0 | no | no | 1 | yes | 0 | | 0 | 1 | 1 | 1 |
| 8 | 3 | day 5 | *Fusicatenibacter saccharivorans* | 1 | 1 | 0 | no | no | 0 | no | 0 | | 0 | 1 | 1 | 1 |
| 8 | 3 | day 5 | *Neurospora crassa* | 1 | 1 | 0 | no | no | 0 | no | 1 | pile-up site | 0 | 1 | 1 | 1 |
| 8 | 3 | day 5 | *Streptococcus mitis* group | 1 | 1 | 0 | no | no | 0 | no | 0 | | 0 | 1 | 1 | 1 |
| 8 | 3 | day 5 | *Brucella pituitosa* | 0 | 0 | 0 | no | no | 0 | no | 3 | pile-up site | 0 | 1 | | |
| 8 | 3 | day 5 | *Paracoccus sanguinis* | 0 | 0 | 0 | no | no | 0 | no | 2 | pile-up site | 0 | 1 | | |
| 9 | 1 | day of surgery, before the operation | *Cutibacterium acnes* | 83 | 80 | 3 | no | no | 71 | yes | 0 | | no water control | 0 | 81 | 2 |
| 9 | 1 | day of surgery, before the operation | *Enterococcus faecalis* | 74 | 38 | 36 | yes | no | 66 | yes | 0 | | no water control | 0 | 73 | 2 |
| 9 | 1 | day of surgery, before the operation | *Methylobacterium fujisawaense* | 6 | 2 | 4 | no | no | 3 | yes | 0 | | no water control | 0 | 6 | 1 |
| 9 | 1 | day of surgery, before the operation | *Staphylococcus epidermidis* | 4 | 2 | 2 | no | no | 4 | yes | 0 | | no water control | 0 | 4 | 1 |
| 9 | 1 | day of surgery, before the operation | *Malassezia restricta* | 4 | 4 | 0 | no | no | 3 | yes | 0 | | no water control | 0 | 4 | 1 |
| 9 | 1 | day of surgery, before the operation | *Cutibacterium granulosum* | 3 | 3 | 0 | no | no | 3 | yes | 0 | | no water control | 0 | 3 | 1 |
| 9 | 1 | day of surgery, before the operation | *Cutibacterium namnetense* | 3 | 3 | 0 | no | no | 3 | yes | 0 | | no water control | 0 | 3 | 1 |
| 9 | 1 | day of surgery, before the operation | *Staphylococcus capitis* | 3 | 2 | 1 | no | no | 3 | yes | 0 | | no water control | 0 | 3 | 1 |
| 9 | 1 | day of surgery, before the operation | *Acinetobacter lwoffii* | 2 | 1 | 1 | no | no | 2 | yes | 0 | | no water control | 0 | 2 | 1 |
| 9 | 1 | day of surgery, before the operation | *Corynebacterium kefirresidentii* | 2 | 2 | 0 | no | no | 2 | yes | 0 | | no water control | 0 | 2 | 1 |
| 9 | 1 | day of surgery, before the operation | *Pseudomonas aeruginosa/paraeruginosa* | 2 | 0 | 2 | no | no | 2 | yes | 0 | | no water control | 0 | 2 | 1 |

| patient | sample | time relative to surgery | organism | reads | reads tube a | reads tube b | endocarditis pathogen | named in other microbiological finding | reads initial criteria | meets initial criteria | reads at excluded sites | excluded site | reads water controls same flow cell | water controls on these flow cells | genome segments with reads | most reads in one segment |
|---|---|---|---|---|---|---|---|---|---|---|---|---|---|---|---|---|
| 9 | 1 | day of surgery, before the operation | *Paracoccus marcusii* | 2 | 2 | 0 | no | no | 1 | yes | 0 | | no water control | 0 | 2 | 1 |
| 9 | 1 | day of surgery, before the operation | *Paracoccus yeei* | 2 | 1 | 1 | no | no | 1 | yes | 0 | | no water control | 0 | 2 | 1 |
| 9 | 1 | day of surgery, before the operation | *Acinetobacter schindleri* | 1 | 0 | 1 | no | no | 1 | yes | 0 | | no water control | 0 | 1 | 1 |
| 9 | 1 | day of surgery, before the operation | *Acinetobacter ursingii* | 1 | 1 | 0 | no | no | 1 | yes | 0 | | no water control | 0 | 1 | 1 |
| 9 | 1 | day of surgery, before the operation | *Burkholderia sola* | 1 | 0 | 1 | no | no | 1 | yes | 0 | | no water control | 0 | 1 | 1 |
| 9 | 1 | day of surgery, before the operation | *Caldimonas aquatica* | 1 | 1 | 0 | no | no | 1 | yes | 0 | | no water control | 0 | 1 | 1 |
| 9 | 1 | day of surgery, before the operation | *Corynebacterium axilliensis* | 1 | 1 | 0 | no | no | 1 | yes | 0 | | no water control | 0 | 1 | 1 |
| 9 | 1 | day of surgery, before the operation | *Corynebacterium singulare* | 1 | 1 | 0 | no | no | 1 | yes | 0 | | no water control | 0 | 1 | 1 |
| 9 | 1 | day of surgery, before the operation | *Corynebacterium ureicelerivorans* | 1 | 1 | 0 | no | no | 1 | yes | 0 | | no water control | 0 | 1 | 1 |
| 9 | 1 | day of surgery, before the operation | *Enterococcus bulliens* | 1 | 0 | 1 | no | no | 1 | yes | 0 | | no water control | 0 | 1 | 1 |
| 9 | 1 | day of surgery, before the operation | *Kocuria rhizophila* | 1 | 0 | 1 | no | no | 1 | yes | 0 | | no water control | 0 | 1 | 1 |
| 9 | 1 | day of surgery, before the operation | *Kytococcus sedentarius* | 1 | 1 | 0 | no | no | 1 | yes | 0 | | no water control | 0 | 1 | 1 |
| 9 | 1 | day of surgery, before the operation | *Methylobacterium radiodurans* | 1 | 1 | 0 | no | no | 1 | yes | 0 | | no water control | 0 | 1 | 1 |
| 9 | 1 | day of surgery, before the operation | *Pantoea agglomerans* | 1 | 1 | 0 | no | no | 1 | yes | 0 | | no water control | 0 | 1 | 1 |
| 9 | 1 | day of surgery, before the operation | *Peptoniphilus genitalis* | 1 | 1 | 0 | no | no | 1 | yes | 0 | | no water control | 0 | 1 | 1 |
| 9 | 1 | day of surgery, before the operation | *Streptococcus anginosus* group | 1 | 1 | 0 | no | no | 1 | yes | 0 | | no water control | 0 | 1 | 1 |
| 9 | 1 | day of surgery, before the operation | *Streptococcus salivarius* group | 1 | 0 | 1 | no | no | 1 | yes | 0 | | no water control | 0 | 1 | 1 |
| 9 | 1 | day of surgery, before the operation | *Tessaracoccus flavescens* | 1 | 1 | 0 | no | no | 1 | yes | 0 | | no water control | 0 | 1 | 1 |
| 9 | 1 | day of surgery, before the operation | *Burkholderia multivorans* | 1 | 1 | 0 | no | no | 0 | no | 0 | | no water control | 0 | 1 | 1 |
| 9 | 1 | day of surgery, before the operation | *Epilithonimonas vandammei* | 1 | 1 | 0 | no | no | 0 | no | 0 | | no water control | 0 | 1 | 1 |
| 9 | 1 | day of surgery, before the operation | *Massilia oculi* | 1 | 0 | 1 | no | no | 0 | no | 0 | | no water control | 0 | 1 | 1 |
| 9 | 1 | day of surgery, before the operation | *Micrococcus antarcticus* | 1 | 1 | 0 | no | no | 0 | no | 0 | | no water control | 0 | 1 | 1 |
| 9 | 1 | day of surgery, before the operation | *Micrococcus porci* | 1 | 1 | 0 | no | no | 0 | no | 0 | | no water control | 0 | 1 | 1 |
| 9 | 1 | day of surgery, before the operation | *Mycobacterium cajalii* | 1 | 1 | 0 | no | no | 0 | no | 0 | | no water control | 0 | 1 | 1 |
| 9 | 1 | day of surgery, before the operation | *Nocardioides euryhalodurans* | 1 | 1 | 0 | no | no | 0 | no | 0 | | no water control | 0 | 1 | 1 |
| 9 | 1 | day of surgery, before the operation | *Paracoccus zhejiangensis* | 1 | 1 | 0 | no | no | 0 | no | 0 | | no water control | 0 | 1 | 1 |
| 9 | 1 | day of surgery, before the operation | *Phytobacter ursingii* | 1 | 1 | 0 | no | no | 0 | no | 0 | | no water control | 0 | 1 | 1 |

| patient | sample | time relative to surgery | organism | reads | reads tube a | reads tube b | endocarditis pathogen | named in other microbiological finding | reads initial criteria | meets initial criteria | reads at excluded sites | excluded site | reads water controls same flow cell | water controls on these flow cells | genome segments with reads | most reads in one segment |
|---|---|---|---|---|---|---|---|---|---|---|---|---|---|---|---|---|
| 9 | 1 | day of surgery, before the operation | *Brucella pituitosa* | 0 | 0 | 0 | no | no | 0 | no | 2 | pile-up site | no water control | 0 | | |
| 9 | 1 | day of surgery, before the operation | *Pseudonocardia broussonetiae* | 0 | 0 | 0 | no | no | 0 | no | 1 | pile-up site | no water control | 0 | | |
| 9 | 2 | day 2 | *Cutibacterium acnes* | 7 | 3 | 4 | no | no | 6 | yes | 0 | | no water control | 0 | 7 | 1 |
| 9 | 2 | day 2 | *Enterococcus faecalis* | 1 | 0 | 1 | yes | no | 1 | yes | 0 | | no water control | 0 | 1 | 1 |
| 9 | 2 | day 2 | *Lelliottia amnigena* | 1 | 0 | 1 | no | no | 1 | yes | 0 | | no water control | 0 | 1 | 1 |
| 9 | 2 | day 2 | *Prevotella bivia* | 1 | 0 | 1 | no | no | 1 | yes | 0 | | no water control | 0 | 1 | 1 |
| 9 | 2 | day 2 | *Corynebacterium accolens* | 1 | 0 | 1 | no | no | 0 | no | 0 | | no water control | 0 | 1 | 1 |
| 9 | 2 | day 2 | *Cutibacterium namnetense* | 1 | 0 | 1 | no | no | 0 | no | 0 | | no water control | 0 | 1 | 1 |
| 9 | 2 | day 2 | *Paracoccus marcusii* | 1 | 0 | 1 | no | no | 0 | no | 0 | | no water control | 0 | 1 | 1 |
| 9 | 2 | day 2 | *Serinicoccus profundi* | 1 | 0 | 1 | no | no | 0 | no | 0 | | no water control | 0 | 1 | 1 |
| 9 | 2 | day 2 | *Brucella pituitosa* | 0 | 0 | 0 | no | no | 0 | no | 2 | pile-up site | no water control | 0 | | |
| 9 | 2 | day 2 | *Pseudonocardia broussonetiae* | 0 | 0 | 0 | no | no | 0 | no | 3 | pile-up site | no water control | 0 | | |
| 9 | 3 | day 4 | *Cutibacterium acnes* | 5 | 3 | 2 | no | no | 2 | yes | 0 | | no water control | 0 | 5 | 1 |
| 9 | 3 | day 4 | *Neurospora crassa* | 2 | 2 | 0 | no | no | 0 | no | 0 | | no water control | 0 | 1 | 2 |
| 9 | 3 | day 4 | *Alistipes onderdonkii* | 1 | 1 | 0 | no | no | 1 | yes | 0 | | no water control | 0 | 1 | 1 |
| 9 | 3 | day 4 | *Escherichia coli/Shigella* | 1 | 0 | 1 | no | no | 1 | yes | 0 | | no water control | 0 | 1 | 1 |
| 9 | 3 | day 4 | *Fusobacterium pseudoperiodonticum* | 1 | 0 | 1 | no | no | 1 | yes | 0 | | no water control | 0 | 1 | 1 |
| 9 | 3 | day 4 | *Cutibacterium granulosum* | 1 | 0 | 1 | no | no | 0 | no | 0 | | no water control | 0 | 1 | 1 |
| 9 | 3 | day 4 | *Staphylococcus petrasii* | 1 | 0 | 1 | no | no | 0 | no | 0 | | no water control | 0 | 1 | 1 |
| 9 | 3 | day 4 | *Brucella pituitosa* | 0 | 0 | 0 | no | no | 0 | no | 2 | pile-up site | no water control | 0 | | |
| 9 | 3 | day 4 | *Paracoccus sanguinis* | 0 | 0 | 0 | no | no | 0 | no | 1 | pile-up site | no water control | 0 | | |
| 9 | 3 | day 4 | *Pseudonocardia broussonetiae* | 0 | 0 | 0 | no | no | 0 | no | 1 | pile-up site | no water control | 0 | | |
| 10 | 1 | 1 day before surgery | *Enterococcus faecalis* | 2,261 | 1,097 | 1,164 | yes | no | 2,035 | yes | 0 | | 1 | 2 | 2,004 | 3 |
| 10 | 1 | 1 day before surgery | *Cutibacterium acnes* | 63 | 60 | 3 | no | no | 60 | yes | 0 | | 0 | 2 | 62 | 2 |
| 10 | 1 | 1 day before surgery | *Enterococcus avium* | 20 | 10 | 10 | no | no | 15 | yes | 0 | | 0 | 2 | 18 | 2 |
| 10 | 1 | 1 day before surgery | *Enterococcus devriesei* | 9 | 4 | 5 | no | no | 6 | yes | 0 | | 0 | 2 | 8 | 2 |
| 10 | 1 | 1 day before surgery | *Enterococcus faecium/lactis* | 7 | 1 | 6 | no | no | 5 | yes | 0 | | 0 | 2 | 7 | 1 |
| 10 | 1 | 1 day before surgery | *Enterococcus durans* | 3 | 2 | 1 | no | no | 3 | yes | 0 | | 0 | 2 | 3 | 1 |
| 10 | 1 | 1 day before surgery | *Enterococcus gilvus* | 3 | 1 | 2 | no | no | 3 | yes | 0 | | 0 | 2 | 3 | 1 |
| 10 | 1 | 1 day before surgery | *Malassezia restricta* | 3 | 3 | 0 | no | no | 3 | yes | 0 | | 0 | 2 | 3 | 1 |
| 10 | 1 | 1 day before surgery | *Enterococcus gallinarum* | 3 | 1 | 2 | no | no | 2 | yes | 0 | | 0 | 2 | 2 | 2 |
| 10 | 1 | 1 day before surgery | *Achromobacter xylosoxidans* | 1 | 1 | 0 | no | no | 1 | yes | 0 | | 0 | 2 | 1 | 1 |
| 10 | 1 | 1 day before surgery | *Acinetobacter baumannii* complex | 1 | 0 | 1 | no | no | 1 | yes | 0 | | 0 | 2 | 1 | 1 |
| 10 | 1 | 1 day before surgery | *Acinetobacter johnsonii* | 1 | 1 | 0 | no | no | 1 | yes | 0 | | 0 | 2 | 1 | 1 |
| 10 | 1 | 1 day before surgery | *Corynebacterium afermentans* | 1 | 0 | 1 | no | no | 1 | yes | 0 | | 0 | 2 | 1 | 1 |
| 10 | 1 | 1 day before surgery | *Corynebacterium kefirresidentii* | 1 | 0 | 1 | no | no | 1 | yes | 0 | | 0 | 2 | 1 | 1 |
| 10 | 1 | 1 day before surgery | *Cutibacterium modestum* | 1 | 1 | 0 | no | no | 1 | yes | 0 | | 0 | 2 | 1 | 1 |
| 10 | 1 | 1 day before surgery | *Enterococcus dispar* | 1 | 0 | 1 | no | no | 1 | yes | 0 | | 0 | 2 | 1 | 1 |
| 10 | 1 | 1 day before surgery | *Enterococcus rotai* | 1 | 1 | 0 | no | no | 1 | yes | 0 | | 0 | 2 | 1 | 1 |
| 10 | 1 | 1 day before surgery | *Micrococcus terreus* | 1 | 1 | 0 | no | no | 1 | yes | 0 | | 0 | 2 | 1 | 1 |
| 10 | 1 | 1 day before surgery | *Pneumocystis jirovecii* | 1 | 0 | 1 | no | no | 1 | yes | 0 | | 0 | 2 | 1 | 1 |
| 10 | 1 | 1 day before surgery | *Staphylococcus capitis* | 1 | 1 | 0 | no | no | 1 | yes | 0 | | 0 | 2 | 1 | 1 |
| 10 | 1 | 1 day before surgery | *Corynebacterium tuberculostearicum* | 1 | 1 | 0 | no | no | 0 | no | 0 | | 0 | 2 | 1 | 1 |
| 10 | 1 | 1 day before surgery | *Cutibacterium namnetense* | 1 | 1 | 0 | no | no | 0 | no | 0 | | 0 | 2 | 1 | 1 |
| 10 | 1 | 1 day before surgery | *Dermacoccus nishinomiyaensis* | 1 | 1 | 0 | no | no | 0 | no | 0 | | 0 | 2 | 1 | 1 |
| 10 | 1 | 1 day before surgery | *Janibacter hoylei* | 1 | 1 | 0 | no | no | 0 | no | 0 | | 0 | 2 | 1 | 1 |
| 10 | 1 | 1 day before surgery | *Lawsonella clevelandensis* | 1 | 1 | 0 | no | no | 0 | no | 0 | | 0 | 2 | 1 | 1 |
| 10 | 1 | 1 day before surgery | *Microbacterium oleivorans* | 1 | 1 | 0 | no | no | 0 | no | 0 | | 0 | 2 | 1 | 1 |
| 10 | 1 | 1 day before surgery | *Pseudomonas nicosulfuronedens* | 1 | 0 | 1 | no | no | 0 | no | 0 | | 0 | 2 | 1 | 1 |
| 10 | 1 | 1 day before surgery | *Brucella pituitosa* | 0 | 0 | 0 | no | no | 0 | no | 8 | pile-up site | 0 | 2 | | |
| 10 | 1 | 1 day before surgery | *Pseudonocardia broussonetiae* | 0 | 0 | 0 | no | no | 0 | no | 4 | pile-up site | 0 | 2 | | |

| patient | sample | time relative to surgery | organism | reads | reads tube a | reads tube b | endocarditis pathogen | named in other microbiological finding | reads initial criteria | meets initial criteria | reads at excluded sites | excluded site | reads water controls same flow cell | water controls on these flow cells | genome segments with reads | most reads in one segment |
|---|---|---|---|---|---|---|---|---|---|---|---|---|---|---|---|---|
| 10 | 2 | day 2 | *Enterococcus faecalis* | 158 | 63 | 95 | yes | no | 134 | yes | 0 | | 1 | 2 | 157 | 2 |
| 10 | 2 | day 2 | *Enterococcus avium* | 3 | 0 | 3 | no | no | 1 | yes | 0 | | 0 | 2 | 3 | 1 |
| 10 | 2 | day 2 | *Alistipes onderdonkii* | 2 | 1 | 1 | no | no | 2 | yes | 0 | | 0 | 2 | 2 | 1 |
| 10 | 2 | day 2 | *Cutibacterium acnes* | 2 | 1 | 1 | no | no | 2 | yes | 0 | | 0 | 2 | 2 | 1 |
| 10 | 2 | day 2 | *Enterococcus thailandicus* | 1 | 0 | 1 | no | no | 1 | yes | 0 | | 0 | 2 | 1 | 1 |
| 10 | 2 | day 2 | *Kocuria palustris* | 1 | 1 | 0 | no | no | 1 | yes | 0 | | 0 | 2 | 1 | 1 |
| 10 | 2 | day 2 | *Phocaeicola dorei* | 1 | 0 | 1 | no | no | 1 | yes | 0 | | 0 | 2 | 1 | 1 |
| 10 | 2 | day 2 | *Phocaeicola vulgatus* | 1 | 0 | 1 | no | no | 1 | yes | 0 | | 0 | 2 | 1 | 1 |
| 10 | 2 | day 2 | Human betaherpesvirus 6A | 1 | 1 | 0 | no | no | 1 | yes | 0 | | 0 | 2 | 1 | 1 |
| 10 | 2 | day 2 | *Klebsiella electrica* | 1 | 0 | 1 | no | no | 0 | no | 0 | | 0 | 2 | 1 | 1 |
| 10 | 2 | day 2 | *Methylobacterium fujisawaense* | 1 | 0 | 1 | no | no | 0 | no | 0 | | 0 | 2 | 1 | 1 |
| 10 | 2 | day 2 | *Roseiflexus castenholzii* | 1 | 0 | 1 | no | no | 0 | no | 0 | | 0 | 2 | 1 | 1 |
| 10 | 2 | day 2 | *Xanthomonas campestris* | 1 | 1 | 0 | no | no | 0 | no | 0 | | 0 | 2 | 1 | 1 |
| 10 | 2 | day 2 | *Aspergillus fumigatus* | 0 | 0 | 0 | no | no | 0 | no | 1 | pile-up site | 0 | 2 | | |
| 10 | 2 | day 2 | *Brucella pituitosa* | 0 | 0 | 0 | no | no | 0 | no | 7 | pile-up site | 0 | 2 | | |
| 10 | 2 | day 2 | *Ligilactobacillus ruminis* | 0 | 0 | 0 | no | no | 0 | no | 1 | pile-up site | 0 | 2 | | |
| 10 | 2 | day 2 | *Paenalicyclobacillus mengziensis* | 0 | 0 | 0 | no | no | 0 | no | 1 | pile-up site | 0 | 2 | | |
| 10 | 2 | day 2 | *Pseudonocardia broussonetiae* | 0 | 0 | 0 | no | no | 0 | no | 4 | pile-up site | 0 | 2 | | |
| 10 | 3 | day 5 | *Enterococcus faecalis* | 264 | 110 | 154 | yes | no | 237 | yes | 0 | | 1 | 2 | 259 | 3 |
| 10 | 3 | day 5 | *Enterococcus devriesei* | 3 | 1 | 2 | no | no | 3 | yes | 0 | | 0 | 2 | 3 | 1 |
| 10 | 3 | day 5 | *Cutibacterium acnes* | 2 | 1 | 1 | no | no | 1 | yes | 0 | | 0 | 2 | 2 | 1 |
| 10 | 3 | day 5 | *Acinetobacter lwoffii* | 1 | 1 | 0 | no | no | 1 | yes | 0 | | 0 | 2 | 1 | 1 |
| 10 | 3 | day 5 | *Enterobacter cloacae* complex | 1 | 1 | 0 | no | no | 1 | yes | 0 | | 0 | 2 | 1 | 1 |
| 10 | 3 | day 5 | *Enterococcus raffinosus* | 1 | 0 | 1 | no | no | 1 | yes | 0 | | 0 | 2 | 1 | 1 |
| 10 | 3 | day 5 | *Methylobacterium fujisawaense* | 1 | 1 | 0 | no | no | 1 | yes | 0 | | 0 | 2 | 1 | 1 |
| 10 | 3 | day 5 | *Corynebacterium hesseae* | 1 | 0 | 1 | no | no | 0 | no | 0 | | 0 | 2 | 1 | 1 |
| 10 | 3 | day 5 | *Enterococcus avium* | 1 | 0 | 1 | no | no | 0 | no | 0 | | 0 | 2 | 1 | 1 |
| 10 | 3 | day 5 | Human betaherpesvirus 6A | 1 | 0 | 1 | no | no | 0 | no | 0 | | 0 | 2 | 1 | 1 |
| 10 | 3 | day 5 | *Brucella pituitosa* | 0 | 0 | 0 | no | no | 1 | yes | 6 | pile-up site | 0 | 2 | | |
| 10 | 3 | day 5 | *Pseudonocardia broussonetiae* | 0 | 0 | 0 | no | no | 0 | no | 2 | pile-up site | 0 | 2 | | |

### Table S4. Definition of variables in Supplementary Table S3.

| Column | Meaning |
|---|---|
| patient | patient as in Table 2 |
| sample | number of the blood draw for this patient |
| time relative to surgery | time of the draw relative to valve surgery, worded as in Table 3; the day of surgery is day 0 |
| organism | species or species group of the genome collection |
| reads | counted reads, both blood collection tubes together (the count used in the main text) |
| reads tube a, reads tube b | counted reads per blood collection tube; "not sequenced" if that tube of the draw was not sequenced |
| endocarditis pathogen | yes = the pathogen of the endocarditis identified by conventional microbiology |
| named in other microbiological finding | yes = named in another microbiological finding of the same patient |
| reads initial criteria | reads assigned under the initial criteria (finalised on 16 November 2026) alone (read assignment only) |
| meets initial criteria | yes = at least one read assigned under the initial criteria. This is the read-assignment step only; no further reporting rule was applied. Reads at the kit barcode site can meet these criteria and are still not counted. |
| reads at excluded sites | reads at one or more of the four named sites (a read over the kit barcode also lies in a pile-up window and is counted once) |
| excluded site | which of the four sites |
| reads water controls same flow cell | counted reads of the same organism in the water controls on the same flow cell(s); "no water control" if none ran there |

| Column | Meaning |
| --- | --- |
| water controls on these flow cells | number of water-control libraries on these flow cells; for patient 10 this is 2, the same water control on each of the two flow cells |
| genome segments with reads | each genome was divided into segments of 1,000 bases; number of segments with at least one counted read, counted in each library of the draw and added (a draw has two libraries, in patient 10 four); empty where no read was counted |
| most reads in one segment | largest number of counted reads in a single segment of one library of the draw; empty where no read was counted |

**Table S5. 16S rRNA gene sequencing of excised valves from six patients with infective endocarditis and five non-infected controls.**

| Valve | Reads, total | Reads after filtering | Most abundant species, reads | *Streptococcus*, reads | *Klebsiella*, reads | *Enterococcus*, reads |
| --- | --- | --- | --- | --- | --- | --- |
| Patient 1 | 63,454 | 31,875 | *S. lutetiensis*, 31,846 | 31,846 | 21 | – |
| Patient 2 | 68,624 | 49,157 | *S. dysgalactiae*, 49,099 | 49,099 | 53 | – |
| Patient 3 | 62,565 | 32,572 | *K. pneumoniae*, 14,730 | 54 | 31,162 | – |
| Patient 4 | 62,519 | 31,676 | *S. pneumoniae*, 17,562 | 17,569 | 10,918 | – |
| Patient 5 | 65,909 | 34,271 | *S. salivarius*, 33,023 | 33,023 | – | – |
| Patient 7 | 64,938 | 41,264 | *S. gordonii*, 39,608 | 39,608 | 1,526 | – |
| Control 1 | 65,745 | 18,098 | *K. pneumoniae*, 7,773 | – | 15,558 | – |
| Control 2 | 23,739 | 12,184 | *Pelomonas aquatica*, 1,855 | – | – | – |
| Control 3 | 78,958 | 34,771 | *K. pneumoniae*, 12,627 | 20 | 25,942 | – |
| Control 4 | 65,523 | 47,029 | *Escherichia coli*, 8,846 | – | – | – |
| Control 5 | 63,659 | 27,882 | *K. pneumoniae*, 10,852 | 18 | 21,959 | – |

Read counts are given as in the report of the 16S analysis pipeline. *Klebsiella* reads were assigned only to *K. pneumoniae*, *K. quasipneumoniae* and *K. variicola*. –, not detected.

**Table S6. Summary of fragmentomic characteristics of host-derived, pathogen-derived, commensal-derived and mock cfDNA.**

| Parameter | Host cfDNA | Pathogen-derived mcfDNA | *C. acnes* DNA | Mock cfDNA |
| --- | --- | --- | --- | --- |
| Number of reads | 206,340,002 | 2,923 | 205 | 382,356 |
| Median fragment length (bp) | 163 | 122 | 173 | 196 |
| Analysable fragment ends | 315,552,144 | 5,020 | 319 | 372,007 |
| Terminal CC frequency (%) | 14.4 | 8.4 | 8.5 | 1.3 |
| Internal CC frequency (%) | 5.0 | 3.8 | 8.5 | 6.1 |
| CC enrichment ratio | 2.86 | 2.20 | 1.00 | 0.21 |
| 95% CI | Not reported | 2.00–2.41 | 0.70–1.43 | 0.21–0.22 |

**Table S7. Taxonomic species groups used for microbial read assignment.** Species that routine identification does not separate reliably, or whose genomes matched the same reads equally well, were counted together as a species group (63 species in 15 groups). Organisms in Table S3 are named by these groups; species of the genome collection that are not listed here were counted on their own. Basis: taxonomy, published species complex or group that routine identification does not split reliably; ties, reads with a mapping quality below 20 whose best alignments (within ten alignment-score points of the best) fell on these species. Labels and assembly accessions as in Supplementary Dataset 1.

| species group | species | label in Supplementary Dataset 1 | assembly accession | basis |
| --- | --- | --- | --- | --- |
| *Escherichia coli/Shigella* | *Escherichia coli* | Escherichia_coli | GCF_000005845.2 | taxonomy, ties |
| *Escherichia coli/Shigella* | *Shigella boydii* | Shigella_boydii | GCF_002290485.1 | taxonomy, ties |
| *Escherichia coli/Shigella* | *Shigella dysenteriae* | Shigella_dysenteriae | GCF_022354085.1 | taxonomy, ties |
| *Escherichia coli/Shigella* | *Shigella flexneri* | Shigella_flexneri | GCF_000006925.2 | taxonomy, ties |
| *Escherichia coli/Shigella* | *Shigella sonnei* | Shigella_sonnei | GCF_002950395.1 | taxonomy, ties |
| *Klebsiella pneumoniae* complex | *Klebsiella pneumoniae* | Klebsiella_pneumoniae | GCF_000240185.1 | taxonomy, ties |
| *Klebsiella pneumoniae* complex | *Klebsiella quasipneumoniae* | Klebsiella_quasipneumoniae | GCF_020099175.1 | taxonomy, ties |
| *Klebsiella pneumoniae* complex | *Klebsiella variicola* | Klebsiella_variicola | GCF_020525545.1 | taxonomy, ties |
| *Klebsiella pneumoniae* complex | *Klebsiella quasivariicola* | Klebsiella_quasivariicola | GCF_020525665.1 | taxonomy, ties |
| *Klebsiella pneumoniae* complex | *Klebsiella africana* | Klebsiella_africana | GCF_020526085.1 | taxonomy, ties |
| *Klebsiella oxytoca* complex | *Klebsiella oxytoca* | Klebsiella_oxytoca | GCF_900636985.1 | taxonomy |
| *Klebsiella oxytoca* complex | *Klebsiella michiganensis* | Klebsiella_michiganensis | GCF_015139575.1 | taxonomy |
| *Klebsiella oxytoca* complex | *Klebsiella grimontii* | Klebsiella_grimontii | GCF_042137965.1 | taxonomy |
| *Klebsiella oxytoca* complex | *Klebsiella pasteurii* | Klebsiella_pasteurii | GCF_018139045.1 | taxonomy |
| *Klebsiella oxytoca* complex | *Klebsiella huaxiensis* | Klebsiella_huaxiensis | GCF_003261575.2 | taxonomy |
| *Enterobacter cloacae* complex | *Enterobacter cloacae* | Enterobacter_cloacae | GCF_905331265.2 | taxonomy |
| *Enterobacter cloacae* complex | *Enterobacter hormaechei* | Enterobacter_hormaechei | GCF_019048245.1 | taxonomy |
| *Enterobacter cloacae* complex | *Enterobacter asburiae* | Enterobacter_asburiae | GCF_007035805.1 | taxonomy |
| *Enterobacter cloacae* complex | *Enterobacter kobei* | Enterobacter_kobei | GCF_023023125.1 | taxonomy |
| *Enterobacter cloacae* complex | *Enterobacter roggenkampii* | Enterobacter_roggenkampii | GCF_001729805.1 | taxonomy |
| *Enterobacter cloacae* complex | *Enterobacter bugandensis* | Enterobacter_bugandensis | GCF_900324475.1 | taxonomy |
| *Enterobacter cloacae* complex | *Enterobacter mori* | Enterobacter_mori | GCF_022014715.1 | taxonomy |
| *Enterobacter cloacae* complex | *Enterobacter chuandaensis* | Enterobacter_chuandaensis | GCF_039718975.1 | taxonomy |
| *Enterobacter cloacae* complex | *Enterobacter sichuanensis* | Enterobacter_sichuanensis | GCF_009036245.1 | taxonomy |
| *Enterobacter cloacae* complex | *Enterobacter wuhouensis* | Enterobacter_wuhouensis | GCF_035835995.1 | taxonomy |
| *Acinetobacter baumannii* complex | *Acinetobacter baumannii* | Acinetobacter_baumannii | GCF_009035845.1 | taxonomy |
| *Acinetobacter baumannii* complex | *Acinetobacter calcoaceticus* | Acinetobacter_calcoaceticus | GCF_900444805.1 | taxonomy |
| *Acinetobacter baumannii* complex | *Acinetobacter nosocomialis* | Acinetobacter_nosocomialis | GCF_041021905.1 | taxonomy |
| *Acinetobacter baumannii* complex | *Acinetobacter pittii* | Acinetobacter_pittii | GCF_000191145.1 | taxonomy |
| *Streptococcus mitis* group | *Streptococcus mitis* | Streptococcus_mitis | GCF_018603625.2 | taxonomy |
| *Streptococcus mitis* group | *Streptococcus oralis* | Streptococcus_oralis | GCF_900637025.1 | taxonomy |
| *Streptococcus mitis* group | *Streptococcus pseudopneumoniae* | Streptococcus_pseudopneumoniae | GCF_000221985.1 | taxonomy |
| *Streptococcus mitis* group | *Streptococcus pneumoniae* | Streptococcus_pneumoniae | GCF_001457635.1 | taxonomy |
| *Streptococcus anginosus* group | *Streptococcus anginosus* | Streptococcus_anginosus | GCF_900636475.1 | taxonomy |

| **species group** | **species** | **label in Supplementary Dataset 1** | **assembly accession** | **basis** |
|---|---|---|---|---|
| *Streptococcus anginosus* group | *Streptococcus constellatus* | Streptococcus_constellatus | GCF_016725005.1 | taxonomy |
| *Streptococcus anginosus* group | *Streptococcus intermedius* | Streptococcus_intermedius | GCF_900475975.1 | taxonomy |
| *Streptococcus bovis/equinus* complex | *Streptococcus gallolyticus* | Streptococcus_gallolyticus | GCF_013267695.1 | taxonomy |
| *Streptococcus bovis/equinus* complex | *Streptococcus equinus* | Streptococcus_equinus | GCF_049393805.1 | taxonomy |
| *Streptococcus bovis/equinus* complex | *Streptococcus infantarius* | Streptococcus_infantarius | GCF_016127275.1 | taxonomy |
| *Streptococcus bovis/equinus* complex | *Streptococcus lutetiensis* | Streptococcus_lutetiensis | GCF_900475675.1 | taxonomy |
| *Streptococcus salivarius* group | *Streptococcus salivarius* | Streptococcus_salivarius | GCF_000253315.1 | taxonomy |
| *Streptococcus salivarius* group | *Streptococcus thermophilus* | Streptococcus_thermophilus | GCF_903886475.1 | taxonomy |
| *Staphylococcus aureus* complex | *Staphylococcus aureus* | Staphylococcus_aureus | GCF_000013425.1 | taxonomy, ties |
| *Staphylococcus aureus* complex | *Staphylococcus argenteus* | Staphylococcus_argenteus | GCF_000236925.1 | taxonomy, ties |
| *Staphylococcus aureus* complex | *Staphylococcus schweitzeri* | Staphylococcus_schweitzeri | GCF_900636685.1 | taxonomy, ties |
| *Staphylococcus intermedius* group | *Staphylococcus pseudintermedius* | Staphylococcus_pseudintermedius | GCF_034042775.1 | taxonomy |
| *Staphylococcus intermedius* group | *Staphylococcus delphini* | Staphylococcus_delphini | GCF_025558825.1 | taxonomy |
| *Enterococcus faecium/lactis* | *Enterococcus faecium* | Enterococcus_faecium | GCF_009734005.1 | taxonomy, ties |
| *Enterococcus faecium/lactis* | *Enterococcus lactis* | Enterococcus_lactis | GCF_019343125.1 | taxonomy, ties |
| *Bacillus cereus* group | *Bacillus cereus* | Bacillus_cereus | GCF_006094295.1 | taxonomy |
| *Bacillus cereus* group | *Bacillus thuringiensis* | Bacillus_thuringiensis | GCF_000161615.1 | taxonomy |
| *Pseudomonas aeruginosa/paraeruginosa* | *Pseudomonas aeruginosa* | Pseudomonas_aeruginosa | GCF_000006765.1 | taxonomy, ties |
| *Pseudomonas aeruginosa/paraeruginosa* | *Pseudomonas paraeruginosa* | Pseudomonas_paraeruginosa | GCF_003025345.2 | taxonomy, ties |
| *Geobacillus* (including the mock-cfDNA strain) | *Geobacillus stearothermophilus* | Geobacillus_stearothermophilus | GCF_030369615.1 | ties |
| *Geobacillus* (including the mock-cfDNA strain) | *Geobacillus* genomosp. 3 | Geobacillus_genomosp._3 | GCF_000445995.2 | ties |
| *Geobacillus* (including the mock-cfDNA strain) | *Geobacillus kaustophilus* | Geobacillus_kaustophilus | GCF_000009785.1 | ties |
| *Geobacillus* (including the mock-cfDNA strain) | *Geobacillus lituanicus* | Geobacillus_lituanicus | GCF_060514525.1 | ties |
| *Geobacillus* (including the mock-cfDNA strain) | *Geobacillus proteiniphilus* | Geobacillus_proteiniphilus | GCF_001908025.1 | ties |
| *Geobacillus* (including the mock-cfDNA strain) | *Geobacillus subterraneus* | Geobacillus_subterraneus | GCF_001618685.1 | ties |
| *Geobacillus* (including the mock-cfDNA strain) | *Geobacillus thermocatenulatus* | Geobacillus_thermocatenulatus | GCF_002217655.1 | ties |
| *Geobacillus* (including the mock-cfDNA strain) | *Geobacillus thermodenitrificans* | Geobacillus_thermodenitrificans | GCF_002072065.1 | ties |
| *Geobacillus* (including the mock-cfDNA strain) | *Geobacillus thermoleovorans* | Geobacillus_thermoleovorans | GCF_001610955.1 | ties |
| *Geobacillus* (including the mock-cfDNA strain) | *Geobacillus zalihae* | Geobacillus_zalihae | GCF_030414215.1 | ties |

**Table S8. Genomic regions excluded due to recurrent alignment artefacts.** Four sites with recurrent artefacts were excluded: the *Geobacillus* and *Parageobacillus* genomes other than the mock-cfDNA strain, a phage sequence identical to a sequencing barcode, 383 windows in which reads piled up across libraries of our group and a tandem repeat in human herpesvirus 6A. Reads at these sites are listed in Table S3 but not counted. The 13 *Geobacillus* and *Parageobacillus* genomes other than the genome of the mock-cfDNA strain were each excluded as a whole, with all reads whose primary alignment lies on one of them. The kit barcode site is a sequence identical to a sequencing barcode at positions 50,546 to 50,585 of the genome entry of *Klebsiella* phage KPP2018 (NC_110934.1); reads whose primary alignment overlaps positions 50,540 to 50,591 were assigned to it. The pile-up sites are 383 windows of up to 500 bases on 68 genomes, in which reads piled up across libraries of our group. A read was assigned to a window if the first aligned position of its primary alignment lies within it. The repeat is a tandem repeat at positions 131,400 to 132,350 of the genome entry of human herpesvirus 6A (NC_001664.4); reads whose primary alignment overlaps this interval were assigned to it. Positions are 1-based and inclusive, on the sequences of the genome collection (Supplementary Dataset 1); for the 13 genomes, the accession is the assembly accession.

| excluded site | genome label | accession | start | end | extent |
| --- | --- | --- | --- | --- | --- |
| kit barcode site | Virus_TequintavirusKPP2018 | NC_110934.1 | 50546 | 50585 | |
| pile-up site | Actinomyces_massiliensis | NZ_JH711483.1 | 242001 | 242500 | |
| pile-up site | Aeribacillus_pallidus | NZ_JBCNBW010000043.1 | 1 | 500 | |
| pile-up site | Alternaria_dauci | NC_091278.1 | 874501 | 875000 | |
| pile-up site | Alternaria_dauci | NC_091278.1 | 2137501 | 2138000 | |
| pile-up site | Anoxybacillus_dikiliensis | NZ_CP187112.1 | 365501 | 366000 | |
| pile-up site | Anoxybacillus_dikiliensis | NZ_CP187112.1 | 366001 | 366500 | |
| pile-up site | Anoxybacillus_dikiliensis | NZ_CP187112.1 | 2072001 | 2072500 | |
| pile-up site | Anoxybacillus_gonensis | NZ_CP012152.1 | 2004501 | 2005000 | |
| pile-up site | Aspergillus_fumigatus | NC_007194.1 | 174001 | 174500 | |
| pile-up site | Aspergillus_fumigatus | NC_007194.1 | 684001 | 684500 | |
| pile-up site | Aspergillus_fumigatus | NC_007194.1 | 1062501 | 1063000 | |
| pile-up site | Aspergillus_fumigatus | NC_007194.1 | 1704501 | 1705000 | |
| pile-up site | Aspergillus_fumigatus | NC_007194.1 | 3870001 | 3870500 | |
| pile-up site | Aspergillus_fumigatus | NC_007194.1 | 3886001 | 3886500 | |
| pile-up site | Aspergillus_fumigatus | NC_007195.1 | 384501 | 385000 | |
| pile-up site | Aspergillus_fumigatus | NC_007195.1 | 1680001 | 1680500 | |
| pile-up site | Aspergillus_fumigatus | NC_007195.1 | 2864001 | 2864500 | |
| pile-up site | Aspergillus_fumigatus | NC_007195.1 | 2871501 | 2872000 | |
| pile-up site | Aspergillus_fumigatus | NC_007195.1 | 2958501 | 2959000 | |
| pile-up site | Aspergillus_fumigatus | NC_007196.1 | 1937501 | 1938000 | |
| pile-up site | Aspergillus_fumigatus | NC_007196.1 | 2007001 | 2007500 | |
| pile-up site | Aspergillus_fumigatus | NC_007196.1 | 2228001 | 2228500 | |
| pile-up site | Aspergillus_fumigatus | NC_007197.1 | 1534501 | 1535000 | |
| pile-up site | Aspergillus_fumigatus | NC_007197.1 | 2424001 | 2424500 | |
| pile-up site | Aspergillus_fumigatus | NC_007197.1 | 2490501 | 2491000 | |
| pile-up site | Aspergillus_fumigatus | NC_007197.1 | 2615501 | 2616000 | |
| pile-up site | Aspergillus_fumigatus | NC_007197.1 | 2827501 | 2828000 | |
| pile-up site | Aspergillus_fumigatus | NC_007198.1 | 1055501 | 1056000 | |
| pile-up site | Aspergillus_fumigatus | NC_007198.1 | 2547001 | 2547500 | |
| pile-up site | Aspergillus_fumigatus | NC_007198.1 | 2636001 | 2636500 | |
| pile-up site | Aspergillus_fumigatus | NC_007199.1 | 1393501 | 1394000 | |
| pile-up site | Aspergillus_fumigatus | NC_007199.1 | 2053501 | 2054000 | |
| pile-up site | Aspergillus_fumigatus | NC_007199.1 | 3437501 | 3438000 | |
| pile-up site | Aspergillus_fumigatus | NC_007200.1 | 47501 | 48000 | |
| pile-up site | Aspergillus_fumigatus | NC_007200.1 | 785001 | 785500 | |
| pile-up site | Aspergillus_fumigatus | NC_007200.1 | 1423001 | 1423500 | |
| pile-up site | Aspergillus_puulaauensis | NC_054859.1 | 405001 | 405500 | |
| pile-up site | Aspergillus_puulaauensis | NC_054859.1 | 1091501 | 1092000 | |
| pile-up site | Aspergillus_puulaauensis | NC_054860.1 | 1441501 | 1442000 | |
| pile-up site | Aspergillus_puulaauensis | NC_054863.1 | 1246501 | 1247000 | |
| pile-up site | Brachybacterium_alimentarium | NZ_NRGS01000004.1 | 215001 | 215500 | |
| pile-up site | Brachybacterium_paraconglomeratum | NZ_ML133854.1 | 146001 | 146500 | |
| pile-up site | Brachybacterium_paraconglomeratum | NZ_ML133859.1 | 79501 | 80000 | |
| pile-up site | Brevibacterium_luteolum | NZ_JALXPM010000067.1 | 11501 | 11733 | |
| pile-up site | Brevundimonas_aurantiaca | NZ_CAJGVD010000001.1 | 1823501 | 1824000 | |
| pile-up site | Brevundimonas_aurantiaca | NZ_CAJGVD010000001.1 | 1824001 | 1824500 | |
| pile-up site | Brucella_pituitosa | NZ_OZ264093.1 | 1213501 | 1214000 | |
| pile-up site | Brucella_pituitosa | NZ_OZ264093.1 | 1214001 | 1214500 | |
| pile-up site | Burkholderia_lata | NC_007510.1 | 161501 | 162000 | |
| pile-up site | Burkholderia_lata | NC_007510.1 | 162001 | 162500 | |
| pile-up site | Burkholderia_multivorans | NZ_CP143552.1 | 2734501 | 2735000 | |
| pile-up site | Caldalkalibacillus_thermarum | NZ_CP082237.1 | 2033001 | 2033500 | |
| pile-up site | Caldibacillus_thermoamylovorans | NZ_CP023704.1 | 3583001 | 3583500 | |
| pile-up site | Candida_albicans | NC_032089.1 | 302501 | 303000 | |
| pile-up site | Candida_albicans | NC_032089.1 | 1968501 | 1969000 | |
| pile-up site | Candida_albicans | NC_032089.1 | 2896001 | 2896500 | |

| **excluded site** | **genome label** | **accession** | **start** | **end** | **extent** |
| --- | --- | --- | --- | --- | --- |
| pile-up site | Candida_albicans | NC_032093.1 | 891001 | 891500 | |
| pile-up site | Candida_albicans | NC_032094.1 | 481001 | 481500 | |
| pile-up site | Candida_albicans | NC_032096.1 | 1134501 | 1135000 | |
| pile-up site | Candida_albicans | NC_032096.1 | 2028501 | 2029000 | |
| pile-up site | Candida_parapsilosis | NW_023503277.1 | 157001 | 157500 | |
| pile-up site | Candida_parapsilosis | NW_023503277.1 | 482001 | 482500 | |
| pile-up site | Candida_parapsilosis | NW_023503278.1 | 952001 | 952500 | |
| pile-up site | Candida_parapsilosis | NW_023503278.1 | 1200501 | 1201000 | |
| pile-up site | Candida_parapsilosis | NW_023503278.1 | 1406501 | 1407000 | |
| pile-up site | Candida_parapsilosis | NW_023503278.1 | 2037501 | 2038000 | |
| pile-up site | Candida_parapsilosis | NW_023503279.1 | 482501 | 483000 | |
| pile-up site | Candida_parapsilosis | NW_023503279.1 | 961001 | 961500 | |
| pile-up site | Candida_parapsilosis | NW_023503280.1 | 1030001 | 1030500 | |
| pile-up site | Candida_parapsilosis | NW_023503280.1 | 1429501 | 1430000 | |
| pile-up site | Candida_parapsilosis | NW_023503280.1 | 1914501 | 1915000 | |
| pile-up site | Candida_parapsilosis | NW_023503281.1 | 2190501 | 2191000 | |
| pile-up site | Candida_parapsilosis | NW_023503281.1 | 2269501 | 2270000 | |
| pile-up site | Candida_parapsilosis | NW_023503282.1 | 320001 | 320500 | |
| pile-up site | Candida_parapsilosis | NW_023503282.1 | 516501 | 517000 | |
| pile-up site | Candida_parapsilosis | NW_023503282.1 | 538501 | 539000 | |
| pile-up site | Candida_parapsilosis | NW_023503283.1 | 1601501 | 1602000 | |
| pile-up site | Candida_parapsilosis | NW_023503283.1 | 1643501 | 1644000 | |
| pile-up site | Candida_tropicalis | NW_003020038.1 | 856501 | 857000 | |
| pile-up site | Candida_tropicalis | NW_003020038.1 | 902501 | 903000 | |
| pile-up site | Candida_tropicalis | NW_003020038.1 | 1266001 | 1266500 | |
| pile-up site | Candida_tropicalis | NW_003020038.1 | 1493001 | 1493500 | |
| pile-up site | Candida_tropicalis | NW_003020041.1 | 9001 | 9500 | |
| pile-up site | Candida_tropicalis | NW_003020049.1 | 822001 | 822500 | |
| pile-up site | Candida_tropicalis | NW_003020049.1 | 1416501 | 1417000 | |
| pile-up site | Candida_tropicalis | NW_003020055.1 | 69001 | 69500 | |
| pile-up site | Candida_tropicalis | NW_003020055.1 | 135001 | 135500 | |
| pile-up site | Candida_tropicalis | NW_003020055.1 | 168001 | 168500 | |
| pile-up site | Candida_tropicalis | NW_003020055.1 | 207501 | 208000 | |
| pile-up site | Candida_tropicalis | NW_003020055.1 | 2191501 | 2192000 | |
| pile-up site | Candida_tropicalis | NW_003020056.1 | 141001 | 141500 | |
| pile-up site | Candida_tropicalis | NW_003020056.1 | 1236001 | 1236500 | |
| pile-up site | Candida_tropicalis | NW_003020056.1 | 1489501 | 1490000 | |
| pile-up site | Candida_tropicalis | NW_003020057.1 | 470501 | 471000 | |
| pile-up site | Candida_tropicalis | NW_003020057.1 | 506501 | 507000 | |
| pile-up site | Candida_tropicalis | NW_003020057.1 | 869501 | 870000 | |
| pile-up site | Candida_tropicalis | NW_003020058.1 | 539501 | 540000 | |
| pile-up site | Candida_tropicalis | NW_003020058.1 | 851001 | 851500 | |
| pile-up site | Candida_tropicalis | NW_003020058.1 | 963001 | 963500 | |
| pile-up site | Candida_tropicalis | NW_003020058.1 | 964501 | 965000 | |
| pile-up site | Candida_tropicalis | NW_003020059.1 | 69501 | 70000 | |
| pile-up site | Candida_tropicalis | NW_003020059.1 | 139501 | 140000 | |
| pile-up site | Candida_tropicalis | NW_003020059.1 | 863001 | 863500 | |
| pile-up site | Citrobacter_arsenatis | NZ_CP037863.1 | 14501 | 15000 | |
| pile-up site | Comamonas_terrigena | NZ_AP019749.1 | 2809001 | 2809500 | |
| pile-up site | Corynebacterium_halotolerans | NC_020302.1 | 2578001 | 2578500 | |
| pile-up site | Cryptococcus_neoformans | NC_026746.1 | 495501 | 496000 | |
| pile-up site | Cryptococcus_neoformans | NC_026749.1 | 1014001 | 1014500 | |
| pile-up site | Cryptococcus_neoformans | NC_026752.1 | 505001 | 505500 | |
| pile-up site | Cryptococcus_neoformans | NC_026758.1 | 526501 | 527000 | |
| pile-up site | Fodinisporobacter_ferrooxydans | NZ_CP089291.1 | 4259001 | 4259500 | |
| pile-up site | Geobacillus_genomosp._3 | NC_022080.4 | 1993001 | 1993500 | |
| pile-up site | Geobacillus_genomosp._3 | NC_022080.4 | 2256001 | 2256500 | |
| pile-up site | Geobacillus_kaustophilus | NC_006509.1 | 2001 | 2500 | |
| pile-up site | Geobacillus_kaustophilus | NC_006509.1 | 4501 | 5000 | |
| pile-up site | Geobacillus_kaustophilus | NC_006510.1 | 603001 | 603500 | |
| pile-up site | Geobacillus_kaustophilus | NC_006510.1 | 748501 | 749000 | |
| pile-up site | Geobacillus_kaustophilus | NC_006510.1 | 825001 | 825500 | |
| pile-up site | Geobacillus_kaustophilus | NC_006510.1 | 1489501 | 1490000 | |
| pile-up site | Geobacillus_kaustophilus | NC_006510.1 | 2357501 | 2358000 | |
| pile-up site | Geobacillus_kaustophilus | NC_006510.1 | 2462501 | 2463000 | |
| pile-up site | Geobacillus_kaustophilus | NC_006510.1 | 2578501 | 2579000 | |
| pile-up site | Geobacillus_kaustophilus | NC_006510.1 | 3217001 | 3217500 | |
| pile-up site | Geobacillus_kaustophilus | NC_006510.1 | 3454501 | 3455000 | |
| pile-up site | Geobacillus_kaustophilus | NC_006510.1 | 3485501 | 3486000 | |
| pile-up site | Geobacillus_kaustophilus | NC_006510.1 | 3493501 | 3494000 | |
| pile-up site | Geobacillus_proteiniphilus | NZ_MQMG01000001.1 | 89001 | 89500 | |

| **excluded site** | **genome label** | **accession** | **start** | **end** | **extent** |
| --- | --- | --- | --- | --- | --- |
| pile-up site | Geobacillus_proteiniphilus | NZ_MQMG01000015.1 | 28001 | 28500 | |
| pile-up site | Geobacillus_proteiniphilus | NZ_MQMG01000028.1 | 28001 | 28500 | |
| pile-up site | Geobacillus_proteiniphilus | NZ_MQMG01000032.1 | 1 | 500 | |
| pile-up site | Geobacillus_proteiniphilus | NZ_MQMG01000049.1 | 25001 | 25500 | |
| pile-up site | Geobacillus_proteiniphilus | NZ_MQMG01000067.1 | 1501 | 2000 | |
| pile-up site | Geobacillus_subterraneus | NZ_CP014342.1 | 296001 | 296500 | |
| pile-up site | Geobacillus_subterraneus | NZ_CP014342.1 | 1105501 | 1106000 | |
| pile-up site | Geobacillus_subterraneus | NZ_CP014342.1 | 2564501 | 2565000 | |
| pile-up site | Geobacillus_subterraneus | NZ_CP014342.1 | 2632501 | 2633000 | |
| pile-up site | Geobacillus_subterraneus | NZ_CP014342.1 | 2662501 | 2663000 | |
| pile-up site | Geobacillus_subterraneus | NZ_CP014342.1 | 3130001 | 3130500 | |
| pile-up site | Geobacillus_subterraneus | NZ_CP014342.1 | 3301001 | 3301500 | |
| pile-up site | Geobacillus_subterraneus | NZ_CP014342.1 | 3450001 | 3450500 | |
| pile-up site | Geobacillus_thermocatenulatus | NZ_NEWK01000001.1 | 233501 | 234000 | |
| pile-up site | Geobacillus_thermocatenulatus | NZ_NEWK01000001.1 | 241501 | 242000 | |
| pile-up site | Geobacillus_thermocatenulatus | NZ_NEWK01000001.1 | 950501 | 951000 | |
| pile-up site | Geobacillus_thermocatenulatus | NZ_NEWK01000001.1 | 989501 | 990000 | |
| pile-up site | Geobacillus_thermocatenulatus | NZ_NEWK01000002.1 | 77501 | 78000 | |
| pile-up site | Geobacillus_thermocatenulatus | NZ_NEWK01000002.1 | 179501 | 180000 | |
| pile-up site | Geobacillus_thermocatenulatus | NZ_NEWK01000002.1 | 1605001 | 1605500 | |
| pile-up site | Geobacillus_thermodenitrificans | NZ_CP017694.1 | 2051501 | 2052000 | |
| pile-up site | Geobacillus_thermoleovorans | NZ_CP014335.1 | 1578501 | 1579000 | |
| pile-up site | Geobacillus_thermoleovorans | NZ_CP014335.1 | 2343501 | 2344000 | |
| pile-up site | Geobacillus_thermoleovorans | NZ_CP014335.1 | 2344501 | 2345000 | |
| pile-up site | Geobacillus_thermoleovorans | NZ_CP014335.1 | 2469001 | 2469500 | |
| pile-up site | Geobacillus_thermoleovorans | NZ_CP014335.1 | 2473501 | 2474000 | |
| pile-up site | Geobacillus_thermoleovorans | NZ_CP014335.1 | 2532001 | 2532500 | |
| pile-up site | Geobacillus_thermoleovorans | NZ_CP014335.1 | 2708501 | 2709000 | |
| pile-up site | Geobacillus_thermoleovorans | NZ_CP014335.1 | 2753001 | 2753500 | |
| pile-up site | Geobacillus_thermoleovorans | NZ_CP014336.1 | 7001 | 7500 | |
| pile-up site | Geobacillus_thermoleovorans | NZ_CP014336.1 | 10501 | 11000 | |
| pile-up site | Geobacillus_thermoleovorans | NZ_CP014336.1 | 11001 | 11500 | |
| pile-up site | Geobacillus_thermoleovorans | NZ_CP014336.1 | 12501 | 13000 | |
| pile-up site | Geobacillus_thermoleovorans | NZ_CP014336.1 | 39501 | 40000 | |
| pile-up site | Geobacillus_thermoleovorans | NZ_CP014336.1 | 43001 | 43500 | |
| pile-up site | Geobacillus_thermoleovorans | NZ_CP014336.1 | 45001 | 45500 | |
| pile-up site | Geobacillus_zalihae | NZ_CP129217.1 | 364001 | 364500 | |
| pile-up site | Geobacillus_zalihae | NZ_CP129217.1 | 2124001 | 2124500 | |
| pile-up site | Geobacillus_zalihae | NZ_CP129217.1 | 2124501 | 2125000 | |
| pile-up site | Geobacillus_zalihae | NZ_CP129217.1 | 2189001 | 2189500 | |
| pile-up site | Geobacillus_zalihae | NZ_CP129217.1 | 2192001 | 2192500 | |
| pile-up site | Geobacillus_zalihae | NZ_CP129217.1 | 2963501 | 2964000 | |
| pile-up site | Geobacillus_zalihae | NZ_CP129217.1 | 3135501 | 3136000 | |
| pile-up site | Geobacillus_zalihae | NZ_CP129217.1 | 3136001 | 3136500 | |
| pile-up site | Geobacillus_zalihae | NZ_CP129217.1 | 3138501 | 3139000 | |
| pile-up site | Geobacillus_zalihae | NZ_CP129217.1 | 3139501 | 3140000 | |
| pile-up site | Geobacillus_zalihae | NZ_CP129217.1 | 3141501 | 3142000 | |
| pile-up site | Helicobacter_pylori | NZ_AP026446.1 | 132001 | 132500 | |
| pile-up site | Heyndrickxia_vini | NZ_CP065425.1 | 1791001 | 1791500 | |
| pile-up site | Hydrogenophaga_taeniospiralis | NZ_BCWR01000013.1 | 1 | 500 | |
| pile-up site | Ignavigranum_ruoffiae | NZ_CP096206.2 | 1449001 | 1449500 | |
| pile-up site | Kingella_denitrificans | NZ_CP065999.1 | 1479501 | 1480000 | |
| pile-up site | Kitasatospora_purpeofusca | NZ_CP108561.1 | 9545501 | 9546000 | |
| pile-up site | Kocuria_rosea | NZ_SMZT01000004.1 | 235001 | 235500 | |
| pile-up site | Kosakonia_oryzendophytica | NZ_CP115659.1 | 510001 | 510500 | |
| pile-up site | Kosakonia_oryzendophytica | NZ_CP115659.1 | 510501 | 511000 | |
| pile-up site | Kosakonia_sacchari | NZ_CP007215.2 | 4252501 | 4253000 | |
| pile-up site | Lautropia_mirabilis | NZ_LR134378.1 | 1085501 | 1086000 | |
| pile-up site | Leclercia_adecarboxylata | NZ_CP083630.1 | 1021001 | 1021500 | |
| pile-up site | Ligilactobacillus_ruminis | NC_015975.1 | 929001 | 929500 | |
| pile-up site | Microbacterium_proteolyticum | NZ_JACHXY010000001.1 | 1816501 | 1816927 | |
| pile-up site | Micrococcus_antarcticus | NZ_CP085253.1 | 1677001 | 1677500 | |
| pile-up site | Micrococcus_lylae | NZ_FUKP01000011.1 | 15001 | 15322 | |
| pile-up site | Miltoncostaea_oceani | NZ_CP064356.1 | 882501 | 883000 | |
| pile-up site | Nakaseomyces_glabratus | NC_088963.1 | 501 | 1000 | |
| pile-up site | Neurospora_crassa | NC_026501.1 | 798501 | 799000 | |
| pile-up site | Neurospora_crassa | NC_026501.1 | 1392001 | 1392500 | |
| pile-up site | Neurospora_crassa | NC_026501.1 | 1548501 | 1549000 | |
| pile-up site | Neurospora_crassa | NC_026501.1 | 1734501 | 1735000 | |
| pile-up site | Neurospora_crassa | NC_026501.1 | 2183501 | 2184000 | |

| **excluded site** | **genome label** | **accession** | **start** | **end** | **extent** |
| --- | --- | --- | --- | --- | --- |
| pile-up site | Neurospora_crassa | NC_026501.1 | 2198501 | 2199000 | |
| pile-up site | Neurospora_crassa | NC_026501.1 | 2488501 | 2489000 | |
| pile-up site | Neurospora_crassa | NC_026501.1 | 2888501 | 2889000 | |
| pile-up site | Neurospora_crassa | NC_026501.1 | 2956501 | 2957000 | |
| pile-up site | Neurospora_crassa | NC_026501.1 | 3070001 | 3070500 | |
| pile-up site | Neurospora_crassa | NC_026501.1 | 3135501 | 3136000 | |
| pile-up site | Neurospora_crassa | NC_026501.1 | 3348501 | 3349000 | |
| pile-up site | Neurospora_crassa | NC_026501.1 | 3492001 | 3492500 | |
| pile-up site | Neurospora_crassa | NC_026501.1 | 3531501 | 3532000 | |
| pile-up site | Neurospora_crassa | NC_026501.1 | 3565501 | 3566000 | |
| pile-up site | Neurospora_crassa | NC_026501.1 | 3673501 | 3674000 | |
| pile-up site | Neurospora_crassa | NC_026501.1 | 4104001 | 4104500 | |
| pile-up site | Neurospora_crassa | NC_026501.1 | 5100001 | 5100500 | |
| pile-up site | Neurospora_crassa | NC_026501.1 | 5157001 | 5157500 | |
| pile-up site | Neurospora_crassa | NC_026501.1 | 5240501 | 5241000 | |
| pile-up site | Neurospora_crassa | NC_026501.1 | 6094501 | 6095000 | |
| pile-up site | Neurospora_crassa | NC_026501.1 | 6167501 | 6168000 | |
| pile-up site | Neurospora_crassa | NC_026501.1 | 6796501 | 6797000 | |
| pile-up site | Neurospora_crassa | NC_026501.1 | 6880501 | 6881000 | |
| pile-up site | Neurospora_crassa | NC_026501.1 | 7539001 | 7539500 | |
| pile-up site | Neurospora_crassa | NC_026501.1 | 7926001 | 7926500 | |
| pile-up site | Neurospora_crassa | NC_026501.1 | 8009001 | 8009500 | |
| pile-up site | Neurospora_crassa | NC_026501.1 | 8491001 | 8491500 | |
| pile-up site | Neurospora_crassa | NC_026501.1 | 8976501 | 8977000 | |
| pile-up site | Neurospora_crassa | NC_026501.1 | 9018001 | 9018500 | |
| pile-up site | Neurospora_crassa | NC_026501.1 | 9199001 | 9199500 | |
| pile-up site | Neurospora_crassa | NC_026501.1 | 9378501 | 9379000 | |
| pile-up site | Neurospora_crassa | NC_026501.1 | 9543001 | 9543500 | |
| pile-up site | Neurospora_crassa | NC_026501.1 | 9730501 | 9731000 | |
| pile-up site | Neurospora_crassa | NC_026502.1 | 290501 | 291000 | |
| pile-up site | Neurospora_crassa | NC_026502.1 | 344001 | 344500 | |
| pile-up site | Neurospora_crassa | NC_026502.1 | 403501 | 404000 | |
| pile-up site | Neurospora_crassa | NC_026502.1 | 405001 | 405500 | |
| pile-up site | Neurospora_crassa | NC_026502.1 | 561501 | 562000 | |
| pile-up site | Neurospora_crassa | NC_026502.1 | 743001 | 743500 | |
| pile-up site | Neurospora_crassa | NC_026502.1 | 790501 | 791000 | |
| pile-up site | Neurospora_crassa | NC_026502.1 | 1000001 | 1000500 | |
| pile-up site | Neurospora_crassa | NC_026502.1 | 1435501 | 1436000 | |
| pile-up site | Neurospora_crassa | NC_026502.1 | 1577001 | 1577500 | |
| pile-up site | Neurospora_crassa | NC_026502.1 | 1631501 | 1632000 | |
| pile-up site | Neurospora_crassa | NC_026502.1 | 1754501 | 1755000 | |
| pile-up site | Neurospora_crassa | NC_026502.1 | 1827001 | 1827500 | |
| pile-up site | Neurospora_crassa | NC_026502.1 | 2185501 | 2186000 | |
| pile-up site | Neurospora_crassa | NC_026502.1 | 2424501 | 2425000 | |
| pile-up site | Neurospora_crassa | NC_026502.1 | 2431501 | 2432000 | |
| pile-up site | Neurospora_crassa | NC_026502.1 | 2576501 | 2577000 | |
| pile-up site | Neurospora_crassa | NC_026502.1 | 2835001 | 2835500 | |
| pile-up site | Neurospora_crassa | NC_026502.1 | 2853501 | 2854000 | |
| pile-up site | Neurospora_crassa | NC_026502.1 | 2879501 | 2880000 | |
| pile-up site | Neurospora_crassa | NC_026502.1 | 3222501 | 3223000 | |
| pile-up site | Neurospora_crassa | NC_026502.1 | 3438001 | 3438500 | |
| pile-up site | Neurospora_crassa | NC_026502.1 | 3545001 | 3545500 | |
| pile-up site | Neurospora_crassa | NC_026502.1 | 3568001 | 3568500 | |
| pile-up site | Neurospora_crassa | NC_026502.1 | 3778001 | 3778500 | |
| pile-up site | Neurospora_crassa | NC_026502.1 | 3892501 | 3893000 | |
| pile-up site | Neurospora_crassa | NC_026502.1 | 4172001 | 4172500 | |
| pile-up site | Neurospora_crassa | NC_026503.1 | 74501 | 75000 | |
| pile-up site | Neurospora_crassa | NC_026503.1 | 127001 | 127500 | |
| pile-up site | Neurospora_crassa | NC_026503.1 | 256001 | 256500 | |
| pile-up site | Neurospora_crassa | NC_026503.1 | 1038001 | 1038500 | |
| pile-up site | Neurospora_crassa | NC_026503.1 | 1509501 | 1510000 | |
| pile-up site | Neurospora_crassa | NC_026503.1 | 2073001 | 2073500 | |
| pile-up site | Neurospora_crassa | NC_026503.1 | 2391501 | 2392000 | |
| pile-up site | Neurospora_crassa | NC_026503.1 | 2476001 | 2476500 | |
| pile-up site | Neurospora_crassa | NC_026503.1 | 3071001 | 3071500 | |
| pile-up site | Neurospora_crassa | NC_026503.1 | 3324001 | 3324500 | |
| pile-up site | Neurospora_crassa | NC_026503.1 | 3334001 | 3334500 | |
| pile-up site | Neurospora_crassa | NC_026503.1 | 4106001 | 4106500 | |
| pile-up site | Neurospora_crassa | NC_026503.1 | 4468001 | 4468500 | |
| pile-up site | Neurospora_crassa | NC_026503.1 | 4515001 | 4515500 | |
| pile-up site | Neurospora_crassa | NC_026503.1 | 4558501 | 4559000 | |

| **excluded site** | **genome label** | **accession** | **start** | **end** | **extent** |
| --- | --- | --- | --- | --- | --- |
| pile-up site | Neurospora_crassa | NC_026504.1 | 114001 | 114500 | |
| pile-up site | Neurospora_crassa | NC_026504.1 | 633001 | 633500 | |
| pile-up site | Neurospora_crassa | NC_026504.1 | 1485501 | 1486000 | |
| pile-up site | Neurospora_crassa | NC_026504.1 | 1652001 | 1652500 | |
| pile-up site | Neurospora_crassa | NC_026504.1 | 2217501 | 2218000 | |
| pile-up site | Neurospora_crassa | NC_026504.1 | 2232001 | 2232500 | |
| pile-up site | Neurospora_crassa | NC_026504.1 | 2704001 | 2704500 | |
| pile-up site | Neurospora_crassa | NC_026504.1 | 3329501 | 3330000 | |
| pile-up site | Neurospora_crassa | NC_026504.1 | 3511001 | 3511500 | |
| pile-up site | Neurospora_crassa | NC_026504.1 | 3906501 | 3907000 | |
| pile-up site | Neurospora_crassa | NC_026504.1 | 3915001 | 3915500 | |
| pile-up site | Neurospora_crassa | NC_026504.1 | 4333001 | 4333500 | |
| pile-up site | Neurospora_crassa | NC_026504.1 | 4850501 | 4851000 | |
| pile-up site | Neurospora_crassa | NC_026504.1 | 4877001 | 4877500 | |
| pile-up site | Neurospora_crassa | NC_026504.1 | 4898501 | 4899000 | |
| pile-up site | Neurospora_crassa | NC_026504.1 | 4902501 | 4903000 | |
| pile-up site | Neurospora_crassa | NC_026504.1 | 5171001 | 5171500 | |
| pile-up site | Neurospora_crassa | NC_026504.1 | 5457001 | 5457500 | |
| pile-up site | Neurospora_crassa | NC_026504.1 | 5486501 | 5487000 | |
| pile-up site | Neurospora_crassa | NC_026504.1 | 5569001 | 5569500 | |
| pile-up site | Neurospora_crassa | NC_026504.1 | 5569501 | 5570000 | |
| pile-up site | Neurospora_crassa | NC_026504.1 | 5814501 | 5815000 | |
| pile-up site | Neurospora_crassa | NC_026505.1 | 163501 | 164000 | |
| pile-up site | Neurospora_crassa | NC_026505.1 | 283001 | 283500 | |
| pile-up site | Neurospora_crassa | NC_026505.1 | 311501 | 312000 | |
| pile-up site | Neurospora_crassa | NC_026505.1 | 327001 | 327500 | |
| pile-up site | Neurospora_crassa | NC_026505.1 | 572001 | 572500 | |
| pile-up site | Neurospora_crassa | NC_026505.1 | 730501 | 731000 | |
| pile-up site | Neurospora_crassa | NC_026505.1 | 979001 | 979500 | |
| pile-up site | Neurospora_crassa | NC_026505.1 | 1624001 | 1624500 | |
| pile-up site | Neurospora_crassa | NC_026505.1 | 1736501 | 1737000 | |
| pile-up site | Neurospora_crassa | NC_026505.1 | 1801501 | 1802000 | |
| pile-up site | Neurospora_crassa | NC_026505.1 | 2471001 | 2471500 | |
| pile-up site | Neurospora_crassa | NC_026505.1 | 2960001 | 2960500 | |
| pile-up site | Neurospora_crassa | NC_026505.1 | 3751001 | 3751500 | |
| pile-up site | Neurospora_crassa | NC_026505.1 | 3861001 | 3861500 | |
| pile-up site | Neurospora_crassa | NC_026505.1 | 4337501 | 4338000 | |
| pile-up site | Neurospora_crassa | NC_026505.1 | 5631001 | 5631500 | |
| pile-up site | Neurospora_crassa | NC_026505.1 | 6217001 | 6217500 | |
| pile-up site | Neurospora_crassa | NC_026506.1 | 175001 | 175500 | |
| pile-up site | Neurospora_crassa | NC_026506.1 | 479501 | 480000 | |
| pile-up site | Neurospora_crassa | NC_026506.1 | 747001 | 747500 | |
| pile-up site | Neurospora_crassa | NC_026506.1 | 895001 | 895500 | |
| pile-up site | Neurospora_crassa | NC_026506.1 | 1439001 | 1439500 | |
| pile-up site | Neurospora_crassa | NC_026506.1 | 1928501 | 1929000 | |
| pile-up site | Neurospora_crassa | NC_026506.1 | 2398001 | 2398500 | |
| pile-up site | Neurospora_crassa | NC_026506.1 | 3272001 | 3272500 | |
| pile-up site | Neurospora_crassa | NC_026506.1 | 3600001 | 3600500 | |
| pile-up site | Neurospora_crassa | NC_026506.1 | 3757501 | 3758000 | |
| pile-up site | Neurospora_crassa | NC_026506.1 | 3943501 | 3944000 | |
| pile-up site | Neurospora_crassa | NC_026506.1 | 4094001 | 4094500 | |
| pile-up site | Neurospora_crassa | NC_026506.1 | 4130001 | 4130500 | |
| pile-up site | Neurospora_crassa | NC_026506.1 | 4218001 | 4218384 | |
| pile-up site | Neurospora_crassa | NC_026507.1 | 301501 | 302000 | |
| pile-up site | Neurospora_crassa | NC_026507.1 | 326501 | 327000 | |
| pile-up site | Neurospora_crassa | NC_026507.1 | 1268001 | 1268500 | |
| pile-up site | Neurospora_crassa | NC_026507.1 | 1692001 | 1692500 | |
| pile-up site | Neurospora_crassa | NC_026507.1 | 1800501 | 1801000 | |
| pile-up site | Neurospora_crassa | NC_026507.1 | 2026001 | 2026500 | |
| pile-up site | Neurospora_crassa | NC_026507.1 | 2058001 | 2058500 | |
| pile-up site | Neurospora_crassa | NC_026507.1 | 2112501 | 2113000 | |
| pile-up site | Neurospora_crassa | NC_026507.1 | 2212501 | 2213000 | |
| pile-up site | Neurospora_crassa | NC_026507.1 | 2520501 | 2521000 | |
| pile-up site | Neurospora_crassa | NC_026507.1 | 2845001 | 2845500 | |
| pile-up site | Neurospora_crassa | NC_026507.1 | 2877501 | 2878000 | |
| pile-up site | Neurospora_crassa | NC_026507.1 | 2927501 | 2928000 | |
| pile-up site | Neurospora_crassa | NC_026507.1 | 3097501 | 3098000 | |
| pile-up site | Neurospora_crassa | NC_026507.1 | 3125501 | 3126000 | |
| pile-up site | Neurospora_crassa | NC_026507.1 | 3677001 | 3677500 | |
| pile-up site | Neurospora_crassa | NC_026507.1 | 3832501 | 3833000 | |
| pile-up site | Neurospora_crassa | NC_026507.1 | 3897501 | 3898000 | |

| excluded site | genome label | accession | start | end | extent |
|---|---|---|---|---|---|
| pile-up site | Neurospora_crassa | NC_026507.1 | 4047001 | 4047500 | |
| pile-up site | Neurospora_crassa | NC_026614.1 | 38501 | 39000 | |
| pile-up site | Neurospora_crassa | NW_011929459.1 | 47001 | 47500 | |
| pile-up site | Neurospora_crassa | NW_011929460.1 | 48501 | 49000 | |
| pile-up site | Nocardioides_aquaticus | NZ_CP075371.1 | 2697001 | 2697500 | |
| pile-up site | Paenalicyclobacillus_mengziensis | NZ_CP071182.1 | 183001 | 183500 | |
| pile-up site | Paracoccus_sanguinis | NZ_CP051542.1 | 924001 | 924500 | |
| pile-up site | Parageobacillus_toebii | NZ_CP070511.1 | 3271501 | 3272000 | |
| pile-up site | Pasteuria_ramosa | NZ_CP143099.1 | 444501 | 445000 | |
| pile-up site | Penicillium_digitatum | NC_089384.1 | 265501 | 266000 | |
| pile-up site | Penicillium_digitatum | NC_089384.1 | 552001 | 552500 | |
| pile-up site | Penicillium_digitatum | NC_089384.1 | 2840001 | 2840500 | |
| pile-up site | Penicillium_digitatum | NC_089384.1 | 4241001 | 4241500 | |
| pile-up site | Penicillium_digitatum | NC_089384.1 | 5446501 | 5447000 | |
| pile-up site | Penicillium_digitatum | NC_089384.1 | 6452001 | 6452500 | |
| pile-up site | Penicillium_digitatum | NC_089384.1 | 7310501 | 7311000 | |
| pile-up site | Penicillium_digitatum | NC_089385.1 | 1031001 | 1031500 | |
| pile-up site | Penicillium_digitatum | NC_089386.1 | 53001 | 53500 | |
| pile-up site | Penicillium_digitatum | NC_089386.1 | 1692501 | 1693000 | |
| pile-up site | Penicillium_digitatum | NC_089386.1 | 3687001 | 3687500 | |
| pile-up site | Penicillium_digitatum | NC_089387.1 | 1682501 | 1683000 | |
| pile-up site | Penicillium_digitatum | NC_089387.1 | 3275001 | 3275500 | |
| pile-up site | Penicillium_digitatum | NC_089388.1 | 273001 | 273500 | |
| pile-up site | Penicillium_digitatum | NC_089388.1 | 2684001 | 2684500 | |
| pile-up site | Penicillium_digitatum | NC_089388.1 | 3038001 | 3038500 | |
| pile-up site | Penicillium_digitatum | NC_089389.1 | 183001 | 183500 | |
| pile-up site | Penicillium_digitatum | NC_089389.1 | 786001 | 786500 | |
| pile-up site | Pneumocystis_jirovecii | NW_017264778.1 | 187501 | 188000 | |
| pile-up site | Pneumocystis_jirovecii | NW_017264785.1 | 79501 | 80000 | |
| pile-up site | Pneumocystis_jirovecii | NW_017264791.1 | 60001 | 60500 | |
| pile-up site | Polymorphospora_rubra | NZ_AP023359.1 | 202501 | 203000 | |
| pile-up site | Polymorphospora_rubra | NZ_AP023359.1 | 2485501 | 2486000 | |
| pile-up site | Pseudideonella_sakaiensis | NZ_CP166677.1 | 377501 | 378000 | |
| pile-up site | Pseudomonas_orientalis | NZ_CP027723.1 | 4629501 | 4630000 | |
| pile-up site | Pseudomonas_yangonensis | NZ_BLJU01000187.1 | 1 | 283 | |
| pile-up site | Pseudonocardia_broussonetiae | NZ_CP053564.1 | 5751501 | 5752000 | |
| pile-up site | Pseudonocardia_broussonetiae | NZ_CP053564.1 | 6515001 | 6515500 | |
| pile-up site | Pseudoxanthomonas_japonensis | NZ_CP171632.1 | 1272001 | 1272500 | |
| pile-up site | Psychrobacillus_glaciei | NZ_CP031223.1 | 863001 | 863500 | |
| pile-up site | Ralstonia_pickettii | NZ_RASP01000017.1 | 84001 | 84500 | |
| pile-up site | Spiroplasma_cantharicola | NZ_CP012622.1 | 475501 | 476000 | |
| pile-up site | Spiroplasma_cantharicola | NZ_CP012622.1 | 596001 | 596500 | |
| pile-up site | Spiroplasma_gladiatoris | NZ_CP038013.1 | 826501 | 827000 | |
| pile-up site | Virus_TequintavirusKPP2018 | NC_110934.1 | 50501 | 51000 | |
| repeat in the human herpesvirus 6A genome entry | Virus_RoseolovirusHumanbeta6a | NC_001664.4 | 131400 | 132350 | |
| *Geobacillus/Parageobacillus* relative of the mock-cfDNA strain | Geobacillus_genomosp._3 | GCF_000445995.2 | | | entire genome (2 sequences, 3,486,308 bases) |
| *Geobacillus/Parageobacillus* relative of the mock-cfDNA strain | Geobacillus_icigianus | GCF_000750005.2 | | | entire genome (13 sequences, 3,649,981 bases) |
| *Geobacillus/Parageobacillus* relative of the mock-cfDNA strain | Geobacillus_kaustophilus | GCF_000009785.1 | | | entire genome (2 sequences, 3,592,666 bases) |
| *Geobacillus/Parageobacillus* relative of the mock-cfDNA strain | Geobacillus_lituanicus | GCF_060514525.1 | | | entire genome (4 sequences, 3,669,860 bases) |
| *Geobacillus/Parageobacillus* relative of the mock-cfDNA strain | Geobacillus_proteiniphilus | GCF_001908025.1 | | | entire genome (186 sequences, 3,574,950 bases) |
| *Geobacillus/Parageobacillus* relative of the mock-cfDNA strain | Geobacillus_subterraneus | GCF_001618685.1 | | | entire genome (1 sequence, 3,474,426 bases) |
| *Geobacillus/Parageobacillus* relative of the mock-cfDNA strain | Geobacillus_thermocatenulatus | GCF_002217655.1 | | | entire genome (2 sequences, 3,563,800 bases) |
| *Geobacillus/Parageobacillus* relative of the mock-cfDNA strain | Geobacillus_thermodenitrificans | GCF_002072065.1 | | | entire genome (1 sequence, 3,505,276 bases) |

| excluded site | genome label | accession | start | end | extent |
| --- | --- | --- | --- | --- | --- |
| *Geobacillus/Parageobacillus* relative of the mock-cfDNA strain | Geobacillus_thermoleovorans | GCF_001610955.1 | | | entire genome (2 sequences, 3,499,317 bases) |
| *Geobacillus/Parageobacillus* relative of the mock-cfDNA strain | Geobacillus_zalihae | GCF_030414215.1 | | | entire genome (2 sequences, 3,567,837 bases) |
| *Geobacillus/Parageobacillus* relative of the mock-cfDNA strain | Parageobacillus_caldoxylosilyticus | GCF_019272935.1 | | | entire genome (2 sequences, 3,963,526 bases) |
| *Geobacillus/Parageobacillus* relative of the mock-cfDNA strain | Parageobacillus_thermoglucosidasius | GCF_001700985.1 | | | entire genome (3 sequences, 4,004,923 bases) |
| *Geobacillus/Parageobacillus* relative of the mock-cfDNA strain | Parageobacillus_toebii | GCF_016939435.1 | | | entire genome (3 sequences, 3,456,418 bases) |
